# Multi-center, observational study of pharmacist-to-patient ratio and mortality in the ICU: a supervised machine learning approach

**DOI:** 10.64898/2026.12.22.26371248

**Authors:** Susan E. Smith, Kelli Henry, Mojdeh S. Heavner, Zhetao Chen, Xianyan Chen, Brian Murray, Adeleine Tilley, Andrea Sikora

## Abstract

**Background:** Inappropriate medication use, treatment delays, polypharmacy, and medication errors contribute significantly to morbidity and mortality among critically ill adults. Critical care pharmacists play a vital role in mitigating these risks through comprehensive medication management (CMM), which has consistently been associated with improved medication-related outcomes. Implementing workload optimization strategies to enhance CMM delivery may offer an important opportunity to reduce mortality among ICU patients.

**Methods:** This study is a pre-planned supervised machine learning analysis of a prospective, observational, 64-center trial of 28,795 adults admitted to an ICU without restrictions to care for at least 24 hours. The primary exposure was the patient-level, pharmacist-to-patient ratio averaged over the course of the ICU stay, and the primary outcome was hospital mortality. A pre-planned analytic approach using supervised machine learning to account for relevant covariates including severity of illness, medication regimen complexity, and workload data was conducted.

**Findings:** Supervised machine learning analysis using Random Forest (RF) generated an area under the receiver operating characteristic (AUROC) of 0.800 and identified pharmacist workload factors as top predictors of mortality. AUROC for RF was slightly improved compared to logistic regression (AUROC 0.796) and logistic regression with spline (AUROC 0.799). Partial dependence plots revealed the lowest patient mortality for a ratio between 1:12 and 1:15, with higher mortality observed at lower ratios and a near-linear increase in mortality for ratios exceeding 1:15.

**Interpretation:** Random Forest achieved a comparable AUROC to logistic regression for predicting ICU mortality, and identified severity of illness and pharmacist workload factors as top predictors of mortality.

## Background

Medication-related morbidity arising from inappropriate medication use, polypharmacy, medication errors, adverse drug events (ADEs), and delays in treatment optimization represents a major yet modifiable contributor to mortality among critically ill patients.^1^ Medication errors occur at an average rate of 1.7 per patient-day in the ICU, the highest among hospitalized populations, while the Institute of Medicine has estimated that preventable medication-related deaths contribute to healthcare costs of up to $50 billion.^2-12^

Comprehensive medication management (CMM) delivered by critical care pharmacists as part of the interprofessional team is a well-established strategy to improve survival among critically ill patients by individualizing medication therapy, preventing medication errors and adverse drug events (ADEs), and accelerating treatment optimization.^13-16^ Interprofessional societies representing the care of critically ill and hospitalized patients have endorsed pharmacists as essential members of the healthcare team and emphasized the need to evaluate staffing strategies that optimize CMM and improve patient outcomes.^13,15,17-19^

High workloads resulting from suboptimal nurse and physician staffing approaches are increasingly recognized as modifiable contributors to medication-related morbidity and mortality.^20-27^ Given that CMM is a cognitive service occurring in the context of interprofessional team-based care, critical care pharmacist staffing approaches that impede participation have the potential to adversely affect CMM quality.^28,29^ However, a critical evidence gap remains regarding the impact of pharmacist staffing approaches on patient-centered outcomes, as these strategies have not been rigorously evaluated.

Previous evaluations of critical care pharmacist staffing practices have identified lower pharmacist-to-patient ratios and consistent participation in interprofessional rounds as measurable, modifiable factors associated with improved patient outcomes. However, these studies did not adequately account for other important determinants of outcomes, including patient severity of illness and interprofessional team composition.^14,28-31^

With most medication errors and ADEs being preventable^32-34^ and pharmacist staffing being modifiable by administrators, establishing the pharmacist-to-patient staffing ratio that optimizes patient outcomes poses a unique intervention to improve survival of ICU patients. Our objective was to identify critical care pharmacist staffing approaches, particularly pharmacist-to-patient ratios and participation in interprofessional rounds, associated with improved ICU patient survival through a rigorous, multicenter evaluation using established machine learning methods. We hypothesized that lower pharmacist-to-patient ratios would be associated with improved survival.

## Methods

### Study Design and Oversight

The Optimizing Pharmacist Team-Integration for ICU Patient Management (OPTIM) study was a multicenter, observational cohort study conducted in adult intensive care units (ICUs) across the United States. The study protocol has been previously published and is publicly available online.^35,36^ The study design and reporting used the Strengthening the Reporting of Observational Studies in Epidemiology (STROBE) guidelines for cross-sectional studies and Minimum information about clinical artificial intelligence modeling (MI-CLAIM) guidelines: both are summarized in the **Supplementary Appendix**.^37,38^

The study protocol was reviewed and approved by the University of Georgia Institutional Review Board (PROJECT00007120; April 11, 2023). A waiver of informed consent was granted for patient enrollment, and a partial waiver was granted for pharmacist enrollment. All study procedures were conducted in accordance with the ethical principles of the Declaration of Helsinki (1975).^39^

### Study Population

Pharmacists were eligible if they provided direct clinical care to adult ICU patients during weekday day shifts at participating institutions and were not actively enrolled in a training program. All adult ICU patients with an ICU length of stay ≥24 hours were eligible, excluding those transitioned to comfort measures within the first 24 hours of admission.

### Data Collection and Study Variables

Data collection occurred in three phases. These methods have been previously described in detail.^35,36^ The study was conducted in three phases. Phase 1 consisted of a survey to characterize participating institutions and pharmacists. Phase 2 involved prospective enrollment of ICU patients over 100 days, with daily collection of patient-level pharmacist staffing and ICU team data. Phase 3 involved retrospective collection of patient-level data, including Sequential Organ Failure Assessment (SOFA) score^40^ and the medication regimen complexity-intensive care unit (MRC-ICU) score^28^ from the first 24 hours of ICU admission, along with clinical outcome data.

### Outcomes and Covariates

The primary outcome was in-hospital mortality, and the primary variable of interest was the average patient-specific pharmacist-to-patient ratio over the ICU stay. Secondary variables of interest included the absence of CMM for at least one day during the ICU stay, pharmacist coverage during the first 24 hours of ICU admission, and the percentage of ICU days without pharmacy representation on interprofessional rounds. Additional covariates included SOFA score, MRC-ICU score, age, sex, percentage of ICU days without a pharmacist or pharmacist trainee, percentage of ICU days with only an attending physician, ICU type, nurse-to-patient ratio, day of the week of ICU admission, hospital type, and Centers for Medicare & Medicaid Services (CMS) star rating.

### Statistical Analysis

Random forest (RF) was used as the primary analysis. It is a machine learning method that averages predictions from many decision trees, each grown on a bootstrap sample of patients using a random subset of predictors at each split.^41^ Results were interpreted using variable importance (mean decrease in Gini impurity) and partial dependence plots, which show the average predicted probability of death across the range of a given predictor.

All preprocessing and modeling were implemented in a single, reproducible pipeline: categorical variables were one-hot encoded, and all transformations were learned on the training folds only and applied to validation and test folds to prevent leakage. The RF used 1,000 trees with the Gini splitting rule. mtry and minimum node size were tuned by grid search with 5-fold cross-validation maximizing area under the receiver operator characteristic (AUROC). Selected values: mtry=3 and minimum node size=20 for the main cohort. AUROC curves were reported along with bootstrapping for 95% confidence intervals. 2,000 bootstrap resamples of the held-out test set were stratified by outcome; AUROC was recalculated in each resample from the fixed model predictions. To estimate the 95% confidence intervals for the partial dependence plots, 200 patient-level bootstrap resamples of the training set were used; in each resample the RF was refit with the selected hyperparameters and partial dependence was recalculated.

To add clinical context, operating points were selected by Youden’s J. Partial dependence plots characterized marginal associations for the top features, including the pharmacist-to-patient ratio, were used for model explainability. As sensitivity analyses, we repeated training in the complete-case cohort and confirmed stability of rankings. All machine-learning analyses were implemented in R 4.4.1 using randomForest (random forest). R package pROC was used for ROC curve analysis. Power calculations have been previously published.^35,36^ Several sensitivity analyses were conducted, including a non-imputed cohort, medical ICU cohort, first day analysis, and an academic medical center cohort, and are reported in the **Supplemental Materials**.

## Results

Data were collected for 33,464 patients by 213 participating ICU pharmacists across 64 institutions, with 28,795 patients included in the final analytic cohort (Figure 1). The mean age was 61.2 ± 17.0 years, 42.2% (n = 12,155) were female, and the observed mortality rate was 14.7% (Table 1). Previously published pharmacist and institutional characteristics are summarized in the Supplementary Appendix, and provided in full in the original OPTIM publication.^36^

**Table 1.**
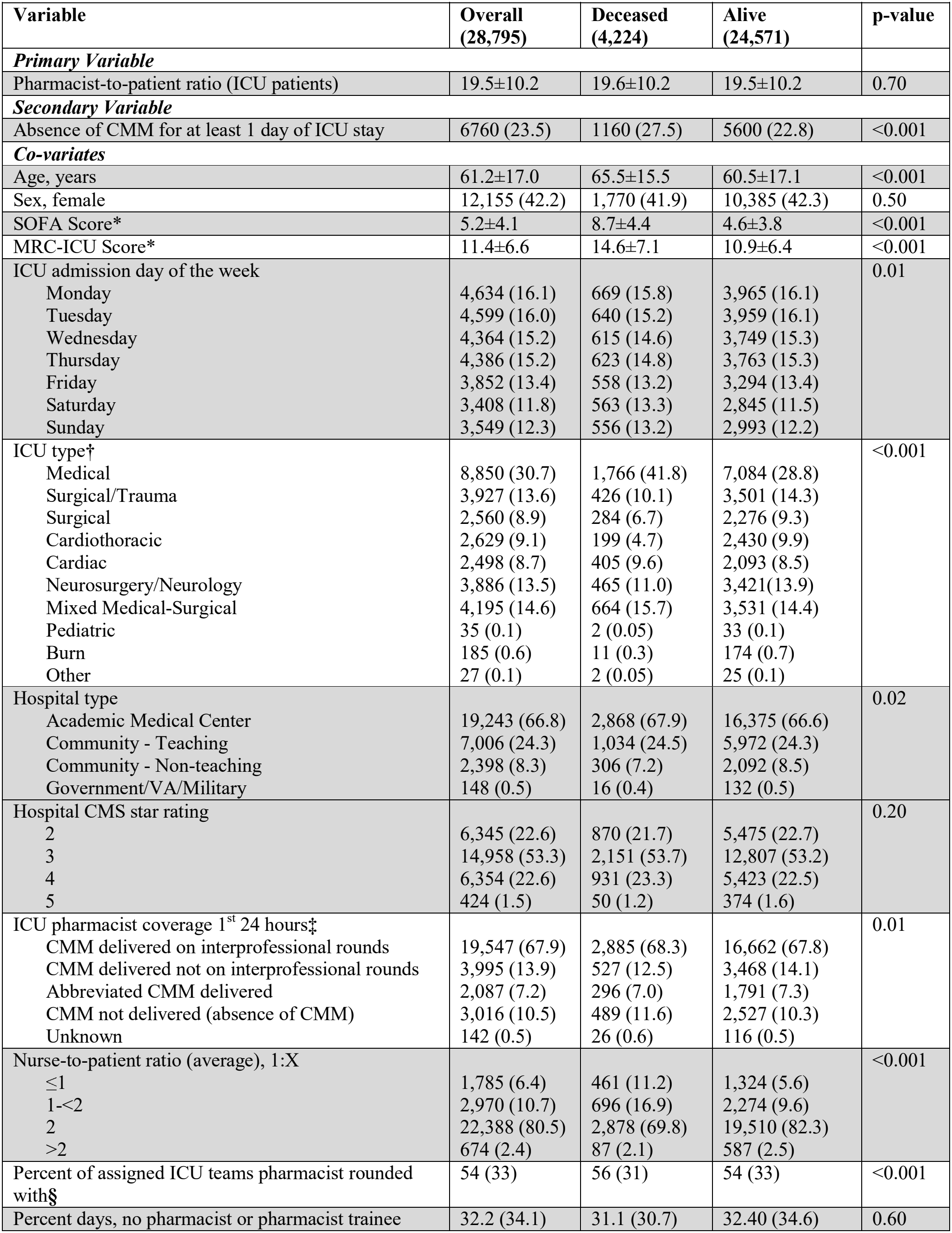
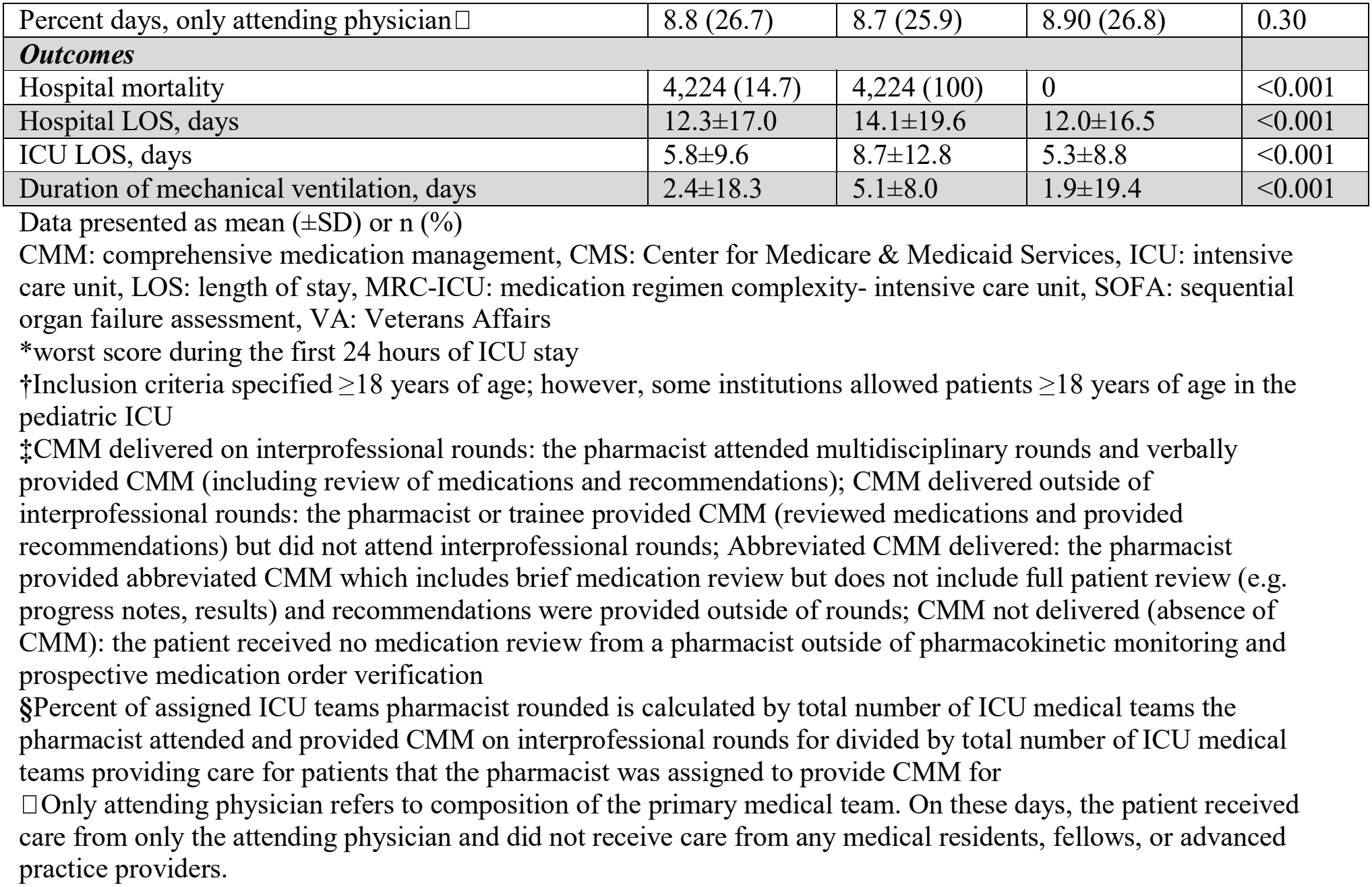
Patient demographics, intensity of pharmacist coverage and outcomes.

| **Variable** | **Overall<br>(28,795)** | **Deceased<br>(4,224)** | **Alive<br>(24,571)** | **p-value** |
|---|---|---|---|---|
| ***Primary Variable*** |  |  |  |  |
| Pharmacist-to-patient ratio (ICU patients) | 19.5±10.2 | 19.6±10.2 | 19.5±10.2 | 0.70 |
| ***Secondary Variable*** |  |  |  |  |
| Absence of CMM for at least 1 day of ICU stay | 6760 (23.5) | 1160 (27.5) | 5600 (22.8) | <0.001 |
| ***Co-variates*** |  |  |  |  |
| Age, years | 61.2±17.0 | 65.5±15.5 | 60.5±17.1 | <0.001 |
| Sex, female | 12,155 (42.2) | 1,770 (41.9) | 10,385 (42.3) | 0.50 |
| SOFA Score* | 5.2±4.1 | 8.7±4.4 | 4.6±3.8 | <0.001 |
| MRC-ICU Score* | 11.4±6.6 | 14.6±7.1 | 10.9±6.4 | <0.001 |
| ICU admission day of the week |  |  |  | 0.01 |
| Monday | 4,634 (16.1) | 669 (15.8) | 3,965 (16.1) |  |
| Tuesday | 4,599 (16.0) | 640 (15.2) | 3,959 (16.1) |  |
| Wednesday | 4,364 (15.2) | 615 (14.6) | 3,749 (15.3) |  |
| Thursday | 4,386 (15.2) | 623 (14.8) | 3,763 (15.3) |  |
| Friday | 3,852 (13.4) | 558 (13.2) | 3,294 (13.4) |  |
| Saturday | 3,408 (11.8) | 563 (13.3) | 2,845 (11.5) |  |
| Sunday | 3,549 (12.3) | 556 (13.2) | 2,993 (12.2) |  |
| ICU type**†** |  |  |  | <0.001 |
| Medical | 8,850 (30.7) | 1,766 (41.8) | 7,084 (28.8) |  |
| Surgical/Trauma | 3,927 (13.6) | 426 (10.1) | 3,501 (14.3) |  |
| Surgical | 2,560 (8.9) | 284 (6.7) | 2,276 (9.3) |  |
| Cardiothoracic | 2,629 (9.1) | 199 (4.7) | 2,430 (9.9) |  |
| Cardiac | 2,498 (8.7) | 405 (9.6) | 2,093 (8.5) |  |
| Neurosurgery/Neurology | 3,886 (13.5) | 465 (11.0) | 3,421(13.9) |  |
| Mixed Medical-Surgical | 4,195 (14.6) | 664 (15.7) | 3,531 (14.4) |  |
| Pediatric | 35 (0.1) | 2 (0.05) | 33 (0.1) |  |
| Burn | 185 (0.6) | 11 (0.3) | 174 (0.7) |  |
| Other | 27 (0.1) | 2 (0.05) | 25 (0.1) |  |
| Hospital type |  |  |  | 0.02 |
| Academic Medical Center | 19,243 (66.8) | 2,868 (67.9) | 16,375 (66.6) |  |
| Community - Teaching | 7,006 (24.3) | 1,034 (24.5) | 5,972 (24.3) |  |
| Community - Non-teaching | 2,398 (8.3) | 306 (7.2) | 2,092 (8.5) |  |
| Government/VA/Military | 148 (0.5) | 16 (0.4) | 132 (0.5) |  |
| Hospital CMS star rating |  |  |  | 0.20 |
| 2 | 6,345 (22.6) | 870 (21.7) | 5,475 (22.7) |  |
| 3 | 14,958 (53.3) | 2,151 (53.7) | 12,807 (53.2) |  |
| 4 | 6,354 (22.6) | 931 (23.3) | 5,423 (22.5) |  |
| 5 | 424 (1.5) | 50 (1.2) | 374 (1.6) |  |
| ICU pharmacist coverage 1<sup>st</sup> 24 hours**‡** |  |  |  | 0.01 |
| CMM delivered on interprofessional rounds | 19,547 (67.9) | 2,885 (68.3) | 16,662 (67.8) |  |
| CMM delivered not on interprofessional rounds | 3,995 (13.9) | 527 (12.5) | 3,468 (14.1) |  |
| Abbreviated CMM delivered | 2,087 (7.2) | 296 (7.0) | 1,791 (7.3) |  |
| CMM not delivered (absence of CMM) | 3,016 (10.5) | 489 (11.6) | 2,527 (10.3) |  |
| Unknown | 142 (0.5) | 26 (0.6) | 116 (0.5) |  |
| Nurse-to-patient ratio (average), 1:X |  |  |  | <0.001 |
| ≤1 | 1,785 (6.4) | 461 (11.2) | 1,324 (5.6) |  |
| 1-<2 | 2,970 (10.7) | 696 (16.9) | 2,274 (9.6) |  |
| 2 | 22,388 (80.5) | 2,878 (69.8) | 19,510 (82.3) |  |
| >2 | 674 (2.4) | 87 (2.1) | 587 (2.5) |  |
| Percent of assigned ICU teams pharmacist rounded with**§** | 54 (33) | 56 (31) | 54 (33) | <0.001 |
| Percent days, no pharmacist or pharmacist trainee | 32.2 (34.1) | 31.1 (30.7) | 32.40 (34.6) | 0.60 |
| Percent days, only attending physician□ | 8.8 (26.7) | 8.7 (25.9) | 8.90 (26.8) | 0.30 |
| ***Outcomes*** |  |  |  |  |
| Hospital mortality | 4,224 (14.7) | 4,224 (100) | 0 | <0.001 |
| Hospital LOS, days | 12.3±17.0 | 14.1±19.6 | 12.0±16.5 | <0.001 |
| ICU LOS, days | 5.8±9.6 | 8.7±12.8 | 5.3±8.8 | <0.001 |
| Duration of mechanical ventilation, days | 2.4±18.3 | 5.1±8.0 | 1.9±19.4 | <0.001 |

Data presented as mean (±SD) or n (%)
CMM: comprehensive medication management, CMS: Center for Medicare & Medicaid Services, ICU: intensive care unit, LOS: length of stay, MRC-ICU: medication regimen complexity- intensive care unit, SOFA: sequential organ failure assessment, VA: Veterans Affairs
\*worst score during the first 24 hours of ICU stay
**†**Inclusion criteria specified ≥18 years of age; however, some institutions allowed patients ≥18 years of age in the pediatric ICU
**‡**CMM delivered on interprofessional rounds: the pharmacist attended multidisciplinary rounds and verbally provided CMM (including review of medications and recommendations); CMM delivered outside of interprofessional rounds: the pharmacist or trainee provided CMM (reviewed medications and provided recommendations) but did not attend interprofessional rounds; Abbreviated CMM delivered: the pharmacist provided abbreviated CMM which includes brief medication review but does not include full patient review (e.g. progress notes, results) and recommendations were provided outside of rounds; CMM not delivered (absence of CMM): the patient received no medication review from a pharmacist outside of pharmacokinetic monitoring and prospective medication order verification
**§**Percent of assigned ICU teams pharmacist rounded is calculated by total number of ICU medical teams the pharmacist attended and provided CMM on interprofessional rounds for divided by total number of ICU medical teams providing care for patients that the pharmacist was assigned to provide CMM for
□Only attending physician refers to composition of the primary medical team. On these days, the patient received care from only the attending physician and did not receive care from any medical residents, fellows, or advanced practice providers.

**Figure 1.**
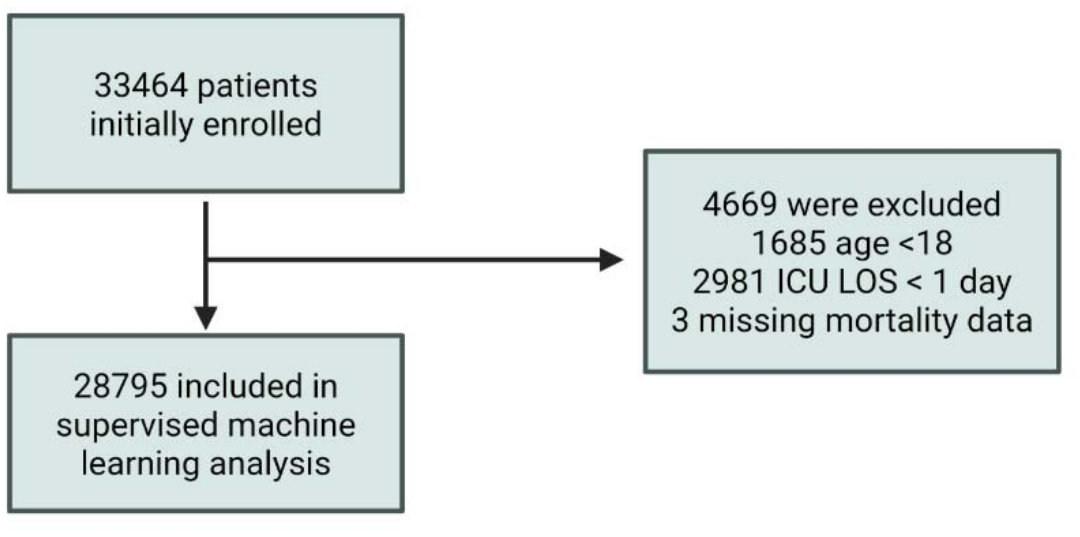
Inclusion Flowchart. ICU: intensive care unit, LOS: length of stay

The Random Forest model had an area under the receiver operating characteristic (AUROC) of 0.800 for mortality prediction with bootstrapped 95% CI 0.784-0.815 (**Table 2**). This is increased compared to the logistic regression model which had an AUROC of 0.799. Calibration curves for the three models, based on the held-out test set, are reported in the **Supplementary Appendix**.

**Table 2.**
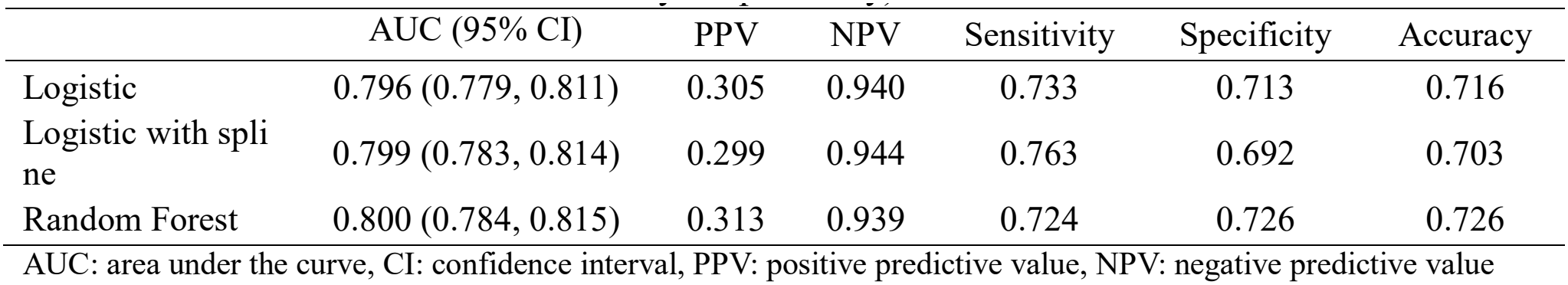
Predictive Performance Metrics of Models for In-Hospital Mortality (the cutoff for each model was chosen to maximize Sensitivity + Specificity)

|  | AUC (95% CI) | PPV | NPV | Sensitivity | Specificity | Accuracy |
|---|---|---|---|---|---|---|
| Logistic | 0.796 (0.779, 0.811) | 0.305 | 0.940 | 0.733 | 0.713 | 0.716 |
| Logistic with spline | 0.799 (0.783, 0.814) | 0.299 | 0.944 | 0.763 | 0.692 | 0.703 |
| Random Forest | 0.800 (0.784, 0.815) | 0.313 | 0.939 | 0.724 | 0.726 | 0.726 |

AUC: area under the curve, CI: confidence interval, PPV: positive predictive value, NPV: negative predictive value

A feature importance graph was plotted, which illustrates which independent variables are the most important for the model’s prediction (see **Figure 2**). In descending order, the most important features were: SOFA score, age, pharmacist-to-patient ratio, MRC-ICU score, and percentage of medical teams rounded with by the pharmacist. Subsequently, partial dependence plots were plotted for the top fifteen most important features (see **Supplemental Appendix**). The partial dependence plot for pharmacist-to-patient ratio is depicted in **Figure 3**. This plot indicates the lowest mortality in the range of 12-15 ICU patients per clinical pharmacist, with mortality increasing around a pharmacist-to-patient ratio of >15 patients.

**Figure 2.**
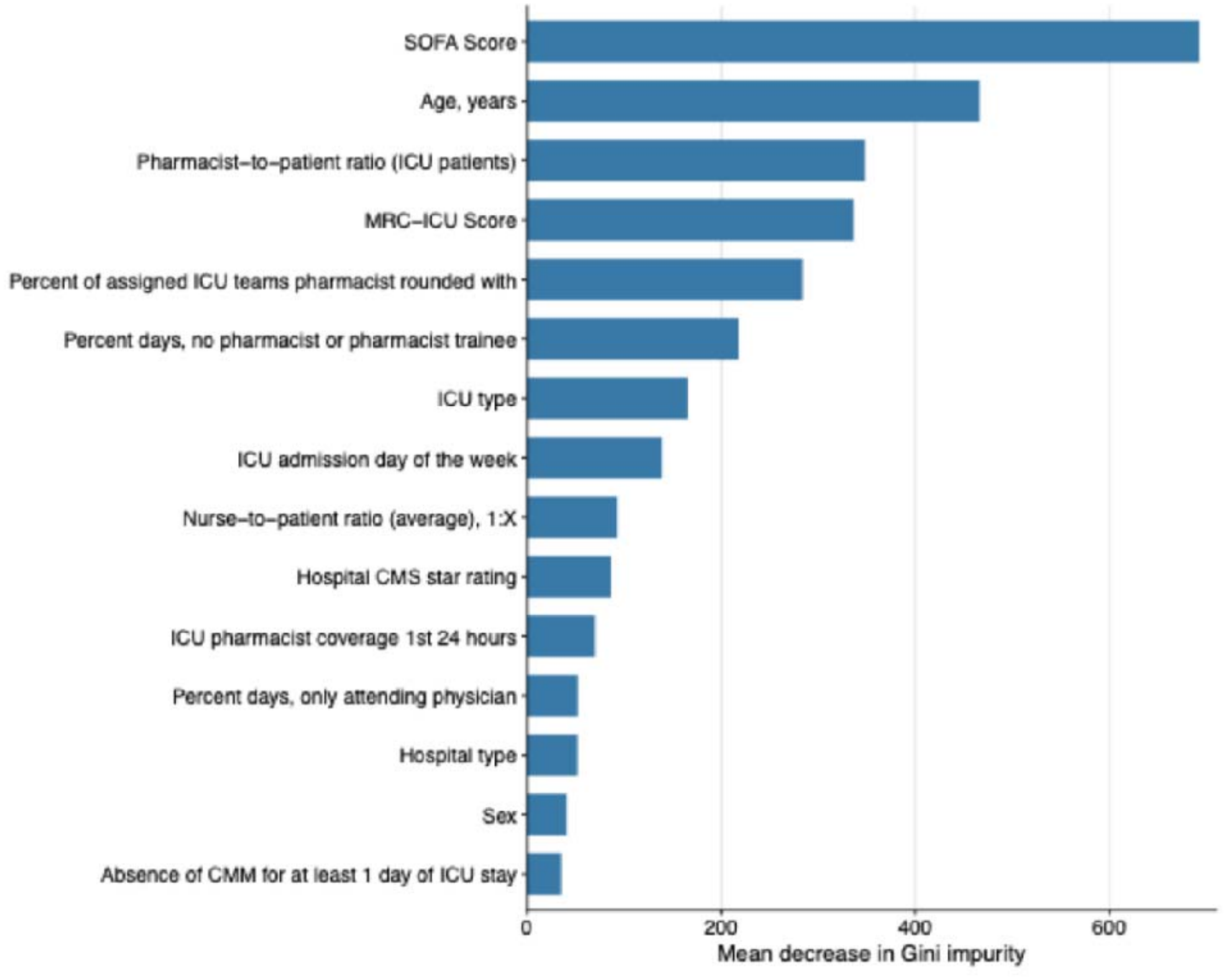
Random forest feature importance measured by mean decrease Gini. Higher values indicate greater contribution of the feature to model classification performance.

**Figure 3.**
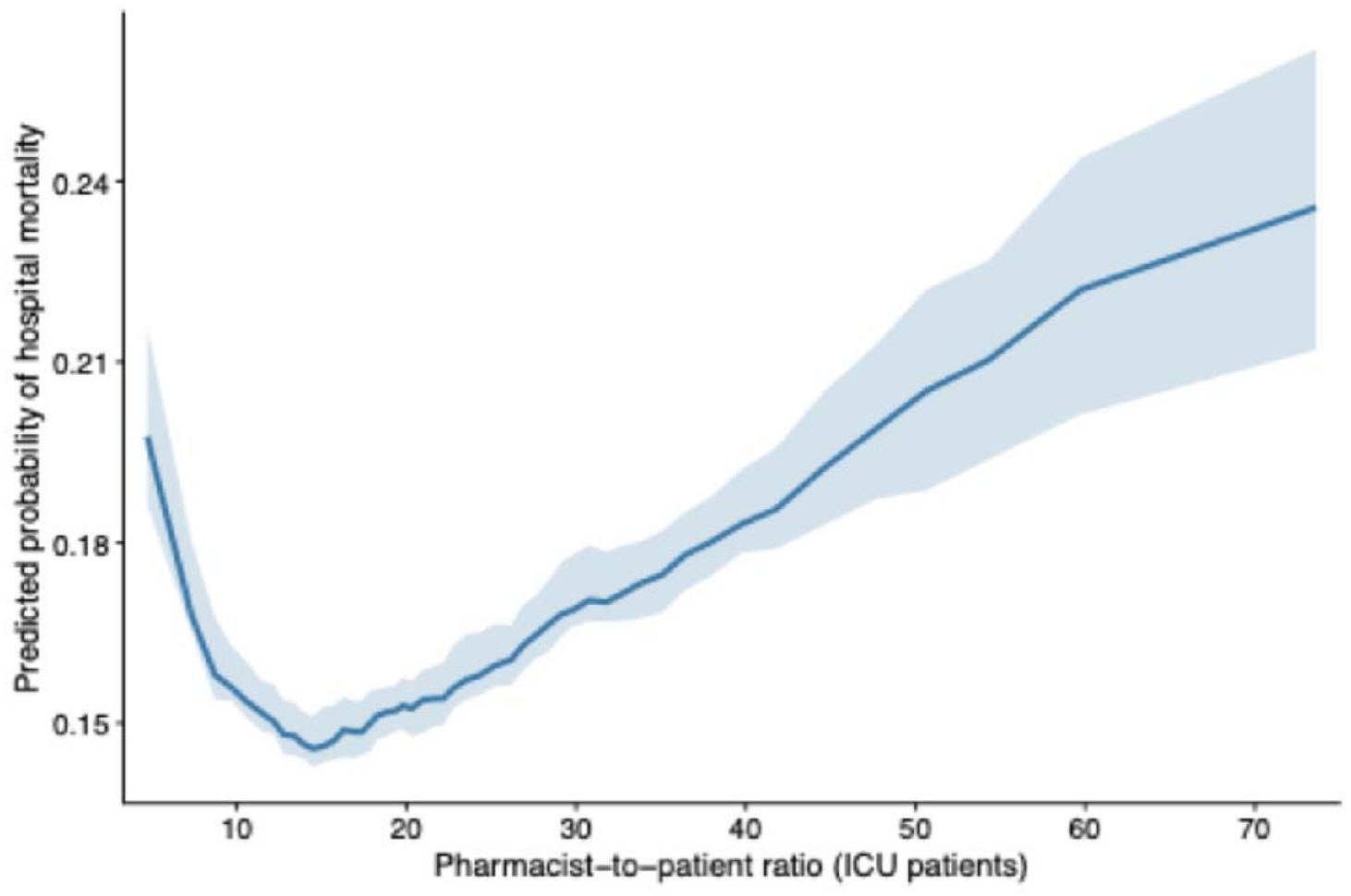
Partial dependence plot of predicted probability of hospital mortality using partial dependence plot from Random Forest analysis. ICU: intensive care unit 95% of the patients included in this study had an average pharmacist-to-patient ratio between 1:7 and 1:46 Pharmacist-to-patient ratio depicted as 1:X, with X being represented on the X axis ICU: intensive care unit, MRC-ICU: medication regimen complexity-intensive care unit, SOFA: sequential organ failure assessment

## Discussion

In this large, multi-center evaluation of adults managed in the ICU applying supervised machine learning methodology, pharmacist workload variables were top predictors of ICU mortality. The Random Forest model demonstrated good discrimination for mortality prediction (AUROC 0.800; 95% CI, 0.784–0.815), with performance comparable to conventional logistic regression (AUROC 0.799). Notably, pharmacist-to-patient ratio emerged as the third most important predictor of mortality, following severity of illness and age, and preceding medication regimen complexity and pharmacist participation in interprofessional rounds. While this is an observational cohort study, the relationships observed in the Random Forest model are in the context of top predictors and contributors to hospital mortality for patients admitted to the ICU, including severity of illness, age, and admission ICU.^42-44^ Partial dependence analysis identified the lowest predicted mortality at pharmacist-to-patient ratios of approximately 12–15 patients per pharmacist, with predicted mortality increasing above 15 patients. These findings suggest that pharmacist workload is an important predictor of mortality among critically ill adults and identify a potentially actionable staffing threshold that warrants prospective validation.

A principal finding of this study is the predictive importance of pharmacist-to-patient ratio relative to established determinants of mortality in critically ill patients. As expected, SOFA score and age were the strongest predictors, reflecting the well-established contributions of illness severity and patient characteristics to ICU outcomes. However, pharmacist-to-patient ratio ranked above medication regimen complexity. This finding is particularly noteworthy because pharmacist staffing represents a potentially modifiable organizational characteristic, whereas many established mortality predictors reflect underlying patient characteristics or severity of illness, potentially non-modifiable factors. Although feature importance does not establish an independent causal effect or quantify the magnitude of an association, the prominence of pharmacist-to-patient ratio within the predictive model suggests that pharmacist workload contains meaningful information for mortality prediction beyond traditional patient-level measures.

The application of supervised machine learning provides an important methodological contribution to the evaluation of critical care pharmacist staffing. Previous investigations have primarily relied on conventional statistical approaches to examine associations between pharmacist staffing practices and patient outcomes.^28,30,31,45^ Although these methods are valuable for estimating associations, they may be limited in their ability to characterize complex, nonlinear relationships and interactions among patient characteristics, clinician staffing, and institutional factors without prespecifying their functional forms. Random Forest models can accommodate nonlinear relationships and complex interactions, making them particularly well suited to evaluating multifactorial healthcare delivery processes. In the present study, the Random Forest model demonstrated discrimination comparable to logistic regression, suggesting that increased model complexity did not substantially improve overall mortality prediction. Nevertheless, the machine learning approach provided additional insights into the relative predictive importance of staffing characteristics and the potential nonlinear relationship between pharmacist workload and mortality. Thus, the principal contribution of the supervised machine learning analysis may be its ability to characterize clinically relevant patterns rather than substantially improve predictive accuracy.

This study has several important strengths. First, the large, multicenter cohort included 28,795 patients across 64 institutions, providing substantial heterogeneity in patient characteristics, pharmacist staffing practices, and ICU care environments. Second, prospective collection of patient-specific pharmacist staffing and interprofessional team data enabled a more granular assessment of staffing exposures than institution-level staffing estimates alone. Third, the inclusion of SOFA score, MRC-ICU score, and other patient-, clinician-, and institution-level characteristics allowed the model to incorporate multiple factors relevant to mortality prediction. Fourth, the use of a held-out test set and bootstrapped confidence intervals provided an assessment of model discrimination beyond the training data. Finally, combining feature importance with partial dependence analysis enhanced the interpretability of the Random Forest model and facilitated the identification of potentially actionable staffing characteristics.

Additionally, our study has several limitations. First, the observational design precludes causal inference, and the identified relationships may be influenced by residual confounding or unmeasured institutional and patient-level factors. Second, Random Forest feature importance reflects a variable’s contribution to model prediction rather than the magnitude, direction, or causal effect of its association with mortality. Importance rankings may also be influenced by correlations among predictors and the specific feature importance method used. Additionally, partial dependence plots average predictions across combinations of covariates that may not occur frequently in clinical practice, potentially limiting their interpretability when staffing characteristics are correlated with patient acuity, institutional resources, or other aspects of care delivery. Although the model demonstrated good discrimination, its performance was nearly identical to logistic regression, indicating limited incremental predictive benefit from the more complex modeling approach. Finally, the apparent staffing threshold was identified through exploratory model interpretation and requires validation in independent populations.

These findings provide a foundation for future research aimed at developing evidence-based critical care pharmacist staffing approaches. In particular, prospective studies should evaluate whether maintaining pharmacist-to-patient ratios within the range identified by this analysis improves CMM delivery and patient-centered outcomes. Further analyses incorporating measures of actual pharmacist workload, CMM activities, and interprofessional team integration may help clarify the mechanisms underlying the observed predictive relationships. External validation of the identified staffing threshold across diverse ICU settings will also be important to determine its reproducibility and clinical applicability. Ultimately, pragmatic interventional studies are needed to establish whether modifying pharmacist staffing approaches can improve survival while maintaining feasibility, scalability, and sustainability across healthcare systems.

## Conclusion

A supervised machine learning analysis found that critical care pharmacist staffing poses a modifiable factor that has potential to reduce mortality in patients managed in the ICU. The results indicate the daily care of a critical care pharmacist confers survival benefit, and align with traditional analyses of the OPTIM study.

## Data Availability

All data produced in the present study are available upon reasonable request to the authors.

## References

1. Tariq RA, Vashisht R, Sinha A, Scherbak Y. Medication Dispensing Errors and Prevention. StatPearls. 2025.

2. In: Kohn LT, Corrigan JM, Donaldson MS, eds. To Err is Human: Building a Safer Health System. 2000.

3. Donchin Y, Gopher D, Olin M, et al. A look into the nature and causes of human errors in the intensive care unit. Crit Care Med. Feb 1995;23(2):294–300. doi:10.1097/00003246-199502000-00015

4. Pronovost PJ, Thompson DA, Holzmueller CG, Lubomski LH, Morlock LL. Defining and measuring patient safety. Crit Care Clin. Jan 2005;21(1):1–19, vii. doi:10.1016/j.ccc.2004.07.006

5. Chase AM, Azimi HA, Forehand CC, et al. An Evaluation of the Relationship Between Medication Regimen Complexity as Measured by the MRC-ICU to Medication Errors in Critically Ill Patients. Hospital Pharmacy. 0(0):00185787231170386. doi:10.1177/00185787231170386

6. Erstad BL, Mann HJ, Weber RJ. Developing a Business Plan for Critical Care Pharmacy Services. Hosp Pharm. Nov 2016;51(10):856–862. doi:10.1310/hpj5110-856

7. Bates DW, Cullen DJ, Laird N, et al. Incidence of adverse drug events and potential adverse drug events. Implications for prevention. ADE Prevention Study Group. Jama. Jul 5 1995;274(1):29–34.

8. Escrivá Gracia J, Brage Serrano R, Fernández Garrido J. Medication errors and drug knowledge gaps among critical-care nurses: a mixed multi-method study. BMC Health Services Research. 2019/09/06 2019;19(1):640. doi:10.1186/s12913-019-4481-7

9. Garrouste-Orgeas M, Philippart F, Bruel C, Max A, Lau N, Misset B. Overview of medical errors and adverse events. Annals of Intensive Care. 2012/02/16 2012;2(1):2. doi:10.1186/2110-5820-2-2

10. Kwiecień-Jaguś K, Mędrzycka-Dąbrowska W, Kopeć M. Understanding Medication Errors in Intensive Care Settings and Operating Rooms—A Systematic Review. Medicina. 2025;61(3):369.

11. Moyen E, Camire E, Stelfox HT. Clinical review: medication errors in critical care. Crit Care. 2008;12(2):208. doi:10.1186/cc6813

12. Puxty K, van Mol M, Martin Delgado MC, et al. Understanding and mitigating medication errors associated with patient harm in adult intensive care units: a scoping review. Intensive Care Medicine. 2025/06/01 2025;51(6):1098–1111. doi:10.1007/s00134-025-07938-6

13. Lat I, Paciullo C, Daley MJ, et al. Position Paper on Critical Care Pharmacy Services: 2020 Update. Critical Care Medicine. 2020;48(9):e813–e834. doi:10.1097/ccm.0000000000004437

14. Sikora A, Min W, Devlin JW, et al. Effect of Comprehensive Medication Management on Mortality in Critically Ill Patients. Crit Care Med. Aug 6 2025;doi:10.1097/CCM.0000000000006802

15. Sikora A, Murray B, Henry K, et al. Consensus recommendations for the integration of critical care pharmacists on intensive care unit teams: Endorsed by the American Association of Critical-Care Nurses, American College of Clinical Pharmacy, American Society of Health-System Pharmacists, Institute for Safe Medication Practices, and Society of Critical Care Medicine. JACCP: JOURNAL OF THE AMERICAN COLLEGE OF CLINICAL PHARMACY. n/a(n/a)doi:10.1002/jac5.70084

16. Tarabichi Y, Cheng A, Bar-Shain D, et al. Improving Timeliness of Antibiotic Administration Using a Provider and Pharmacist Facing Sepsis Early Warning System in the Emergency Department Setting: A Randomized Controlled Quality Improvement Initiative. Crit Care Med. Mar 1 2022;50(3):418–427. doi:10.1097/CCM.0000000000005267

17. Kleinpell R, Grabenkort WR, Boyle WAI, Vines DL, Olsen KM. The Society of Critical Care Medicine at 50 Years: Interprofessional Practice in Critical Care: Looking Back and Forging Ahead. Critical Care Medicine. 2021;49(12):2017–2032. doi:10.1097/ccm.0000000000005276

18. Clemmons AB, Alexander M, DeGregory K, Kennedy L. The Hematopoietic Cell Transplant Pharmacist: Roles, Responsibilities, and Recommendations from the ASBMT Pharmacy Special Interest Group. Biology of Blood and Marrow Transplantation. 2018;24(5):914–922. doi:10.1016/j.bbmt.2017.12.803

19. Dunn SP, Birtcher KK, Beavers CJ, et al. The role of the clinical pharmacist in the care of patients with cardiovascular disease. J Am Coll Cardiol. Nov 10 2015;66(19):2129–2139. doi:10.1016/j.jacc.2015.09.025

20. Agarwal A, Chen J-T, Coopersmith CM, et al. SWEAT ICU—an observational study of physician workload and the association of physician outcomes in academic ICUs. Critical care explorations. 2022;4(10):e0774.

21. Altafin JAM, Grion CMC, Tanita MT, et al. Nursing Activities Score and workload in the intensive care unit of a university hospital. Revista Brasileira de terapia intensiva. 2014;26:292–298.

22. Dara SI, Afessa B. Intensivist-to-bed ratio: association with outcomes in the medical ICU. Chest. 2005;128(2):567–572.

23. Gershengorn HB, Harrison DA, Garland A, Wilcox ME, Rowan KM, Wunsch H. Association of intensive care unit patient-to-intensivist ratios with hospital mortality. JAMA internal medicine. 2017;177(3):388–396.

24. Gershengorn HB, Pilcher DV, Litton E, Anstey M, Garland A, Wunsch H. Association of patient-to-intensivist ratio with hospital mortality in Australia and New Zealand. Intensive care medicine. 2022;48(2):179–189.

25. Jung M, Park H, Kang D, et al. The effect of bed-to-nurse ratio on hospital mortality of critically ill children on mechanical ventilation: a nationwide population-based study. Annals of intensive care. 2020;10(1):159.

26. Miranda DR, De Rijk A, Schaufeli W. Simplified Therapeutic Intervention Scoring System: the TISS-28 items--results from a multicenter study. Critical care medicine. 1996;24(1):64–73.

27. Burden M, Dyrbye L. Evidence-Based Work Design - Bridging the Divide. N Engl J Med. Mar 13 2025;392(11):1044–1046. doi:10.1056/NEJMp2412389

28. Sikora A, Ayyala D, Rech MA, et al. Impact of Pharmacists to Improve Patient Care in the Critically Ill: A Large Multicenter Analysis Using Meaningful Metrics With the Medication Regimen Complexity-ICU (MRC-ICU) Score. Crit Care Med. Sep 1 2022;50(9):1318–1328. doi:10.1097/CCM.0000000000005585

29. Smetana KS, Flannery AH, Gurnani PK, et al. PHarmacist avoidance or reductions in medical costs in CRITically ill adults rounding with one SERVICE compared to two or more services: PHARM-CRIT-SERVICE. JACCP: JOURNAL OF THE AMERICAN COLLEGE OF CLINICAL PHARMACY. 2023;6(9):1000–1007. doi:10.1002/jac5.1798

30. Leape LL, Cullen DJ, Clapp MD, et al. Pharmacist participation on physician rounds and adverse drug events in the intensive care unit. JAMA. Jul 21 1999;282(3):267–70. doi:10.1001/jama.282.3.267

31. Lee H, Ryu K, Sohn Y, Kim J, Suh GY, Kim E. Impact on Patient Outcomes of Pharmacist Participation in Multidisciplinary Critical Care Teams: A Systematic Review and Meta-Analysis. Crit Care Med. Sep 2019;47(9):1243–1250. doi:10.1097/CCM.0000000000003830

32. Cullen DJ, Sweitzer BJ, Bates DW, Burdick E, Edmondson A, Leape LL. Preventable adverse drug events in hospitalized patients: a comparative study of intensive care and general care units. Crit Care Med. Aug 1997;25(8):1289–97. doi:10.1097/00003246-199708000-00014

33. de Lemos J, Loewen P, Nagle C, et al. Preventable adverse drug events causing hospitalisation: identifying root causes and developing a surveillance and learning system at an urban community hospital, a cross-sectional observational study. BMJ Open Qual. Jan 2021;10(1)doi:10.1136/bmjoq-2020-001161

34. National Action Plan for Adverse Drug Event Prevention (2014).

35. Keats K, Sikora A, Heavner MS, Chen X, Smith SE. Optimizing Pharmacist Team-Integration for ICU Patient Management: Rationale, Study Design, and Methods for a Multicentered Exploration of Pharmacist-to-Patient Ratio. Crit Care Explor. Sep 2023;5(9):e0956. doi:10.1097/CCE.0000000000000956

36. Smith SE, Henry KR, Heavner MS, et al. Optimization of Pharmacist Medication Management and Mortality in the ICU. Chest. Sep 29 2026;doi:10.1016/j.chest.2026.09.027

37. Norgeot B, Quer G, Beaulieu-Jones BK, et al. Minimum information about clinical artificial intelligence modeling: the MI-CLAIM checklist. Nat Med. Sep 2020;26(9):1320–1324. doi:10.1038/s41591-020-1041-y

38. von Elm E, Altman DG, Egger M, et al. The Strengthening the Reporting of Observational Studies in Epidemiology (STROBE) statement: guidelines for reporting observational studies. J Clin Epidemiol. Apr 2008;61(4):344–9. doi:10.1016/j.jclinepi.2007.11.008

39. World Medical A. World Medical Association Declaration of Helsinki: ethical principles for medical research involving human subjects. JAMA. Nov 27 2013;310(20):2191–4. doi:10.1001/jama.2013.281053

40. Vincent JL, Moreno R, Takala J, et al. The SOFA (Sepsis-related Organ Failure Assessment) score to describe organ dysfunction/failure. On behalf of the Working Group on Sepsis-Related Problems of the European Society of Intensive Care Medicine. Intensive Care Med. Jul 1996;22(7):707–10. doi:10.1007/BF01709751

41. Breiman L. Random Forests. Machine Learning. 2001/10/01 2001;45(1):5–32. doi:10.1023/A:1010933404324

42. Wallace DJ, Angus DC, Barnato AE, Kramer AA, Kahn JM. Nighttime intensivist staffing and mortality among critically ill patients. N Engl J Med. May 31 2012;366(22):2093–101. doi:10.1056/NEJMsa1201918

43. Ranzani OT, Singer M, Salluh JIF, et al. Development and Validation of the Sequential Organ Failure Assessment (SOFA)-2 Score. JAMA. 2025;doi:10.1001/jama.2025.20516

44. Iwase S, Nakada TA, Shimada T, et al. Prediction algorithm for ICU mortality and length of stay using machine learning. Sci Rep. Jul 28 2022;12(1):12912. doi:10.1038/s41598-022-17091-5

45. Montazeri M, Cook DJ. Impact of a clinical pharmacist in a multidisciplinary intensive care unit. Critical Care Medicine. 1994;22(6):1044–1048.

