## Supplemental Appendix for "Multi-center, observational study of pharmacist-to-patient ratio and mortality in the ICU: a supervised machine learning approach"

**Supplementary Appendix**

### List of Optimizing Pharmacist Team-Integration for ICU Patient Management (OPTIM) Investigators

### List of Acknowledgements

### Reporting of Observational Studies in Epidemiology (STROBE) Checklist

|  | Item No | Recommendation | Page No |
| --- | --- | --- | --- |
| **Title and abstract** | 1 | (*a*) Indicate the study’s design with a commonly used term in the title or the abstract | 1-3 |
|  |  | (*b*) Provide in the abstract an informative and balanced summary of what was done and what was found | 3 |
| Introduction | | | |
| Background/rationale | 2 | Explain the scientific background and rationale for the investigation being reported | 4 |
| Objectives | 3 | State specific objectives, including any prespecified hypotheses | 4 |
| Methods | | | |
| Study design | 4 | Present key elements of study design early in the paper | 5, Supplemental |
| Setting | 5 | Describe the setting, locations, and relevant dates, including periods of recruitment, exposure, follow-up, and data collection | 5 |
| Participants | 6 | (*a*) Give the eligibility criteria, and the sources and methods of selection of participants. Describe methods of follow-up | 5 |
|  |  | (*b*) For matched studies, give matching criteria and number of exposed and unexposed | Supplemental propensity score matching analysis |
| Variables | 7 | Clearly define all outcomes, exposures, predictors, potential confounders, and effect modifiers. Give diagnostic criteria, if applicable | 5 |
| Data sources/ measurement | 8* | For each variable of interest, give sources of data and details of methods of assessment (measurement). Describe comparability of assessment methods if there is more than one group | 5 |
| Bias | 9 | Describe any efforts to address potential sources of bias | 5 |
| Study size | 10 | Explain how the study size was arrived at | 5 |
| Quantitative variables | 11 | Explain how quantitative variables were handled in the analyses. If applicable, describe which groupings were chosen and why | 5 |
| Statistical methods | 12 | (*a*) Describe all statistical methods, including those used to control for confounding | 5-6 |
|  |  | (*b*) Describe any methods used to examine subgroups and interactions | Supplemental |
|  |  | (*c*) Explain how missing data were addressed | Supplemental |
|  |  | (*d*) If applicable, explain how loss to follow-up was addressed | Supplemental |
|  |  | (*e*) Describe any sensitivity analyses | Supplemental |
| Results | | |  |
| Participants | 13* | (a) Report numbers of individuals at each stage of study—eg numbers potentially eligible, examined for eligibility, confirmed eligible, included in the study, completing follow-up, and analyzed | 7, Table 1 |
|  |  | (b) Give reasons for non-participation at each stage | Figure 1 |
|  |  | (c) Consider use of a flow diagram | Figure 1 |
| Descriptive data | 14* | (a) Give characteristics of study participants (eg demographic, clinical, social) and information on exposures and potential confounders | 5 |
|  |  | (b) Indicate number of participants with missing data for each variable of interest | Supplemental |
|  |  | (c) Summarize follow-up time (eg, average and total amount) | 5 |
| Outcome data | 15* | Report numbers of outcome events or summary measures over time | 5, Table 1 |

| Main results | 16 | (*a*) Give unadjusted estimates and, if applicable, confounder-adjusted estimates and their precision (eg, 95% confidence interval). Make clear which confounders were adjusted for and why they were included | 7, Table 1 |
| --- | --- | --- | --- |
|  |  | (*b*) Report category boundaries when continuous variables were categorized | 7 |
|  |  | (*c*) If relevant, consider translating estimates of relative risk into absolute risk for a meaningful time period | 7 |
| Other analyses | 17 | Report other analyses done—eg analyses of subgroups and interactions, and sensitivity analyses | Supplemental |
| Discussion | | | |
| Key results | 18 | Summarize key results with reference to study objectives | 8 |
| Limitations | 19 | Discuss limitations of the study, taking into account sources of potential bias or imprecision. Discuss both direction and magnitude of any potential bias | 8-9 |
| Interpretation | 20 | Give a cautious overall interpretation of results considering objectives, limitations, multiplicity of analyses, results from similar studies, and other relevant evidence | 8-9 |
| Generalizability | 21 | Discuss the generalizability (external validity) of the study results | 8-9 |
| Other information | | | |
| Funding | 22 | Give the source of funding and the role of the funders for the present study and, if applicable, for the original study on which the present article is based | 2 |

*Give information separately for exposed and unexposed groups.

**Note:** An Explanation and Elaboration article discusses each checklist item and gives methodological background and published examples of transparent reporting. The STROBE checklist is best used in conjunction with this article (freely available on the Web sites of PLoS Medicine at http://www.plosmedicine.org/, Annals of Internal Medicine at http://www.annals.org/, and Epidemiology at http://www.epidem.com/). Information on the STROBE Initiative is available at http://www.strobe-statement.org.

### MI-CLAIM Checklist

| **Before paper submission** | | |
| --- | --- | --- |
| **Study design (Part 1)** | **Page number** | **Notes if not completed** |
| The clinical problem in which the model will be employed is clearly detailed in the paper. | 4 |  |
| The research question is clearly stated. | 4 |  |
| All cohort selection criteria and study design are detailed in such a way that they can be reproduced by an external researcher. | 5, Supplemental |  |
| Details on how labels were generated are described, including any annotation guidelines, level of experience of annotators, inter-annotator scores, etc. | 5-6, Supplemental |  |
| Is the output data type categorical, continuous, or unstructured? | ☐ Categorical  ☐ Continuous  ☐ Unstructured | |
| The characteristics of the cohorts are detailed in the text and are shown to be representative of real-world clinical settings. | Table 1 |  |
| **Resources and optimization (Part 2)** | **Page number** | **Notes if not completed** |
| Model/application components are clearly detailed including: base model(s) used, embedding model(s), retrieval model(s), and other auxiliary models or tools. | 6 |  |
| The origin of all data sources for model training, finetuning, or inference is described and the original format is detailed in the paper. | 6 |  |
| All data preprocessing for model training, finetuning, or inference is described, including appropriate randomization and other transformations. | 6, Supplemental |  |
| The independence between training, validation (including for prompt engineering), and test sets has been described, and data is split at the patient level. | n/a |  |
| **Model performance and evaluation (Parts 3-4)** | **Page number** | **Notes if not completed** |
| The state-of-the-art solution used as a baseline for comparison has been identified and detailed. | n/a |  |
| The performance comparison between the baseline and the proposed model is presented with the appropriate statistical significance. | n/a |  |
| Identify what evaluation(s) were performed, and provide clear justifications for the primary metrics used for each evaluation. | ☐Overlap accuracy  ☐Semantic accuracy  ☐Clinical utility |  |
| If applicable, details on human evaluation are described, including any evaluation guidelines, level of experience of evaluators, inter-reviewer scores, etc. | n/a |  |
| **Model examination (Part 5)** | **Page number** | **Notes if not completed** |
| Relevant interpretability techniques, error analysis, and/or other approaches are applied to demonstrate an absence of unreasonable risk and brittleness, including a low risk of catastrophic and especially undetected failure. | 8-9 |  |
| A discussion of the risk revealed by the examination results is presented with respect to model/algorithm performance. | 8-9 |  |
| Which step(s) have been taken to understand model biases, privacy and security concerns, and other potential harm? | ☐ Discussion  ☐ Identification  ☐ Mitigation |  |
| A discussion and/or assessment of relevant distribution shifts and their impact on the model's performance has been provided | 8-9 |  |
| The authors provide recommendations or discussion of post-deployment evaluation | 8-9 |  |
| **Reproducibility (Part 6)** | **Page number** | **Notes** |
| **Data transparency: choose appropriate tier of transparency** | | |
| Tier 1: complete sharing of the code and data, including all prompts tested, software dependencies, and evaluation setups. |  |  |
| Tier 2A: complete sharing of the code with synthetic data provided |  |  |
| Tier 2B: complete sharing of the code |  |  |
| Tier 3: no sharing of code or data | 2 |  |
| **Model transparency** | | |
| Model hyperparameters, along with infrastructure and compute requirements for running and/or developing the model are included, specifying hardware type, costs, and training time where applicable. | 8 |  |
| A clinical model card is included summarizing the model capabilities, intended use, descriptions of any dataset or other integrations, limitations, potential biases, and risks |  |  |
| If applicable: Model weights are released to a secure repository and/or with appropriate use agreements. |  |  |

### Disclosures

Authors with conflicts of interest are listed below. If an author is not listed, they reported no conflicts of interest.

### Supplemental Methods

#### Missing Data

Among the 15 included predictors, missing values were imputed using multiple imputation by chained equations (MICE), generating 10 imputed datasets. Predictive mean matching was used for continuous variables and polytomous regression for categorical variables. Patients were randomly split into a training set (80%) and a held-out test set (20%), stratified by in-hospital mortality. Calibration was assessed in the held-out test set.

#### Sensitivity Analyses

Four sensitivity analyses were performed using the same training-test split, hyperparameter tuning, and evaluation procedures as the primary analysis. First, to assess the effect of imputation, the analysis was repeated among patients with complete data for all predictors. Second and third, the analysis was restricted to patients whose most common ICU type was a medical ICU and to patients at academic medical centers. Fourth, in the first day analysis, ICU type, pharmacist-to-patient ratio, nurse-to-patient ratio, and percent of assigned ICU teams the pharmacist rounded with were measured on the first ICU day; presence of a pharmacy trainee and medical team coverage on the first day were added; and predictors summarized over the entire ICU stay (absence of CMM for at least 1 day of ICU stay, percent of days with no pharmacist or pharmacist trainee, and percent of days with only an attending physician) were not included.

### Main Cohort with Imputation of Missing Data

#### Figure S1. Calibration Curves for Three Models

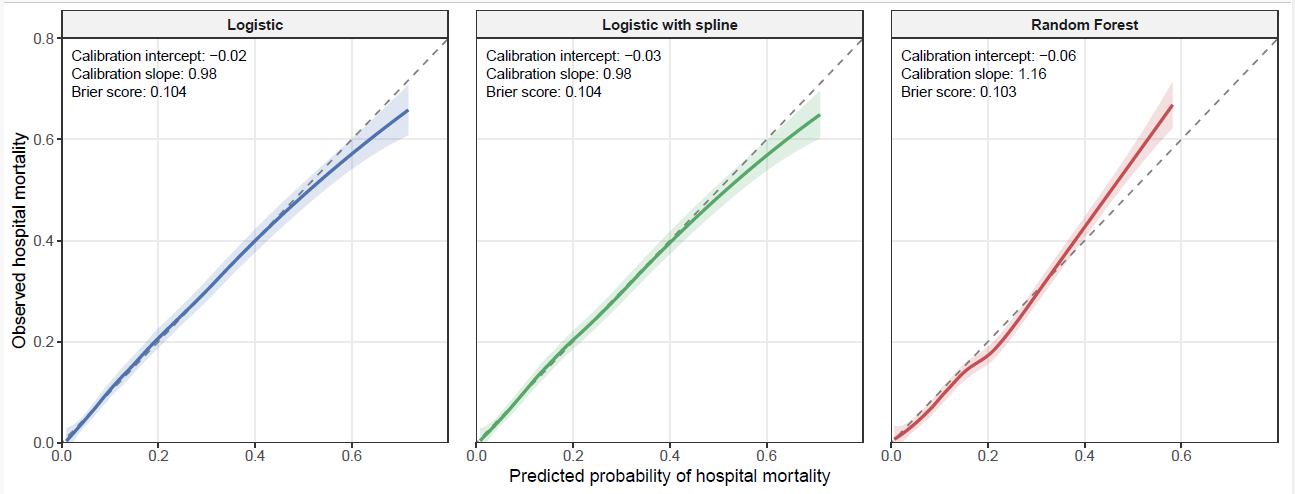

In each panel, the x-axis is the predicted probability of hospital mortality and the y-axis is the observed mortality. The dashed diagonal line represents perfect calibration, where predicted and observed mortality are equal. The solid line is the smoothed calibration curve with its 95% CI (shaded band). A curve below the dashed line means the model overestimates risk, and a curve above it means it underestimates risk. Overall, all three models are reasonably well calibrated.

#### Figure S2. Partial Dependence Plot for SOFA Score in Imputed Dataset (N=28795)

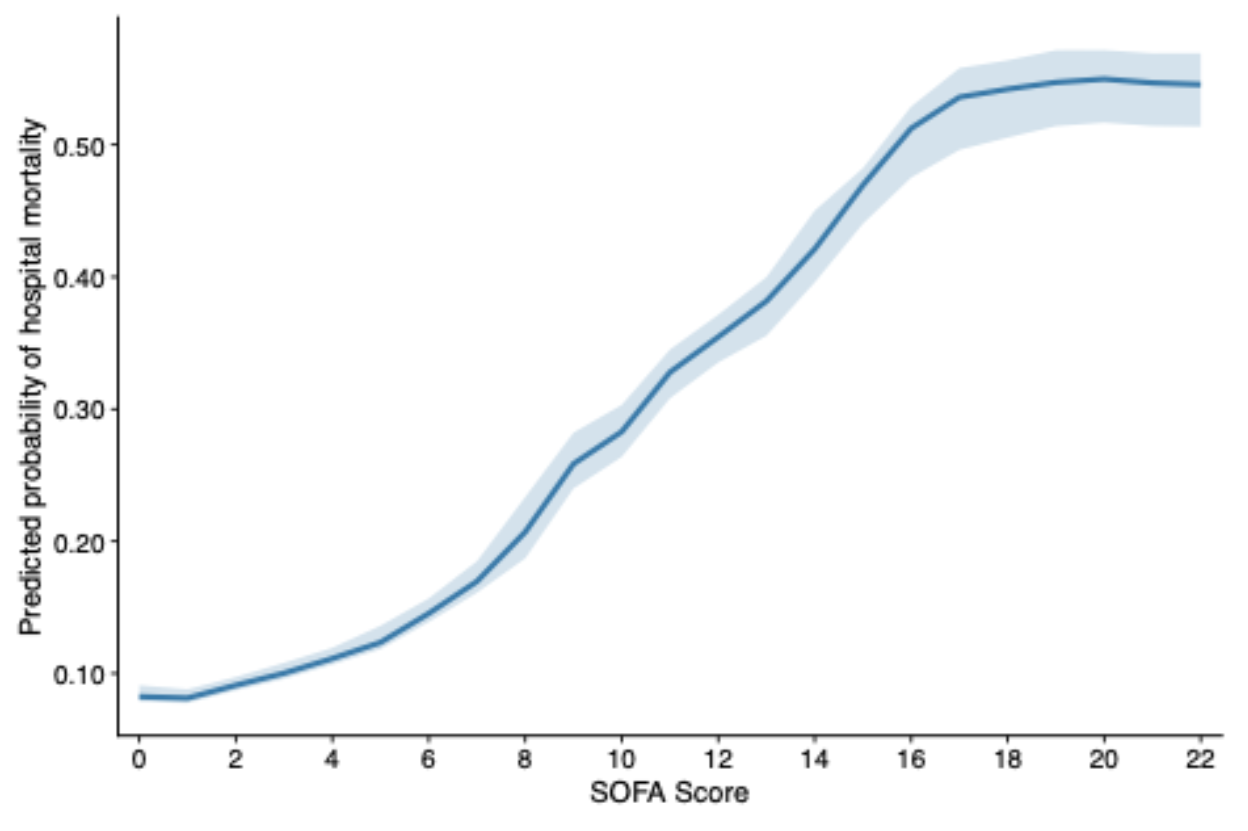

SOFA: sequential organ failure assessment

Figure S3. Partial Dependence Plot for Age in Imputed Dataset (N=28795)

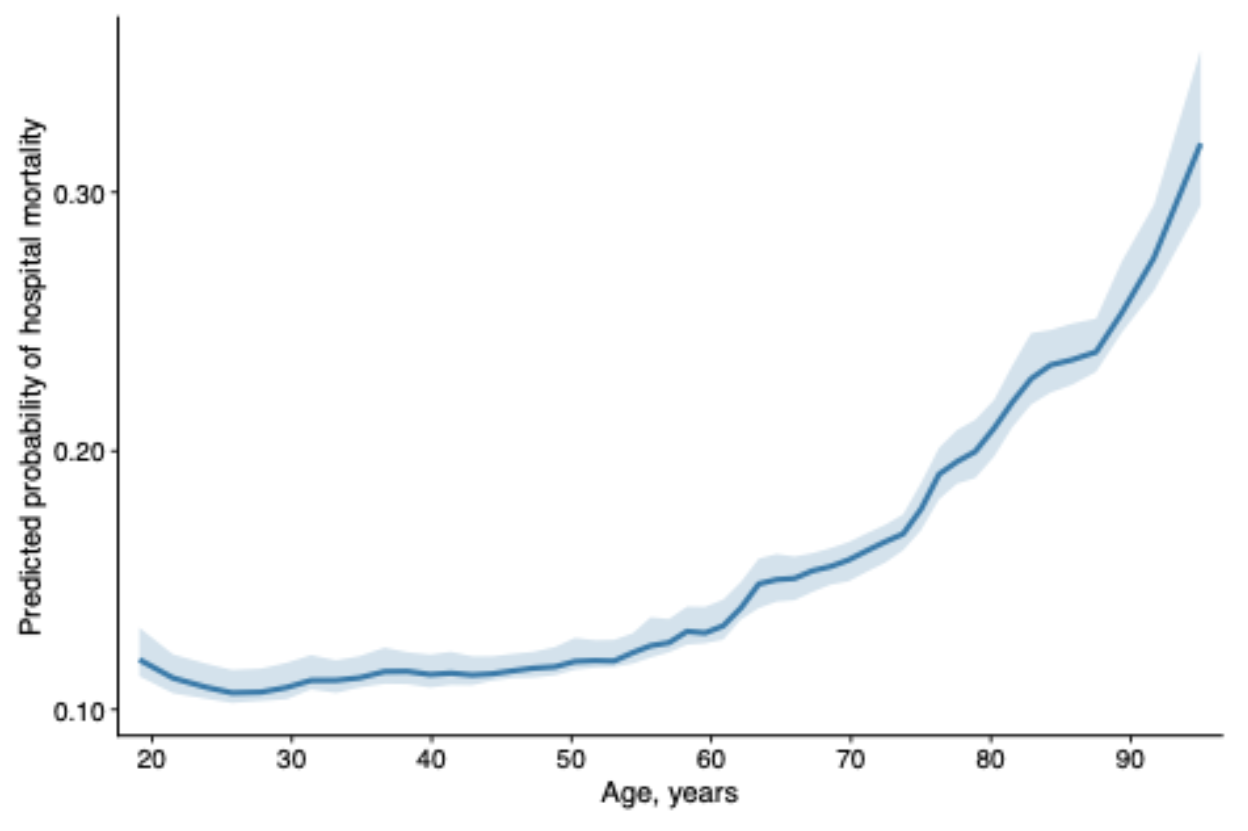

#### Figure S4. Partial Dependence Plot for Pharmacist-to-Patient ratio in Imputed Dataset (N=28795)

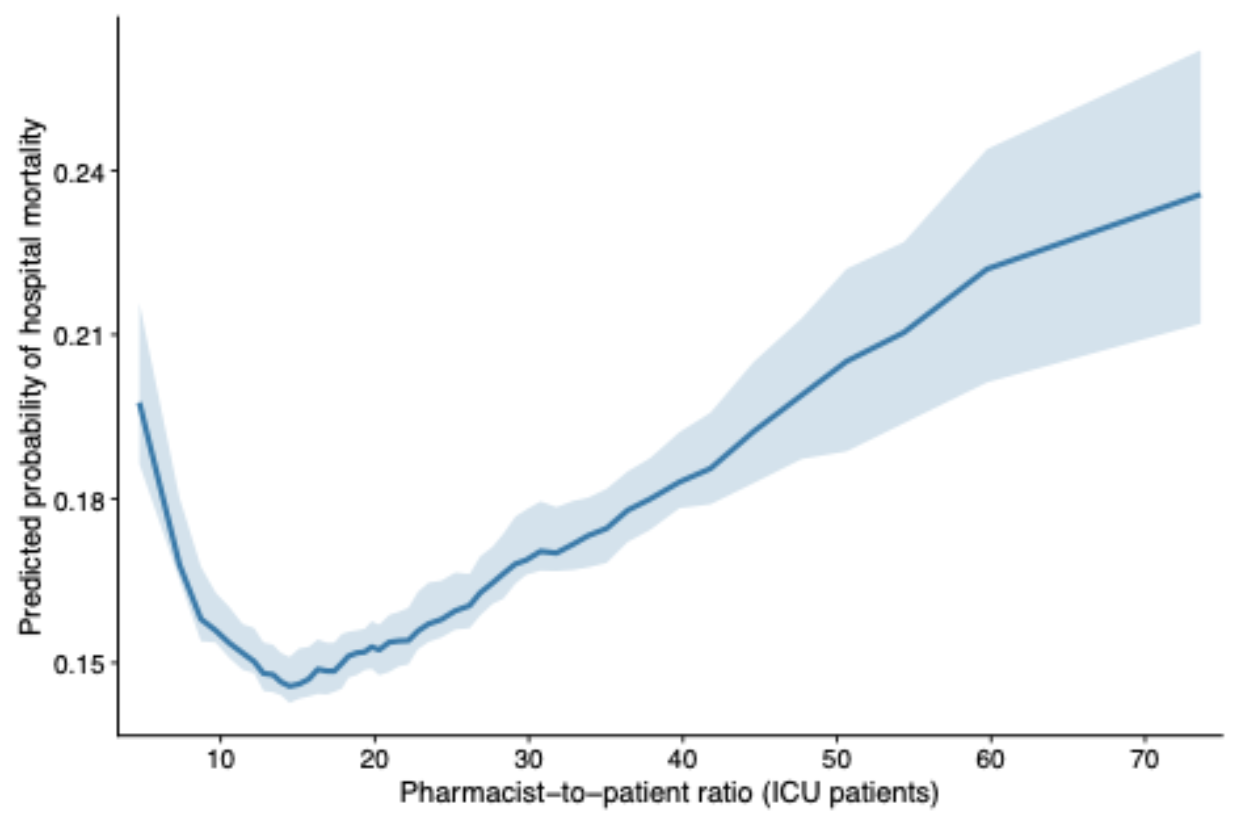

ICU: intensive care unit

#### Figure S5. Partial Dependence Plot for MRC-ICU Score in Imputed Dataset (N=28795)

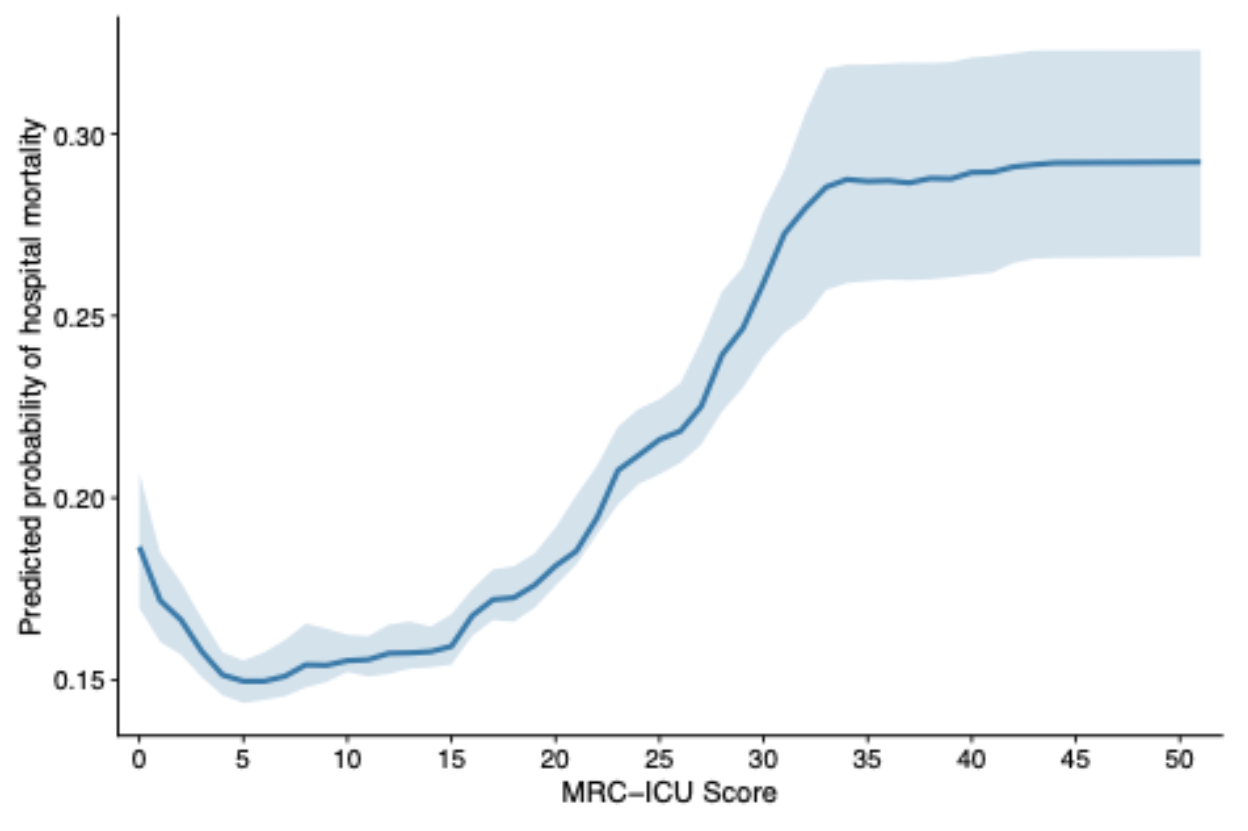

MRC-ICU: medication regimen complexity- intensive care unit score

#### Figure S6. Partial Dependence Plot for Percent of Assigned ICU Teams Pharmacist Rounded With in Imputed Dataset (N=28795)

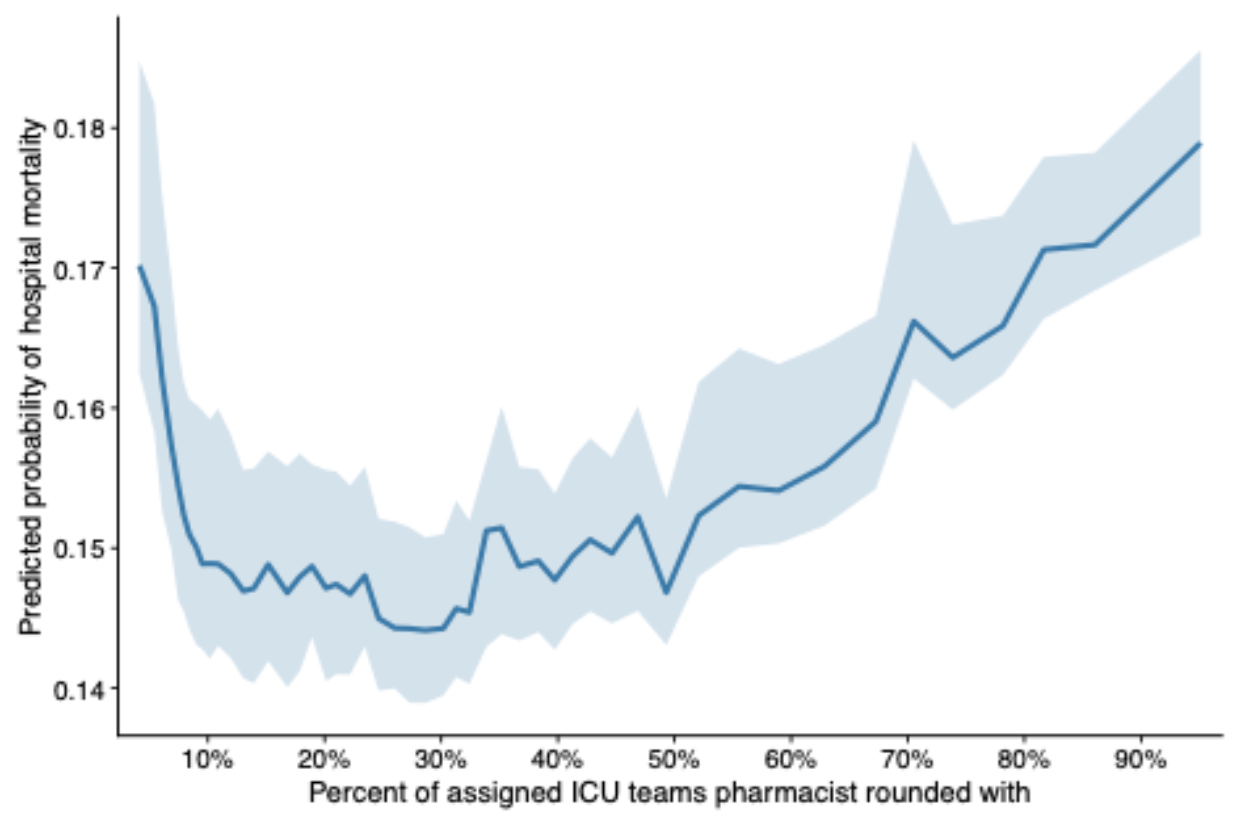

#### Figure S7. Partial Dependence Plot for ICU Admission Day of the Week in Imputed Dataset (N=28795)

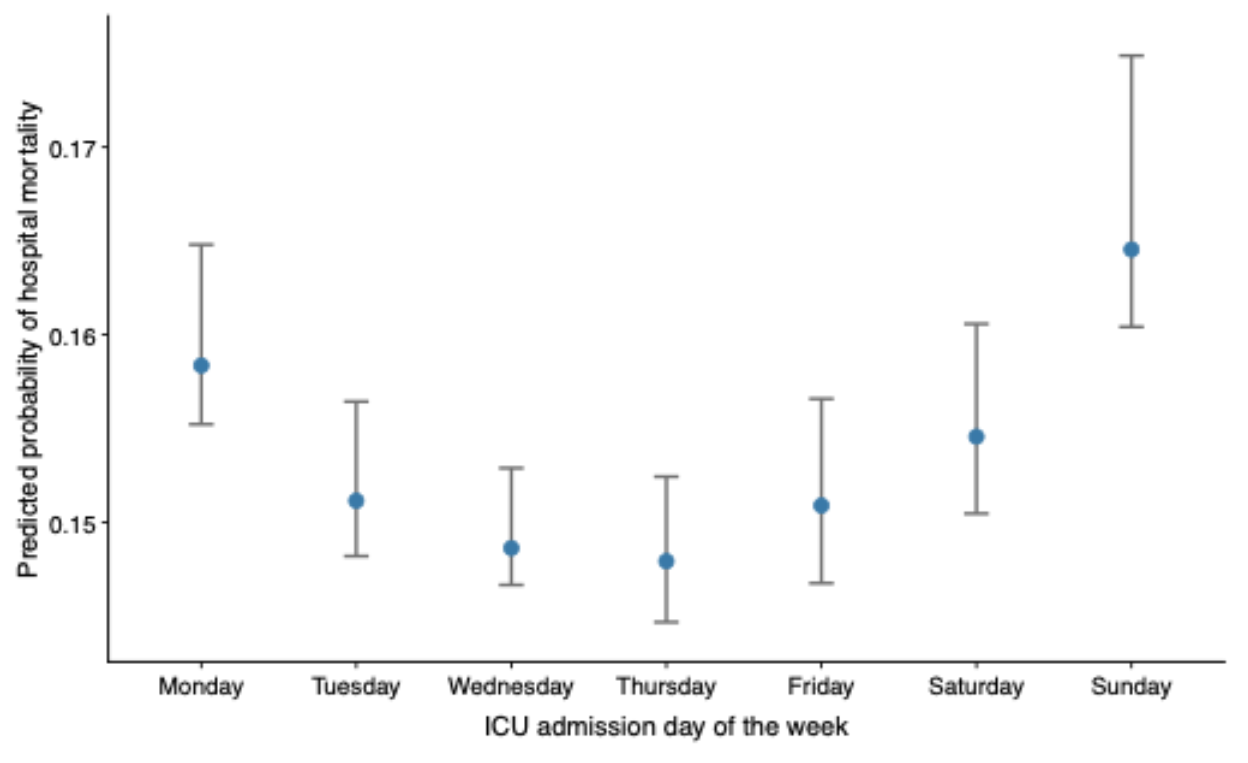

#### Figure S8. Partial Dependence Plot for Percent Days, No Pharmacist or Trainee in Imputed Dataset (N=28795)

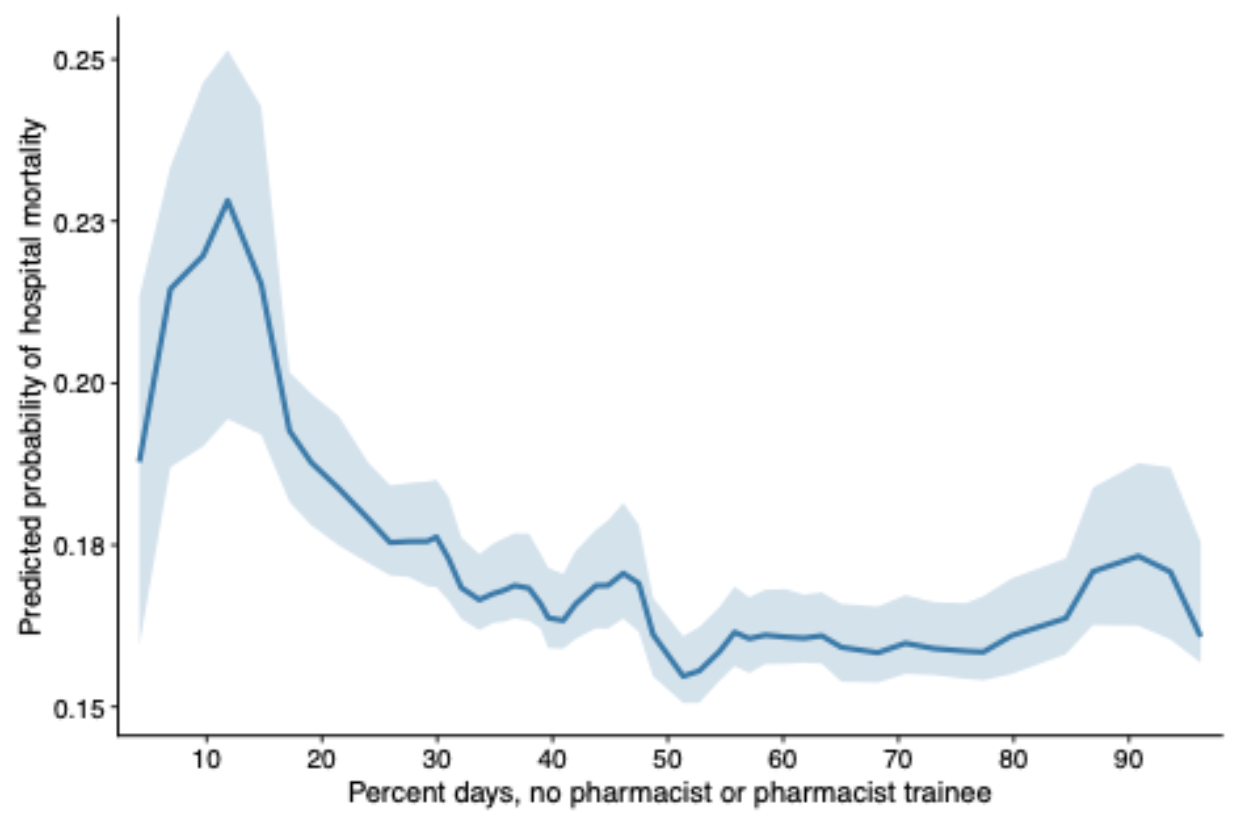

#### Figure S9. Partial Dependence Plot for ICU Type in Imputed Dataset (N=28795)

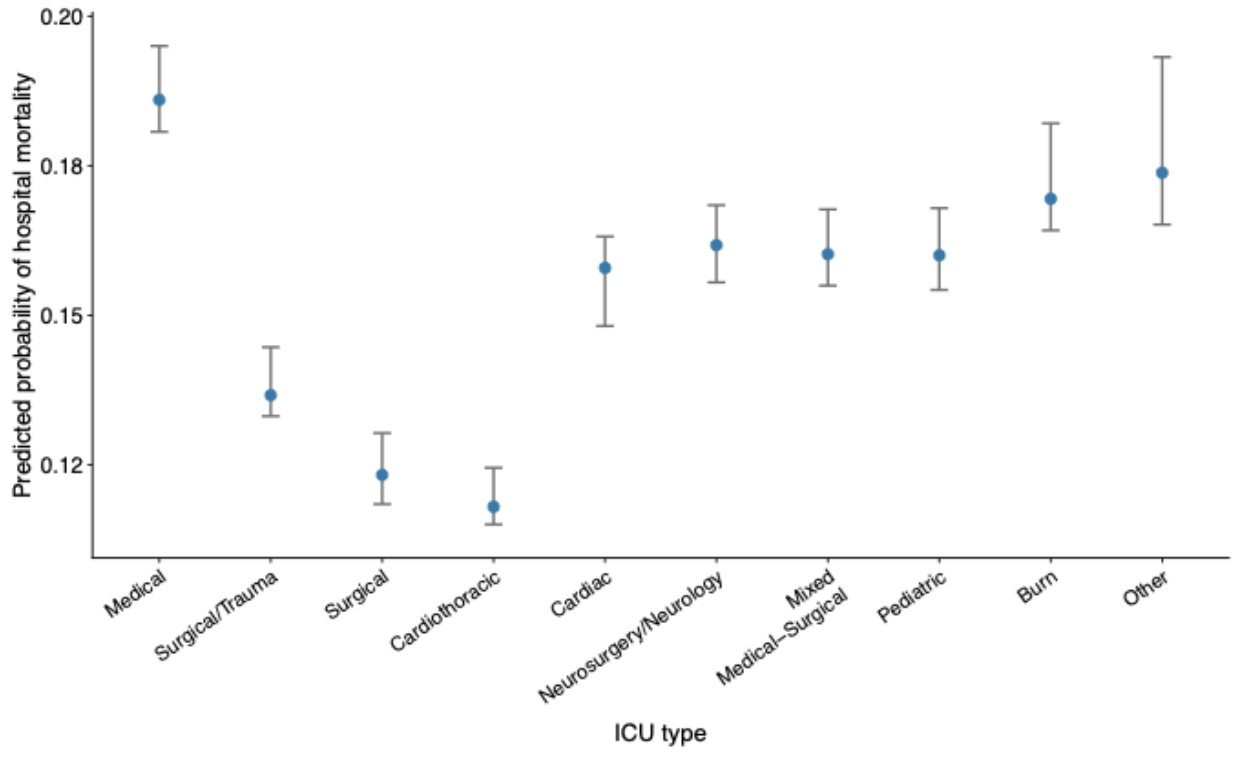

#### Figure S10. Partial Dependence Plot for ICU Pharmacist Coverage 1st 24 Hours in Imputed Dataset (N=28795)

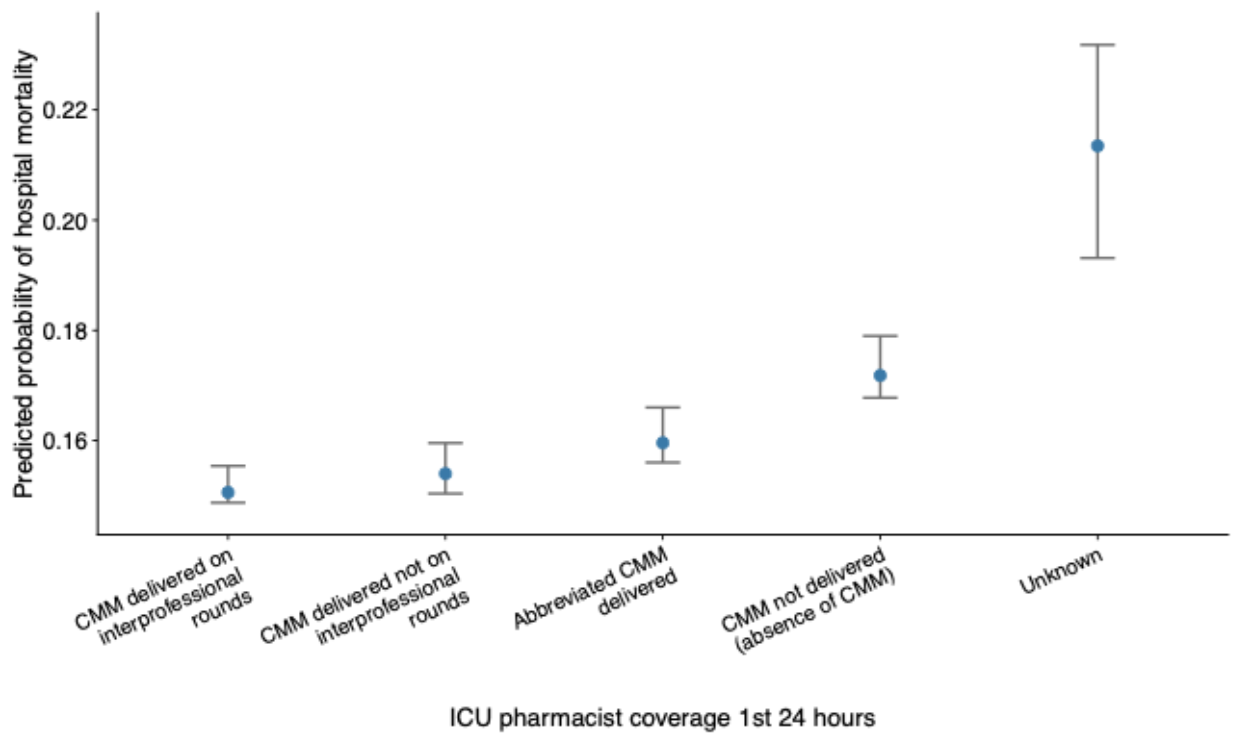

CMM: Comprehensive Medication Management

#### Figure S11. Partial Dependence Plot for Nurse-to-Patient Ratio in Imputed Dataset (N=28795)

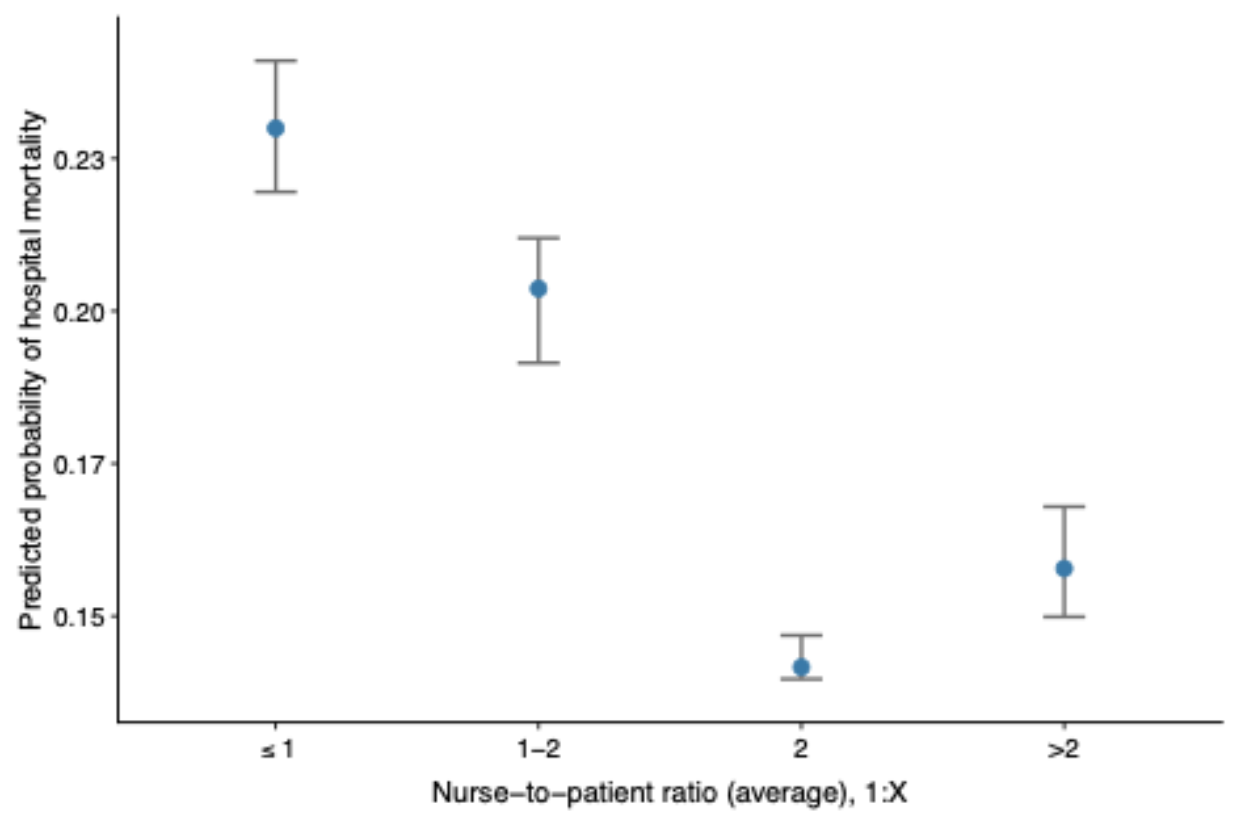

#### Figure S12. Partial Dependence Plot for Hospital Type in Imputed Dataset (N=28795)

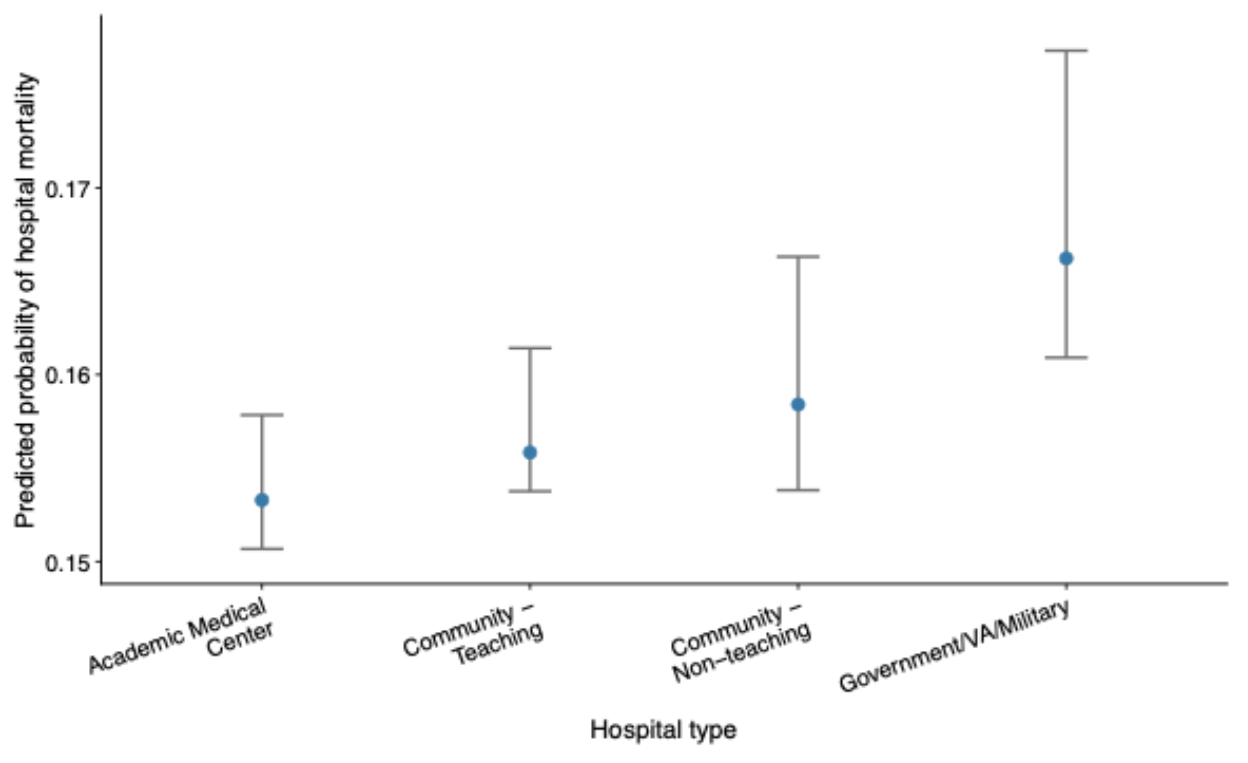

VA: Veteran’s Affairs

#### Figure S13. Partial Dependence Plot for Sex in Imputed Dataset (N=28795)

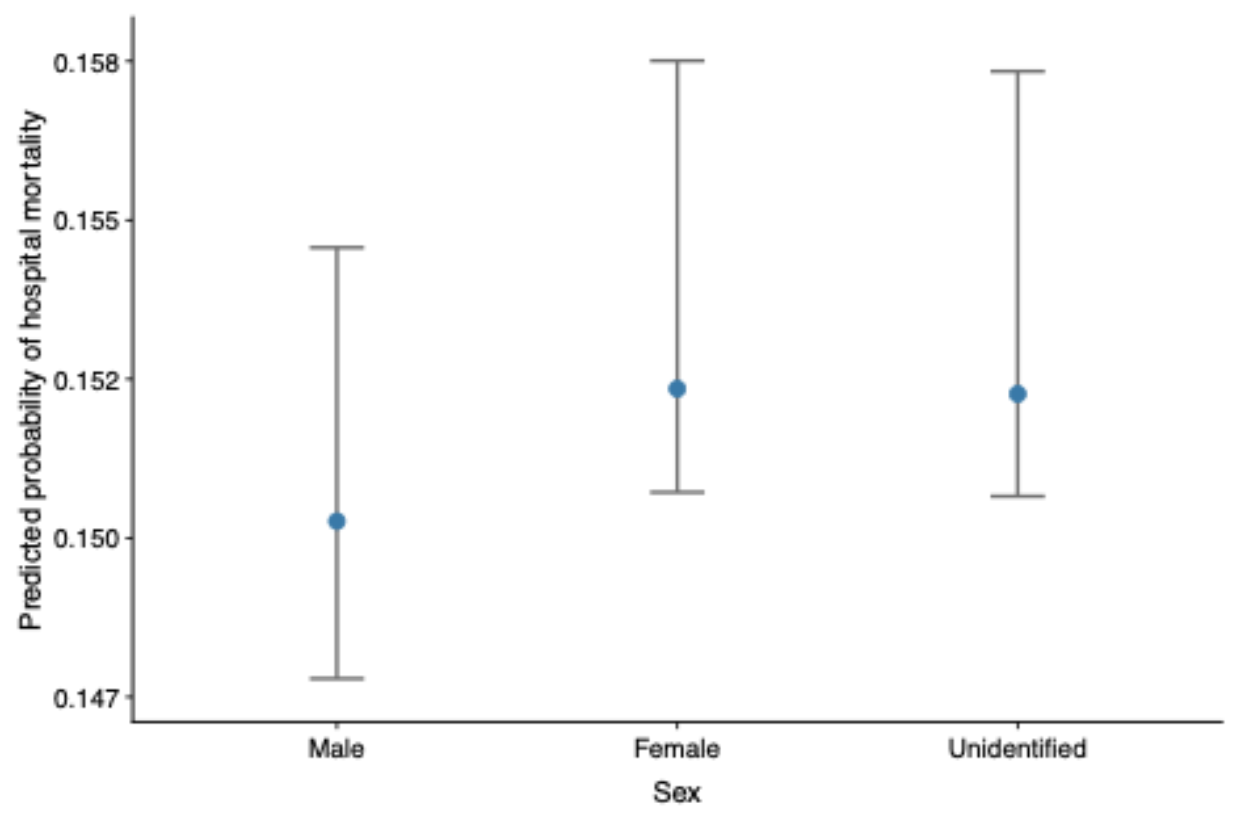

#### Figure S14. Partial Dependence Plot for Percent Days, Only Attending Physician in Imputed Dataset (N=28795)

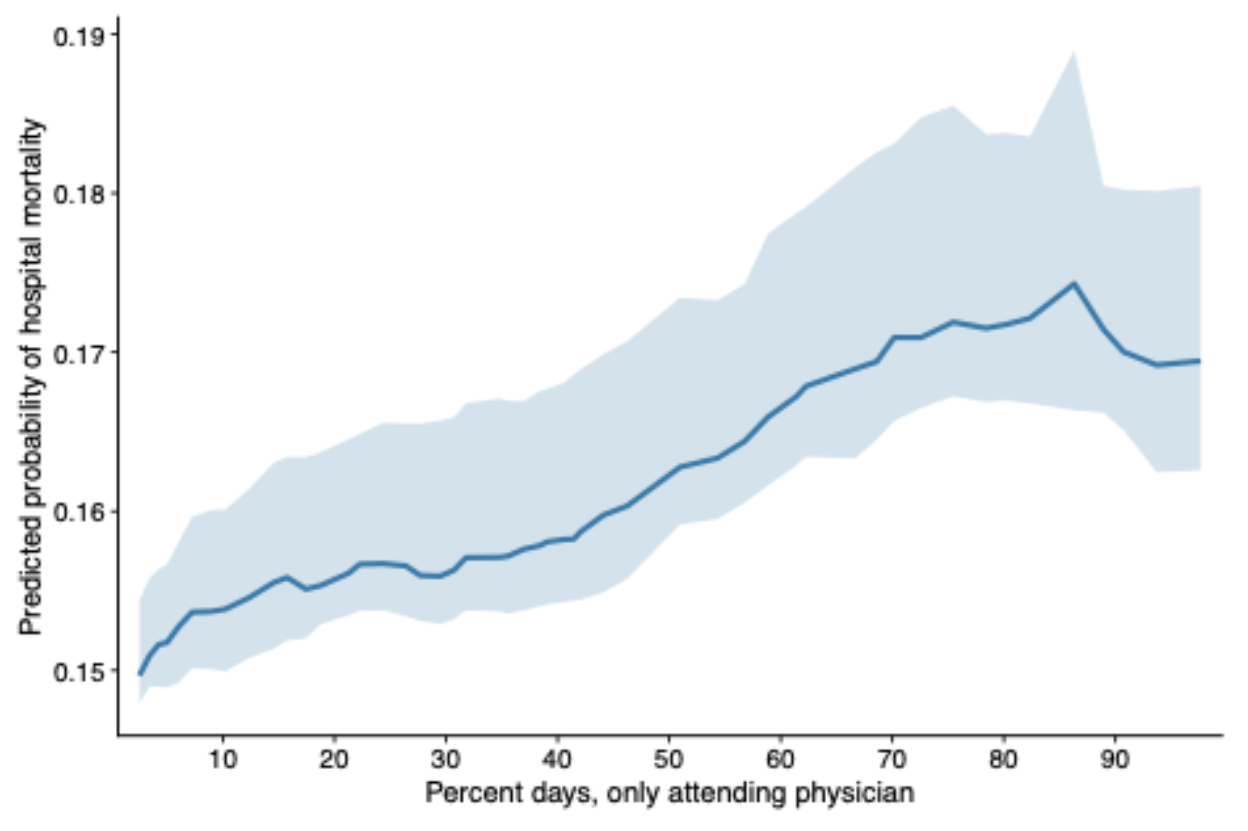

#### Figure S15. Partial Dependence Plot for Absence of CMM for at least 1 Day of ICU Stay in Imputed Dataset (N=28795)

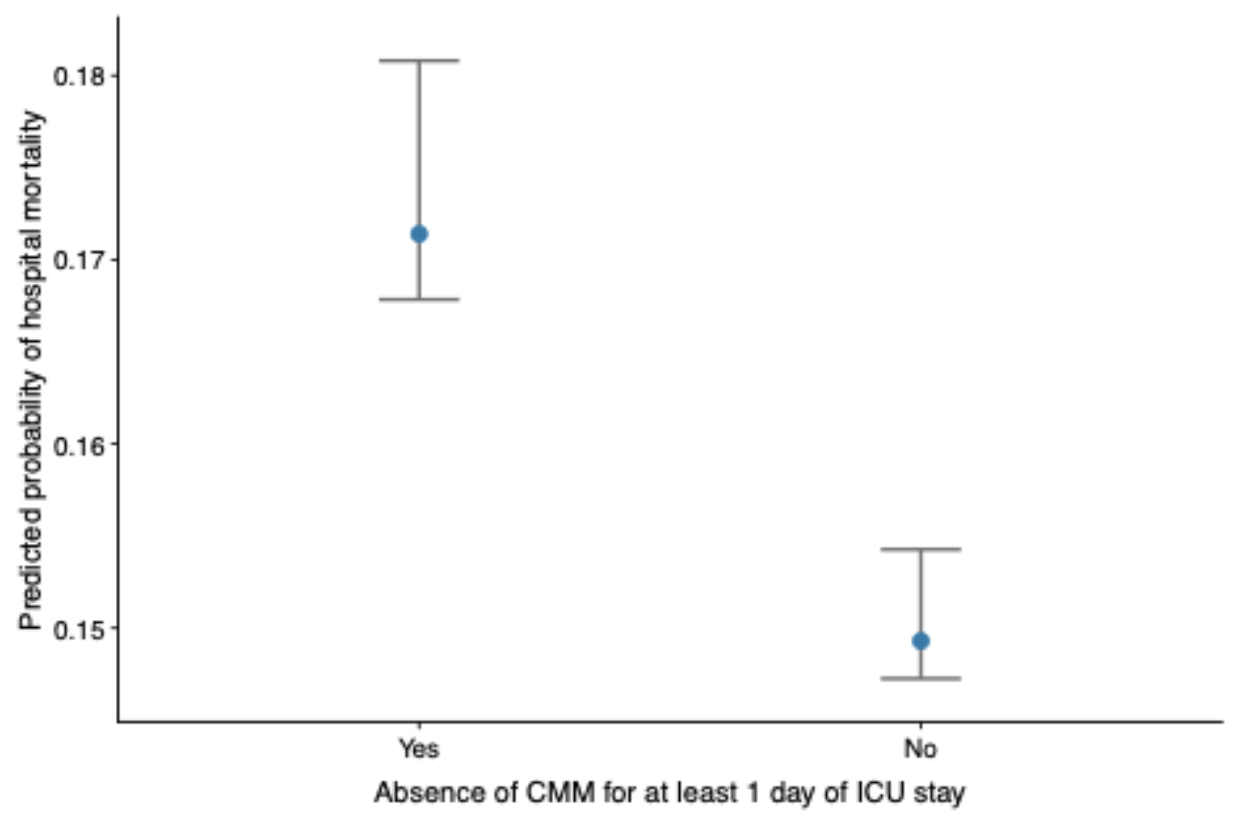

#### Figure S16. Partial Dependence Plot for Hospital CMS Star Rating in Imputed Dataset (N=28795)

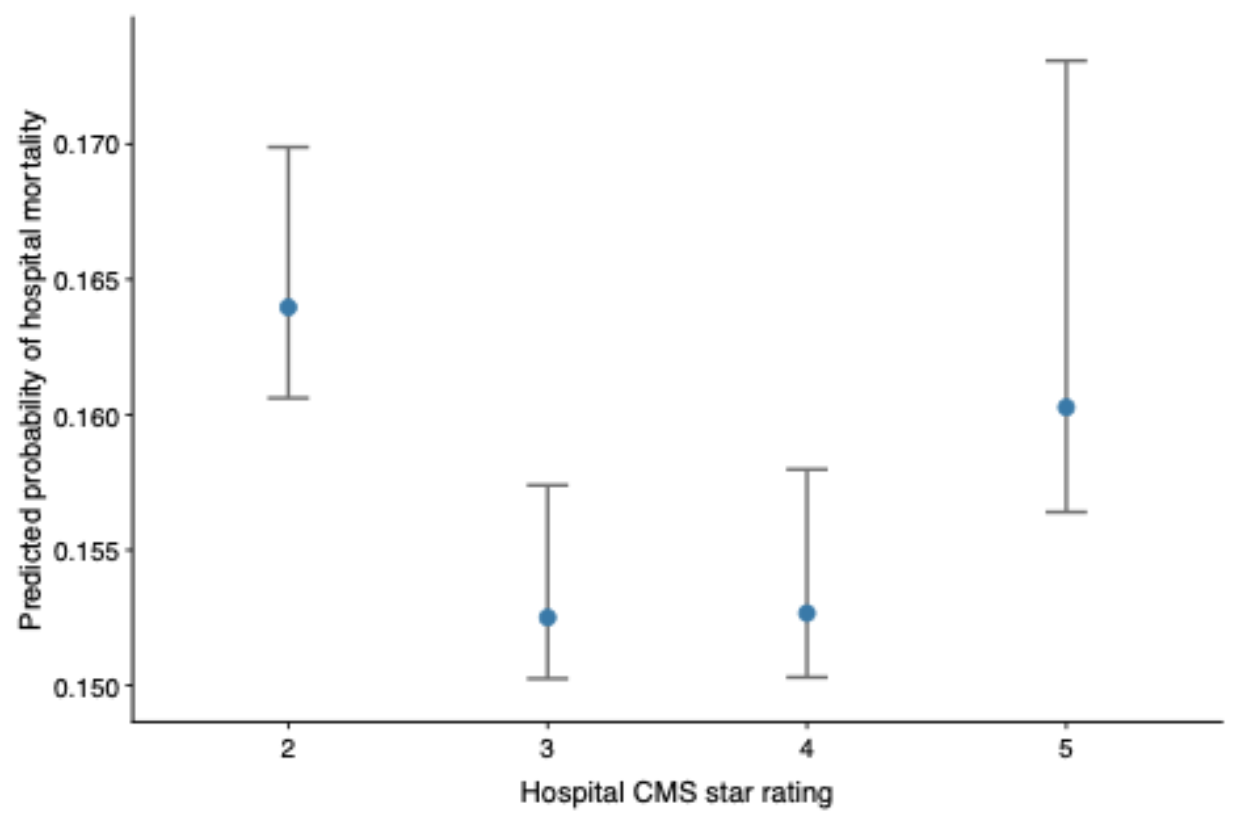

CMS Star Rating: Centers for Medicare & Medicaid Services rating scale 1-to-5 of quality and performance

### Sensitivity Analysis – Non-Imputed Cohort

#### Figure S17. Random Forest Feature Importance for non-Imputed Cohort

Random forest feature importance measured by mean decrease Gini. Higher values indicate greater contribution of the feature to classification performance.

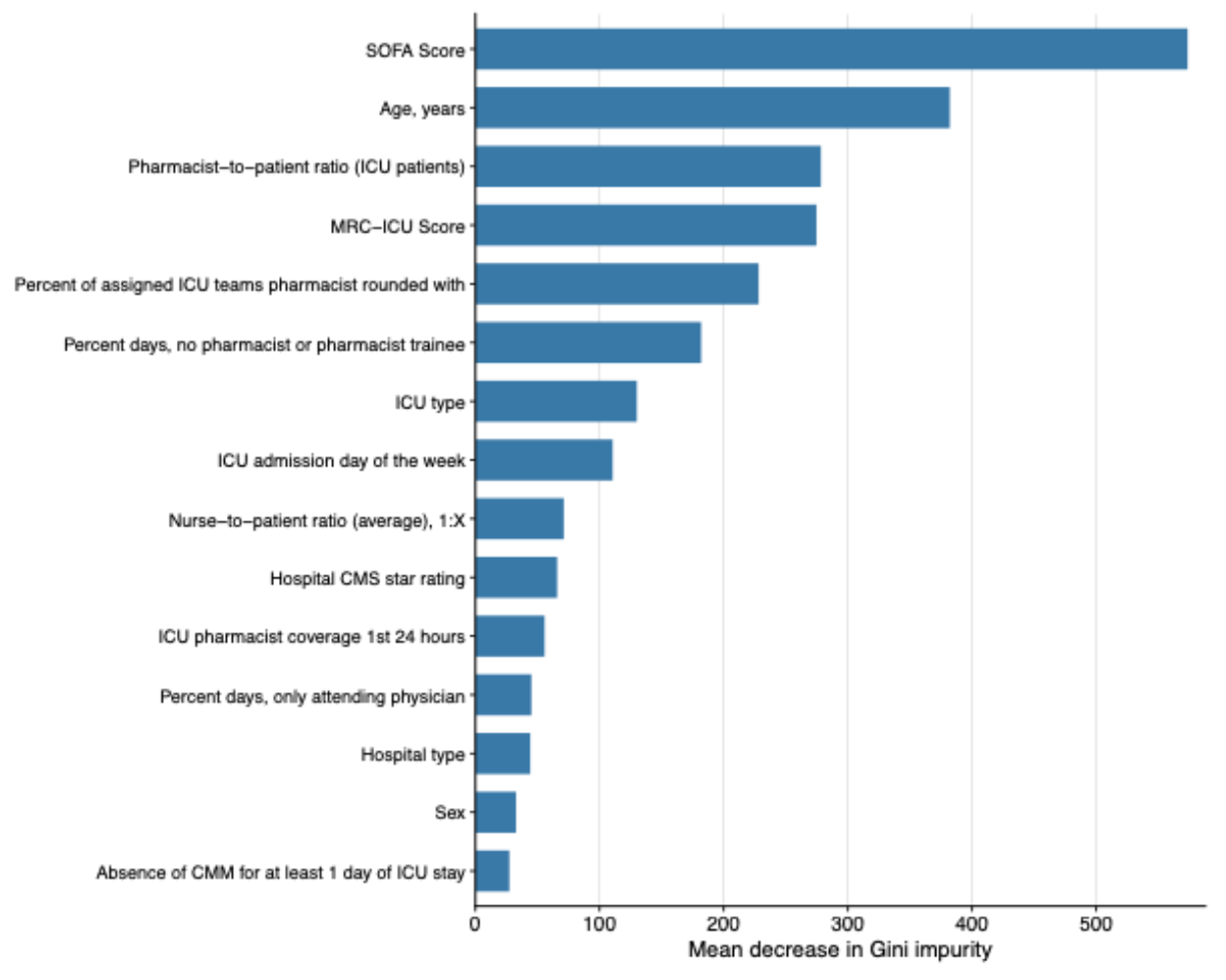

Figure S18. Partial Dependence Plot for SOFA Score in non-Imputed Dataset (N=25069)

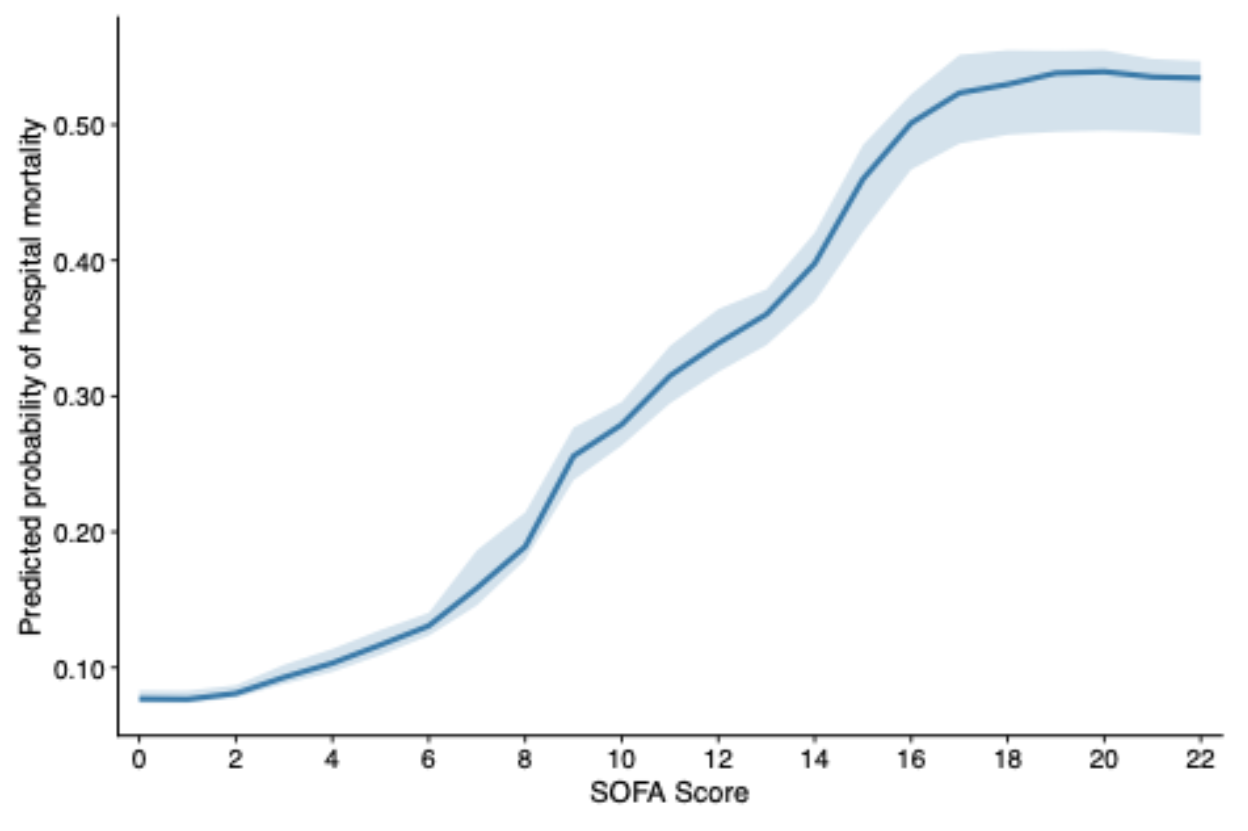

Figure S19. Partial Dependence Plot for Age in non-Imputed Dataset (N=25069)

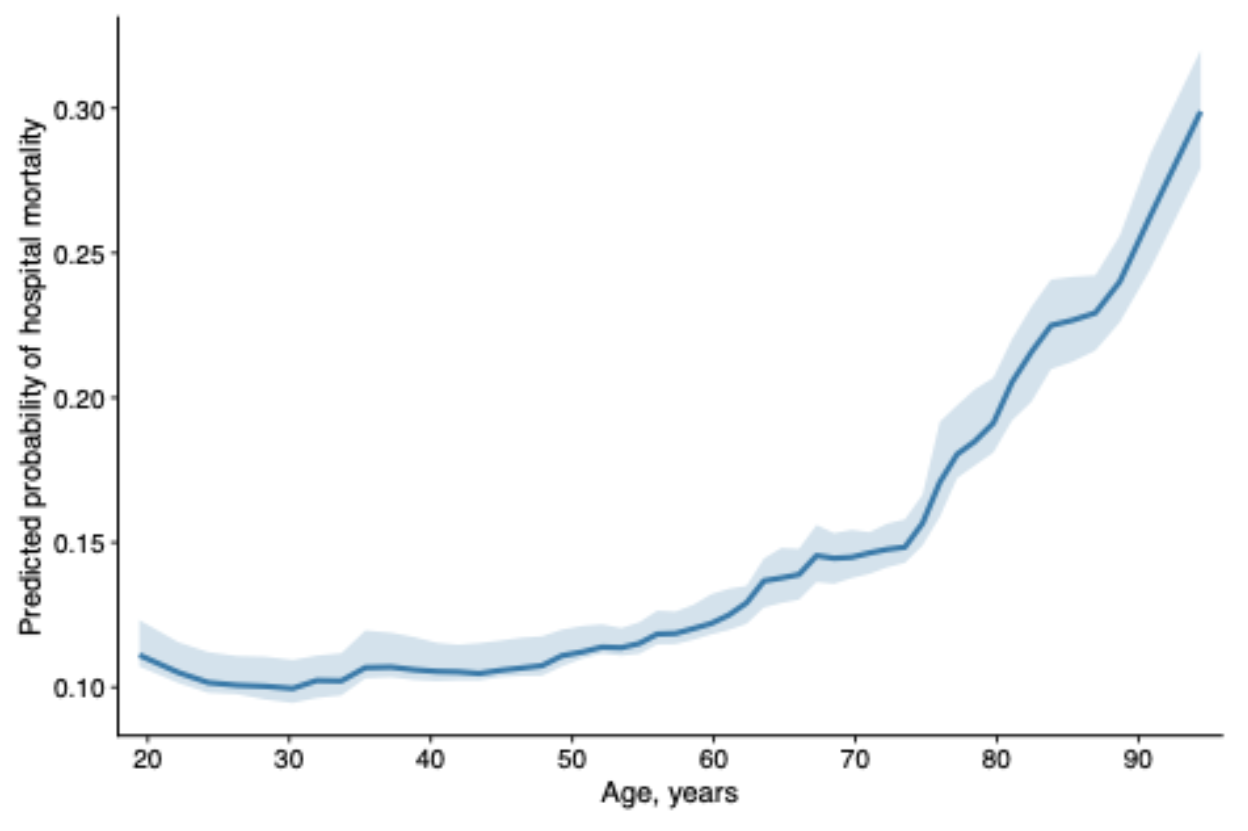

#### Figure S20. Partial Dependence Plot for Pharmacist-to-patient ratio in non-Imputed Dataset (N=25069)

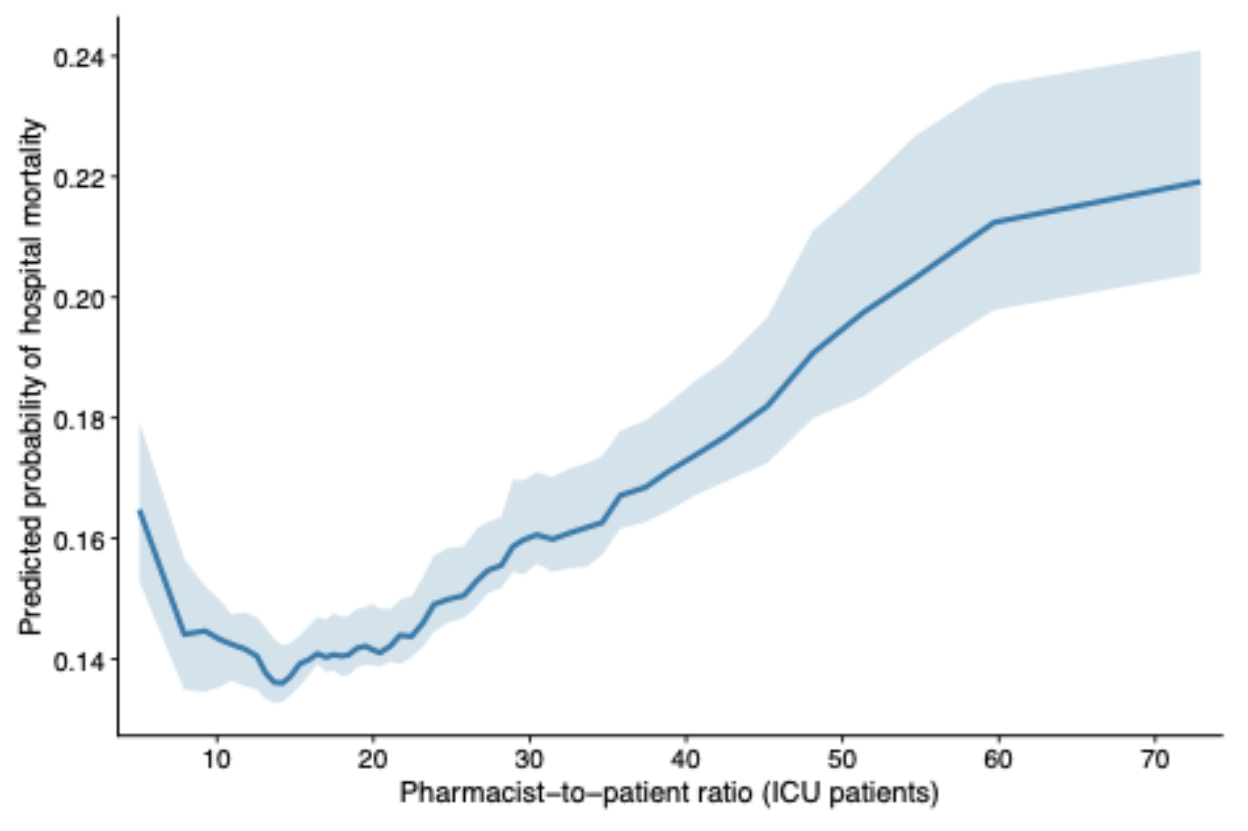

#### Figure S21. Partial Dependence Plot for MRC-ICU Score in non-Imputed Dataset (N=25069)

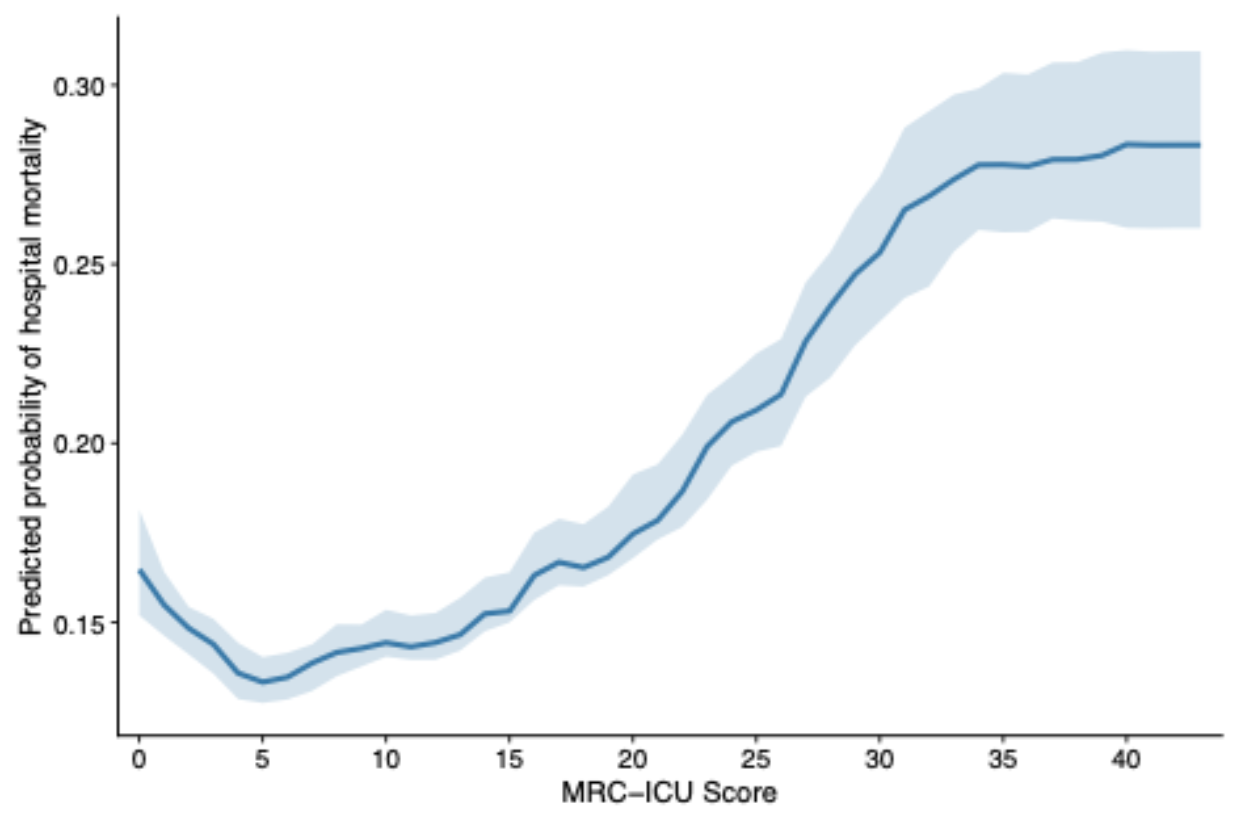

#### Figure S22. Partial Dependence Plot for Percent of Assigned ICU Teams Pharmacist Rounded With in non-Imputed Dataset (N=25069)

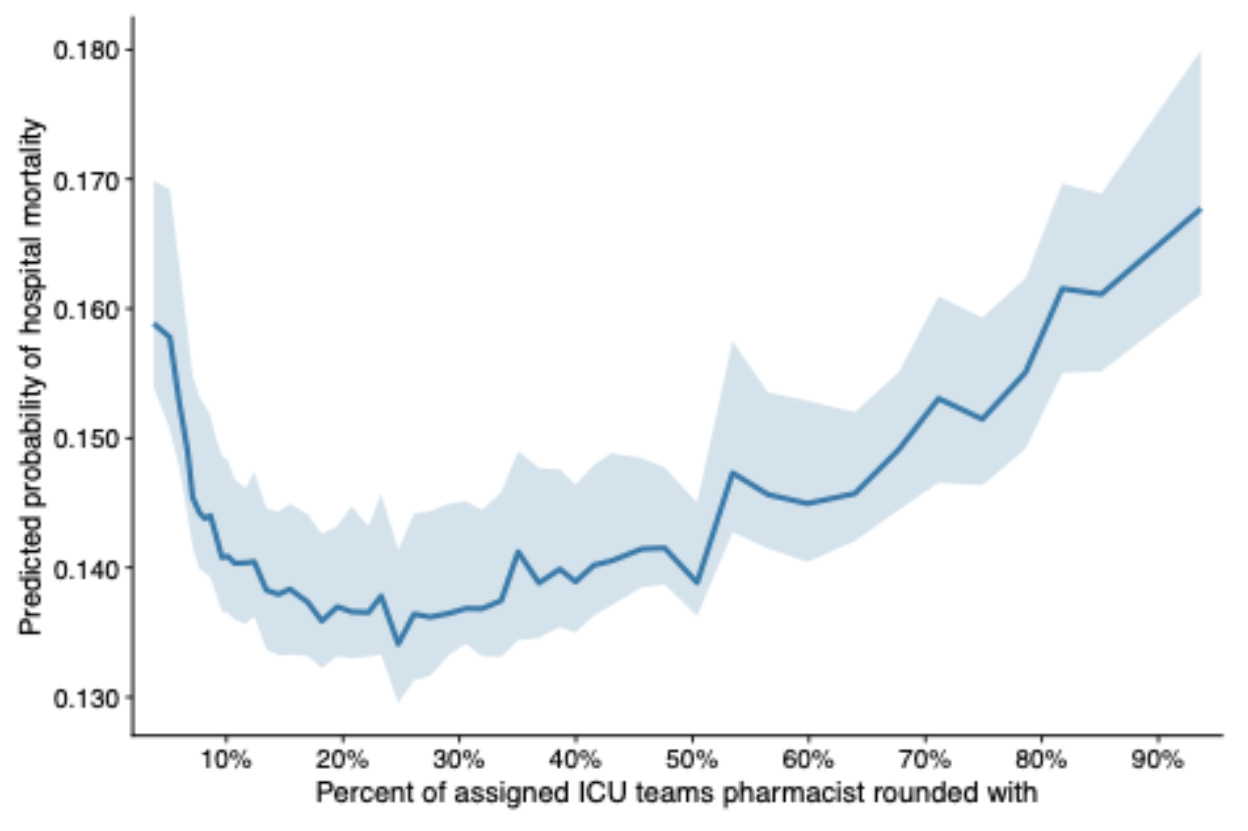

#### Figure S23. Partial Dependence Plot for ICU Admission Day of the Week in non-Imputed Dataset (N=25069)

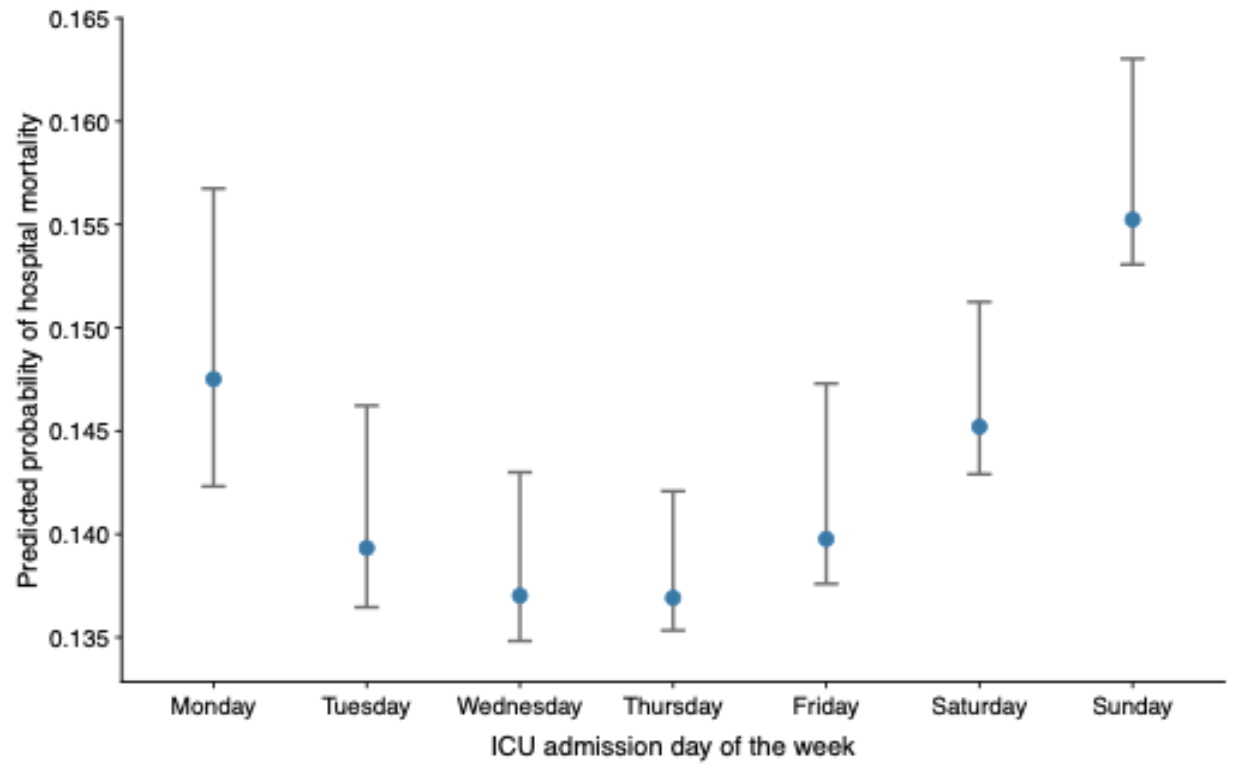

#### Figure S24. Partial Dependence Plot for Percent Days, No Pharmacist or Trainee in non-Imputed Dataset (N=25069)

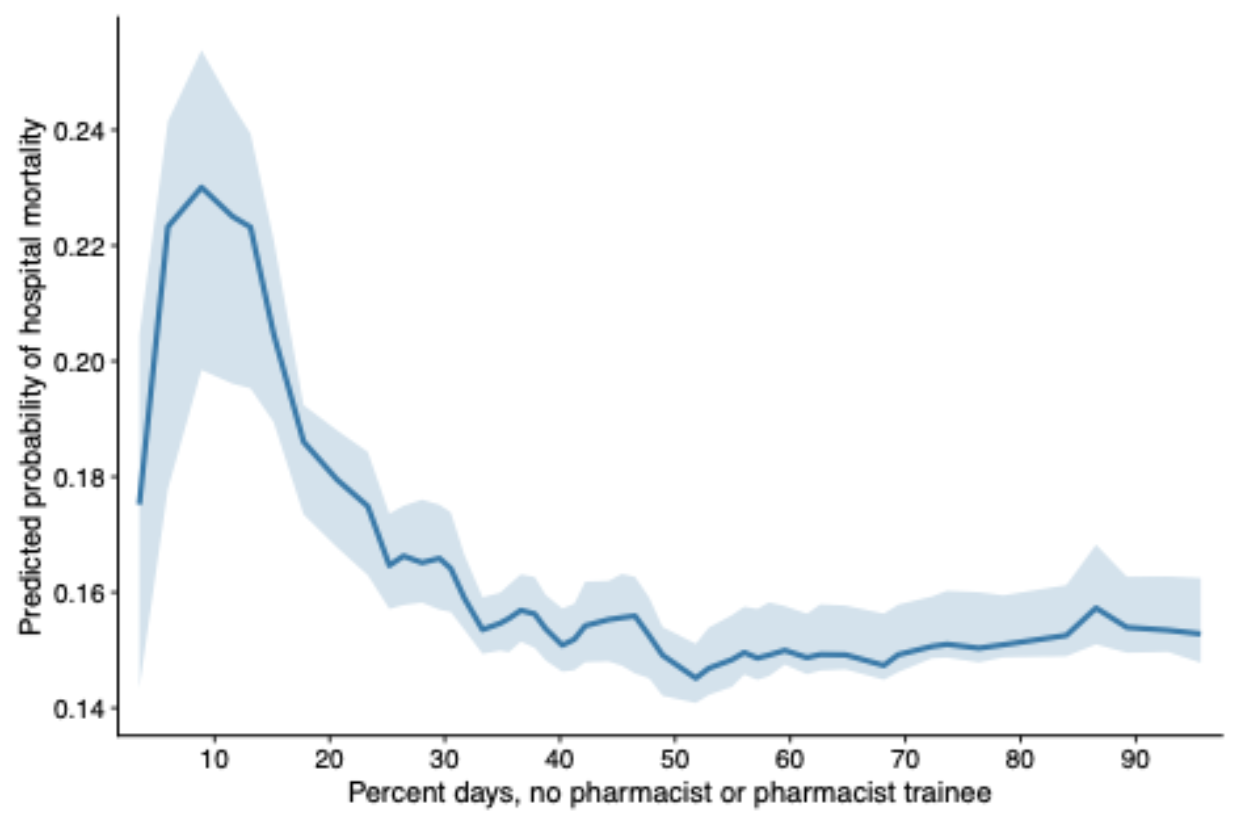

#### Figure S25. Partial Dependence Plot for ICU Type in non-Imputed Dataset (N=25069)

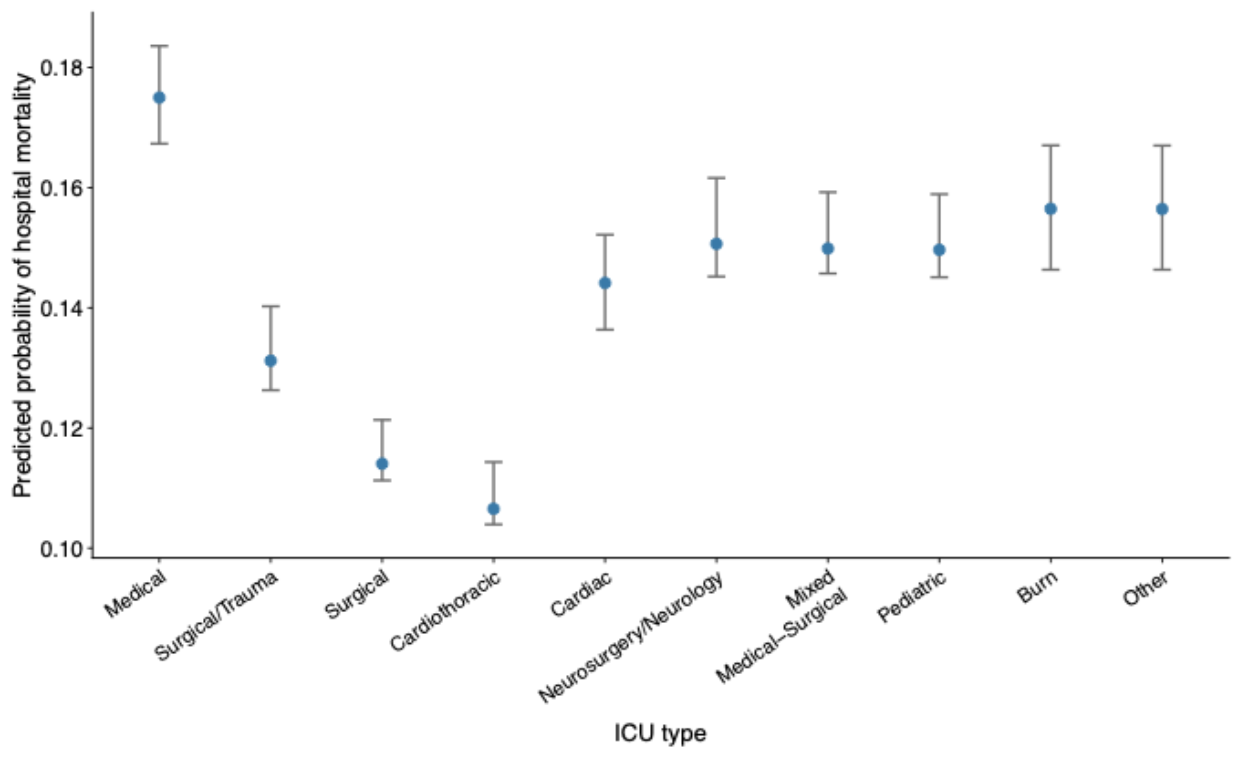

Figure S26. Partial Dependence Plot for ICU Pharmacist Coverage 1st 24 Hours in non-Imputed Dataset (N=25069)

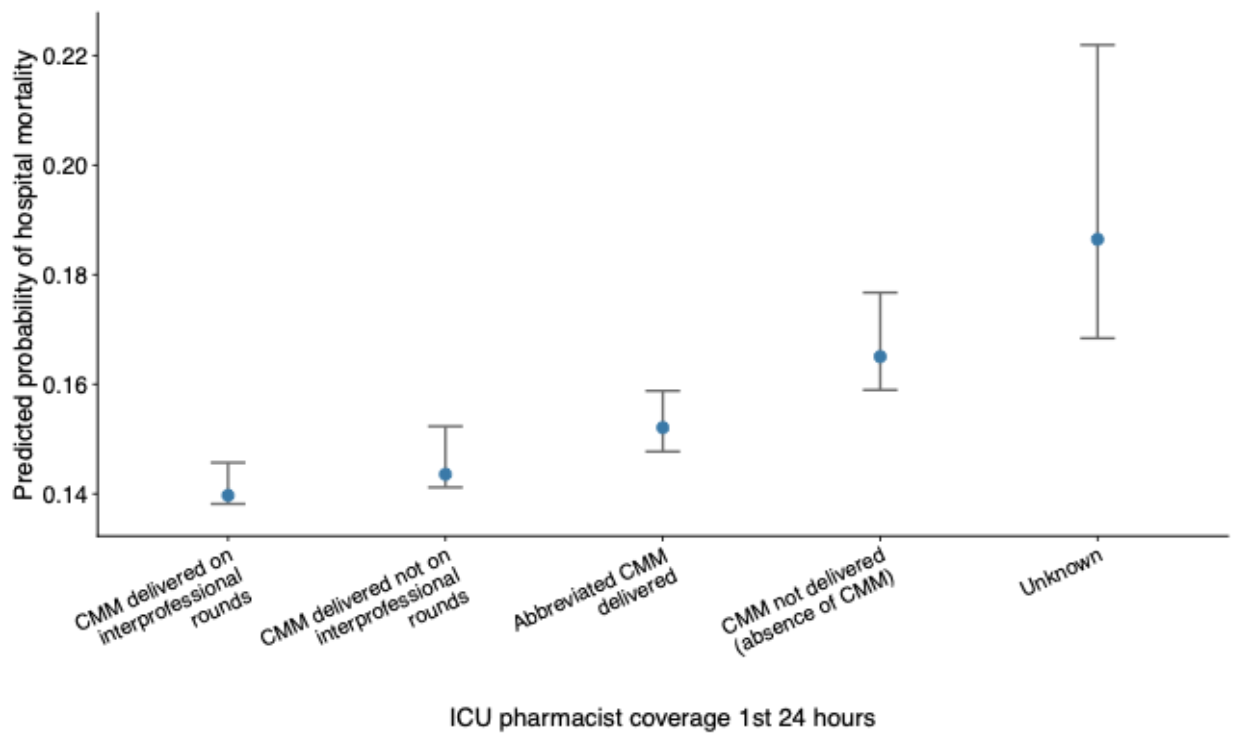

#### Figure S27. Partial Dependence Plot for Nurse-to-Patient Ratio in non-Imputed Dataset (N=25069)

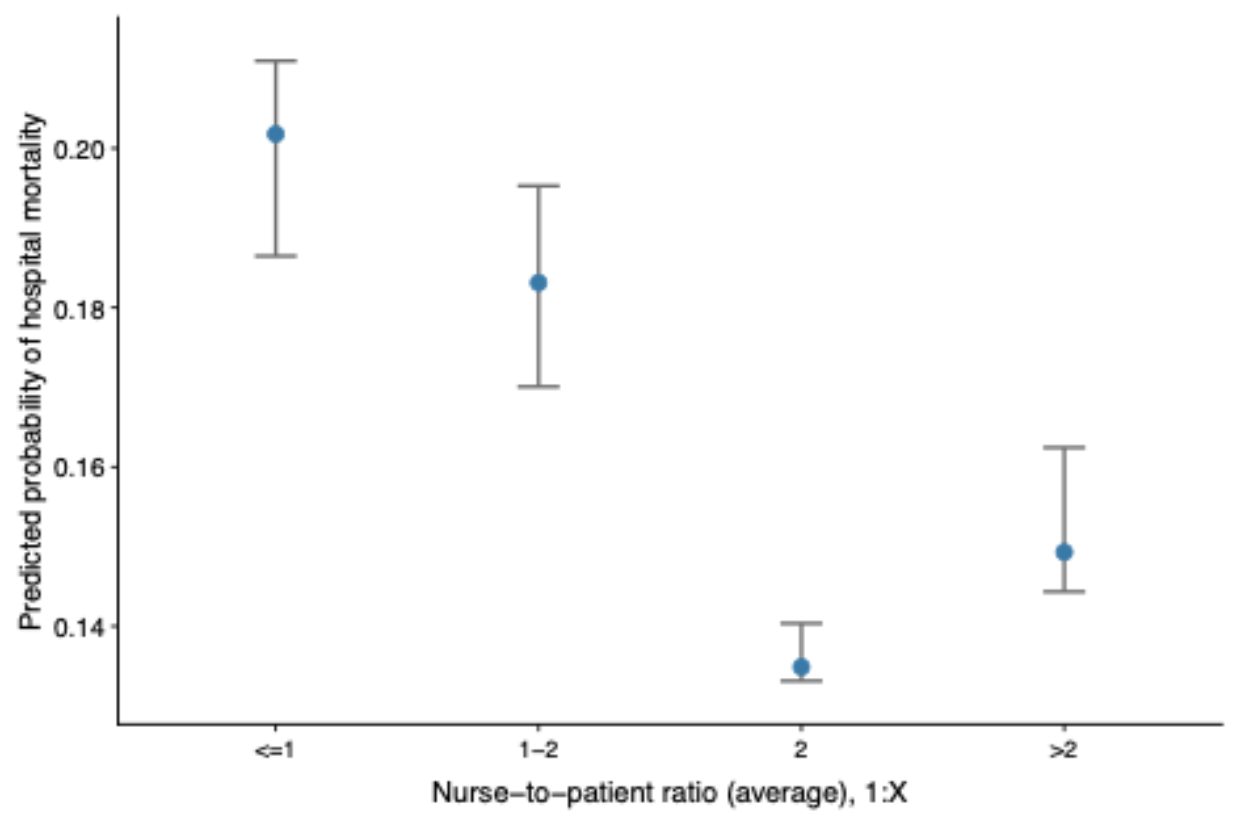

#### Figure S28. Partial Dependence Plot for Hospital Type in non-Imputed Dataset (N=25069)

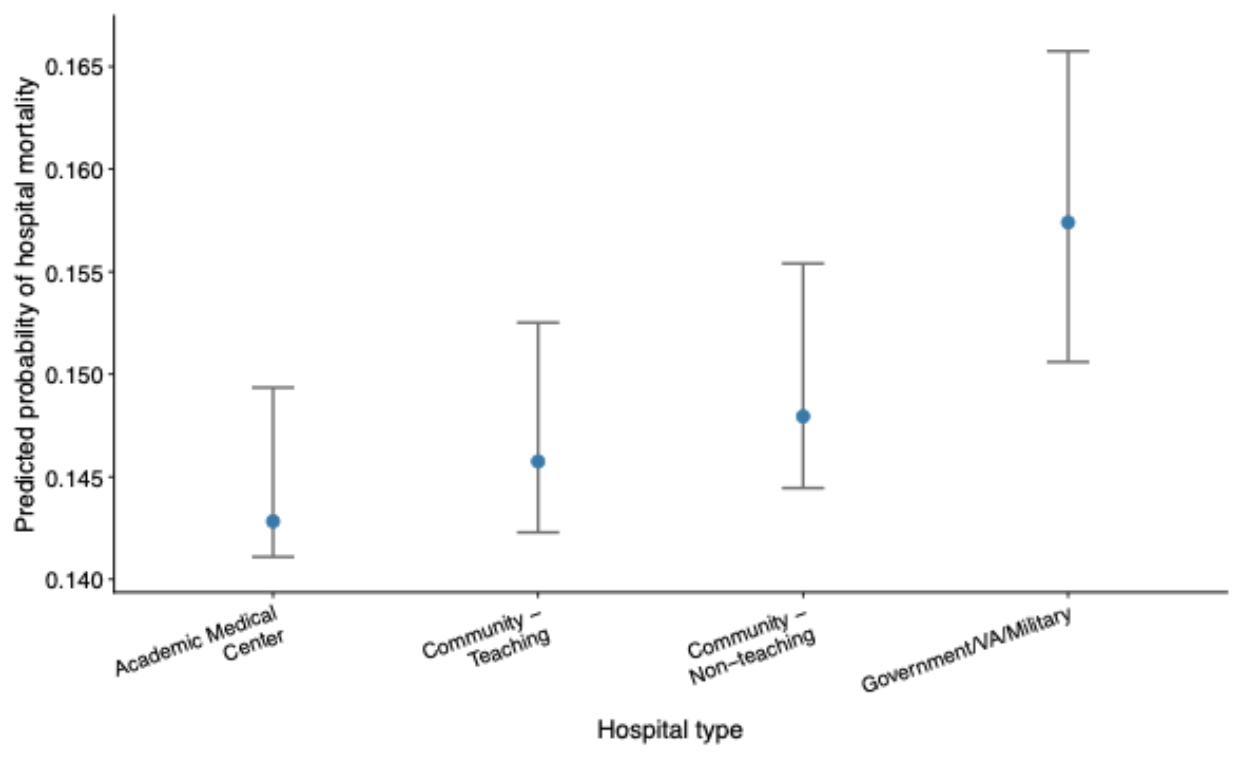

#### Figure S29. Partial Dependence Plot for Sex in non-Imputed Dataset (N=25069)

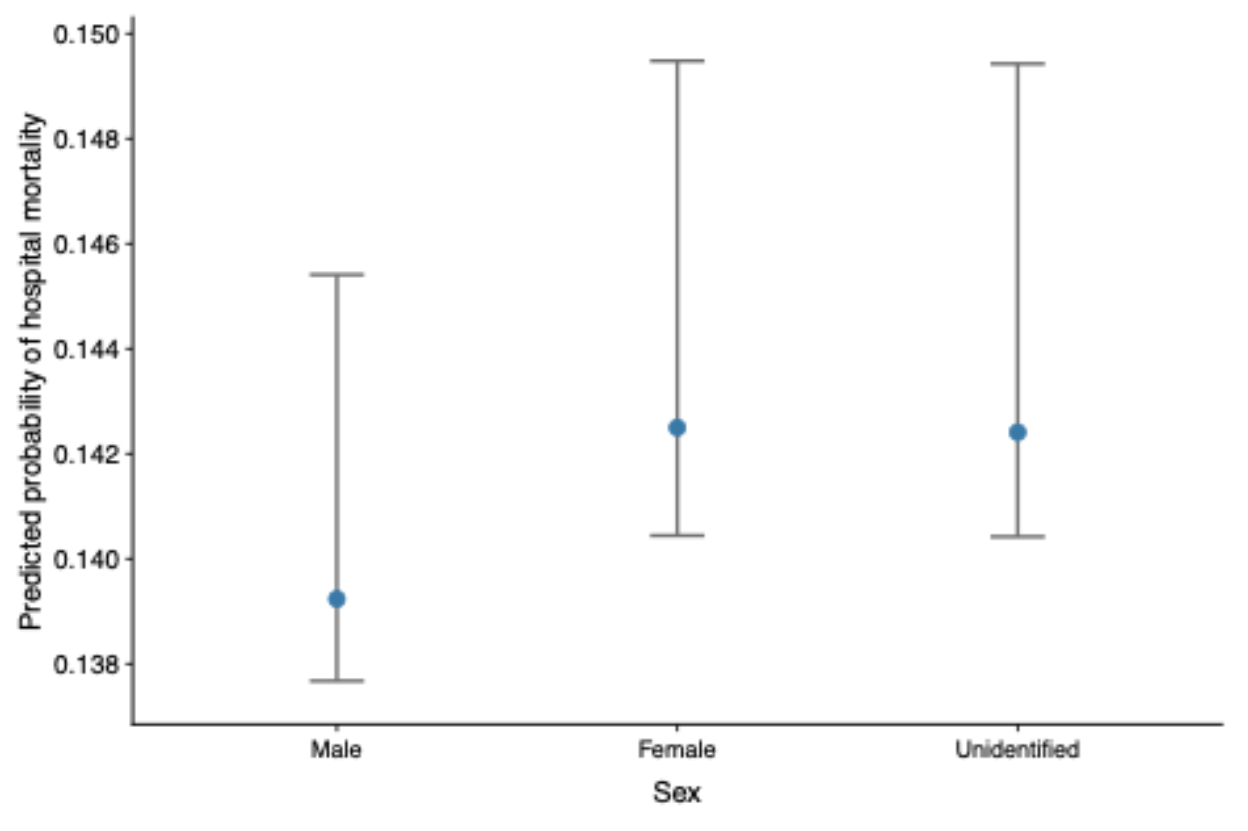

#### Figure S30. Partial Dependence Plot for Percent Days, Only Attending Physician in non-Imputed Dataset (N=25069)

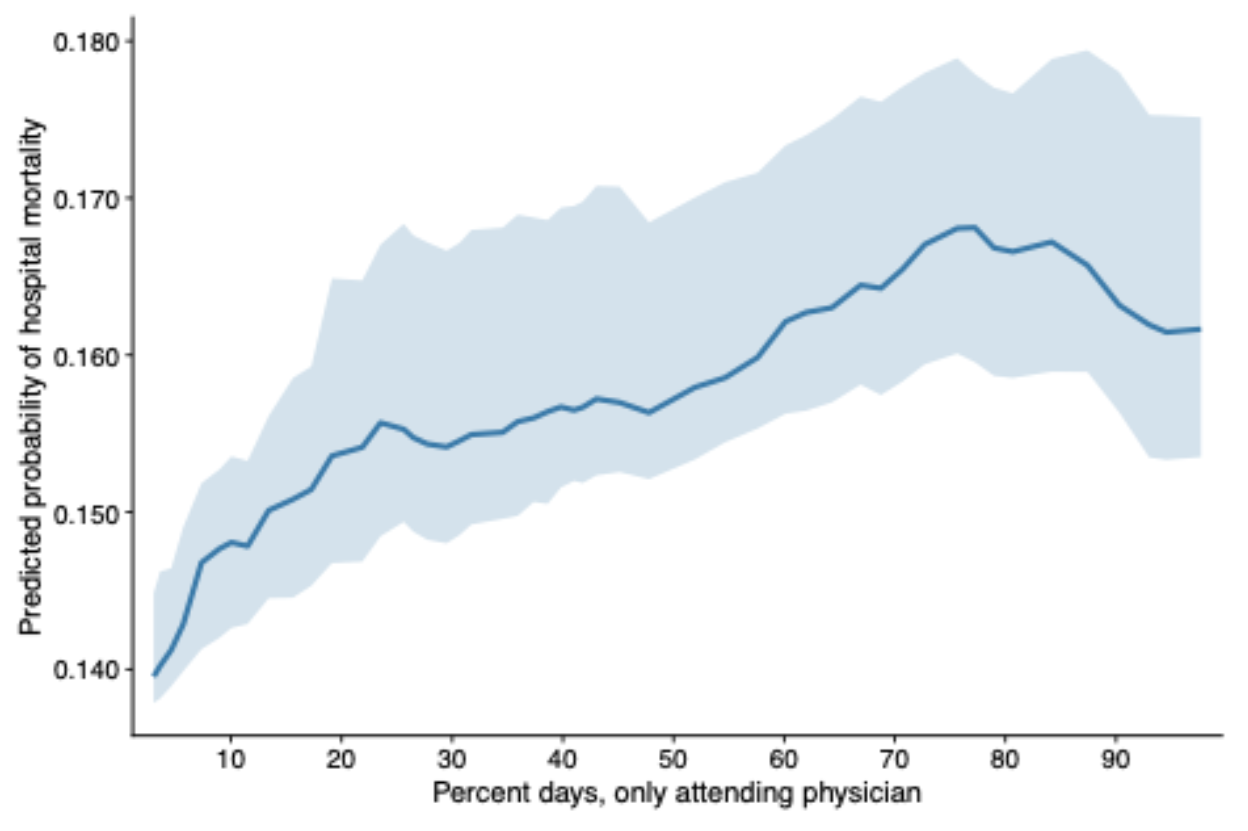

#### Figure S31. Partial Dependence Plot for Absence of CMM for at least 1 Day of ICU Stay in non-Imputed Dataset (N=25069)

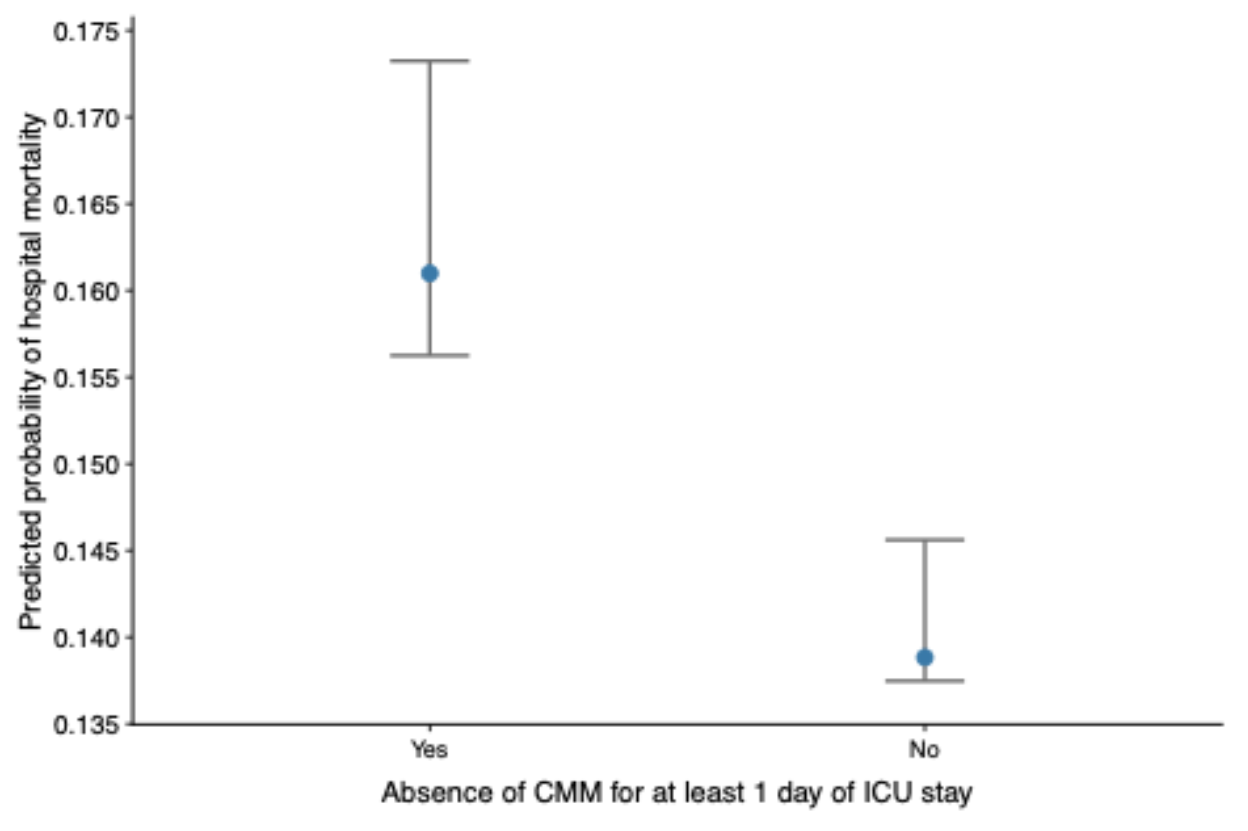

#### Figure S32. Partial Dependence Plot for Hospital CMS Star Rating in non-Imputed Dataset (N=25069)

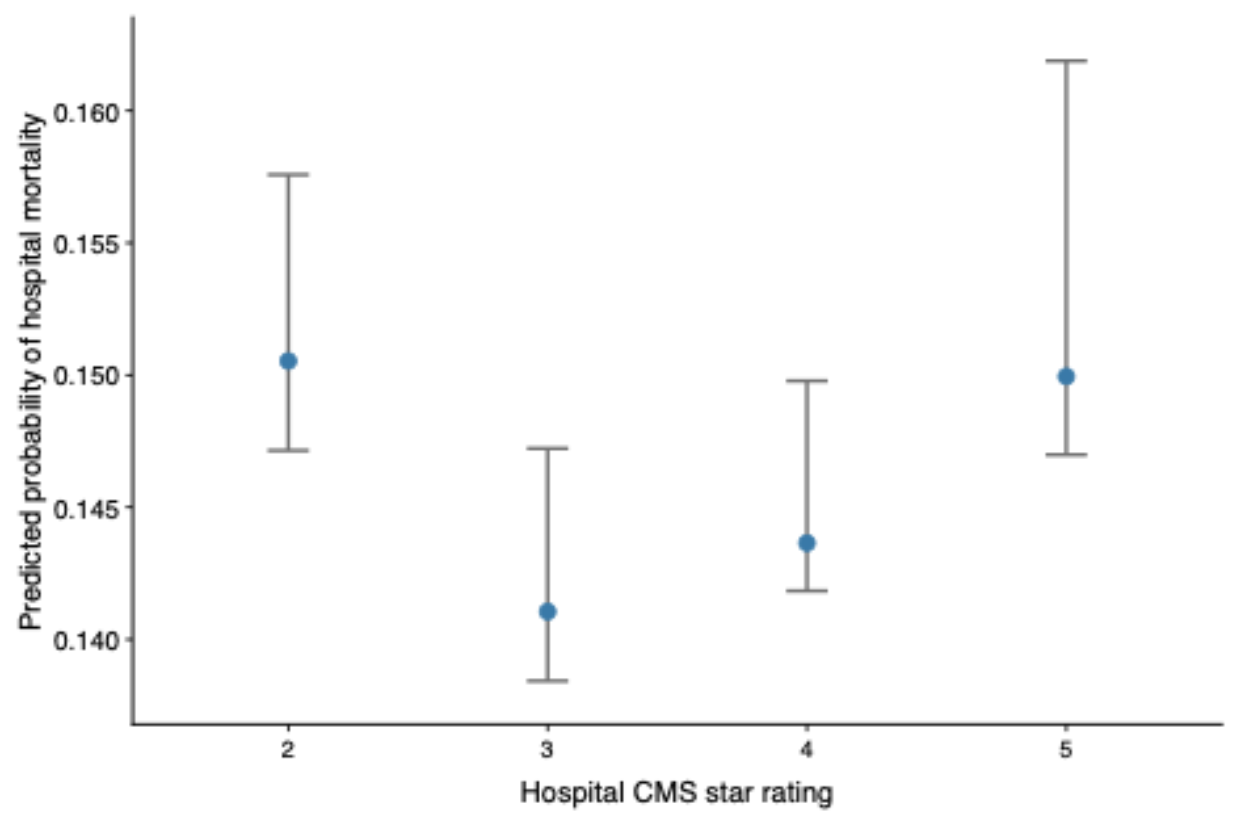

### Sensitivity Analysis – Medical ICU

#### Figure S33. Random forest feature importance measured by mean decrease Gini for medical ICU patients.

Higher values indicate greater contribution of the feature to classification performance.

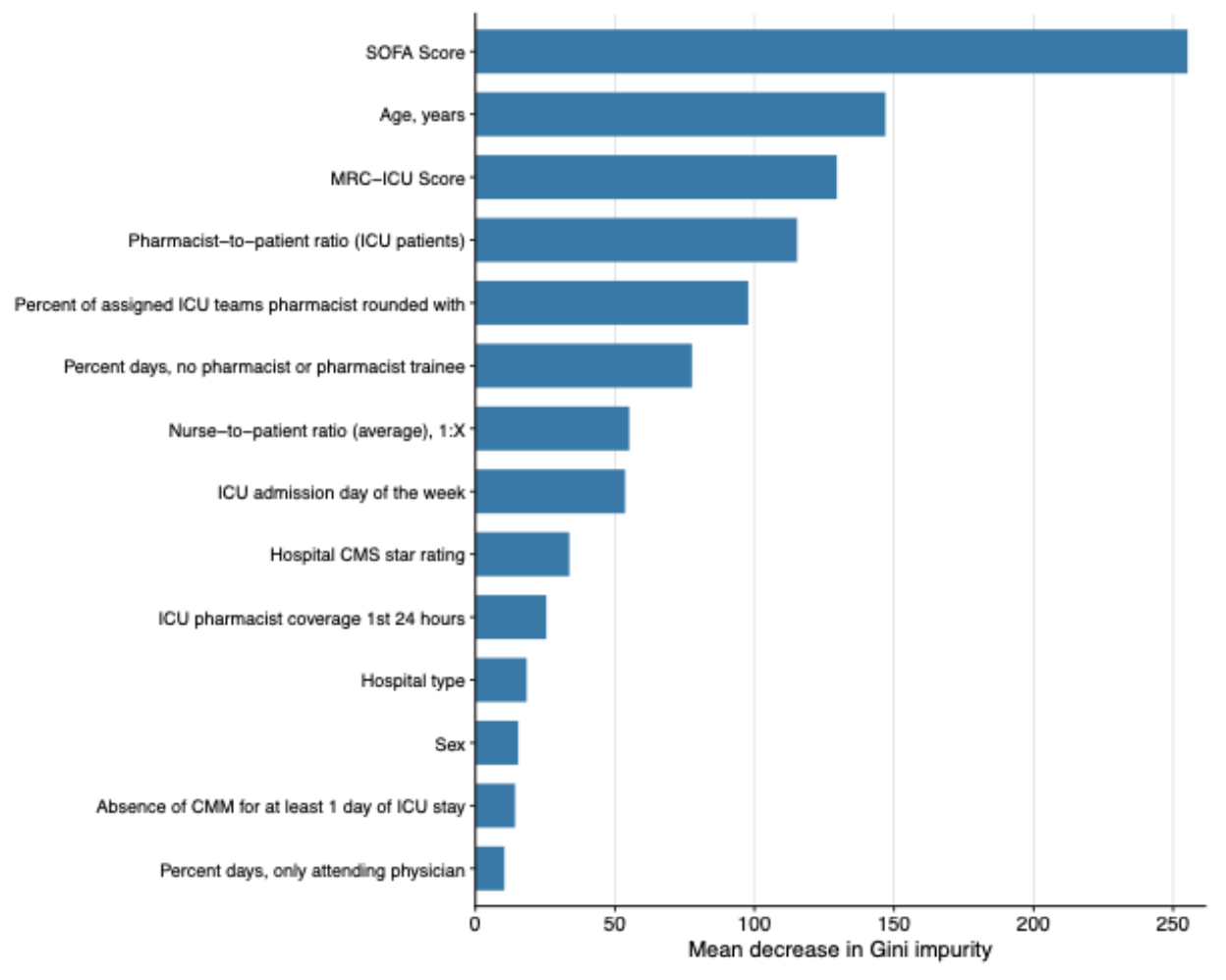

#### Figure S34. Partial Dependence Plot for SOFA Score in Medical ICU Dataset (N=8850)

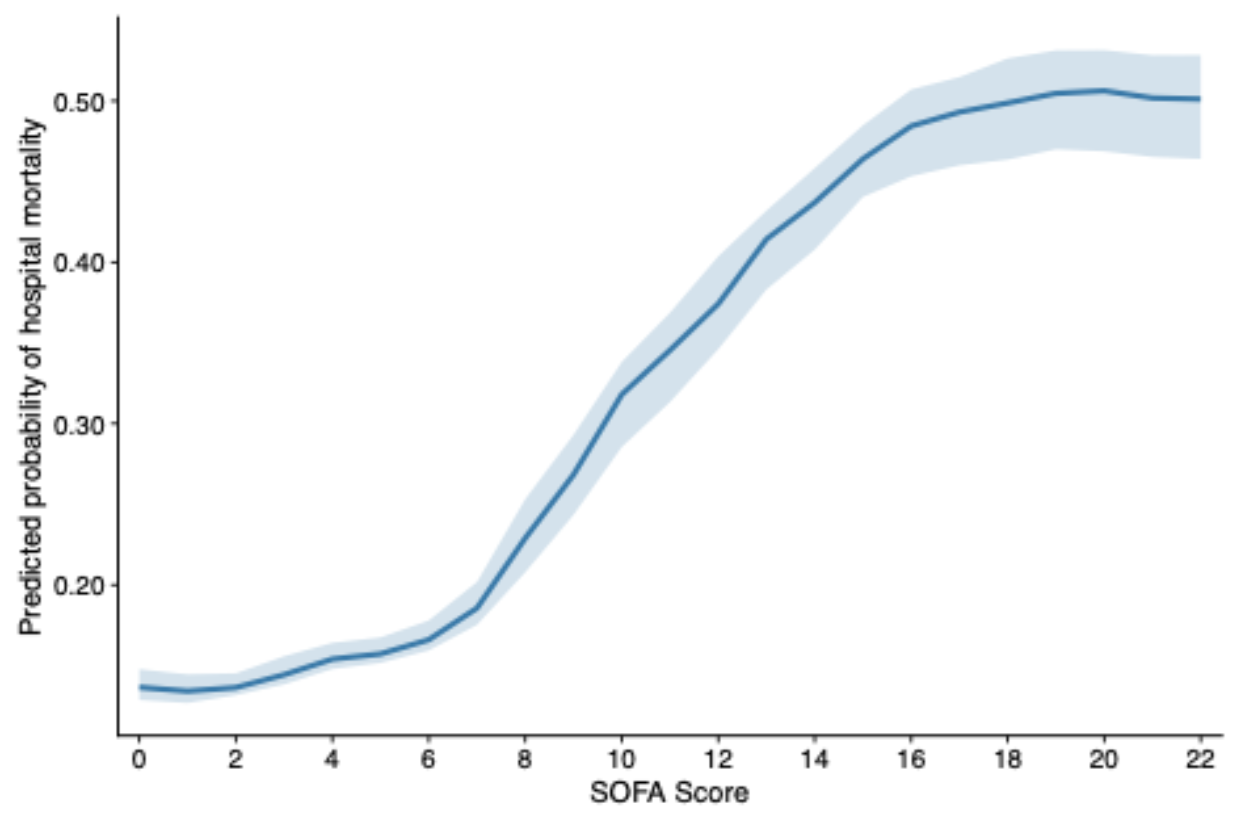

#### Figure S35. Partial Dependence Plot for Age in Medical ICU Dataset (N=8850)

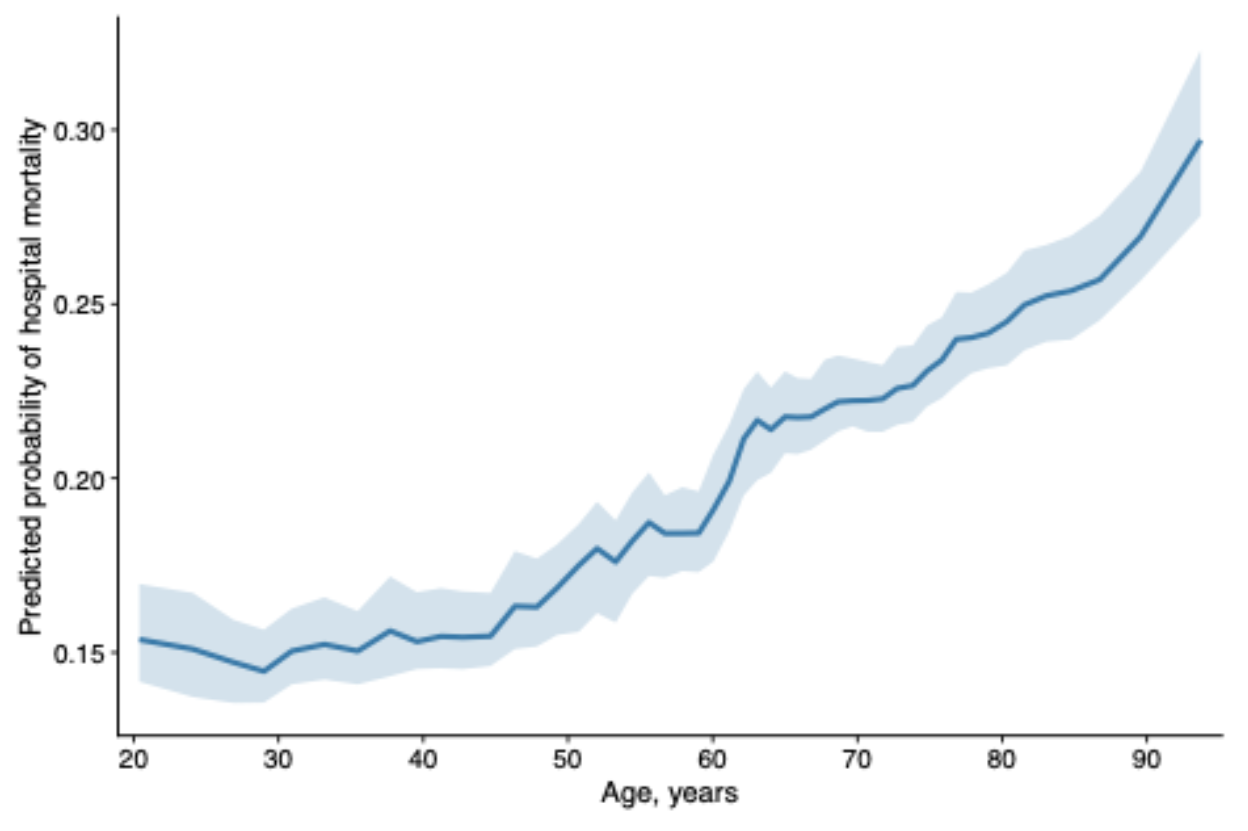

#### Figure S36. Partial Dependence Plot for Pharmacist-to-patient ratio in Medical ICU Dataset (N=8850)

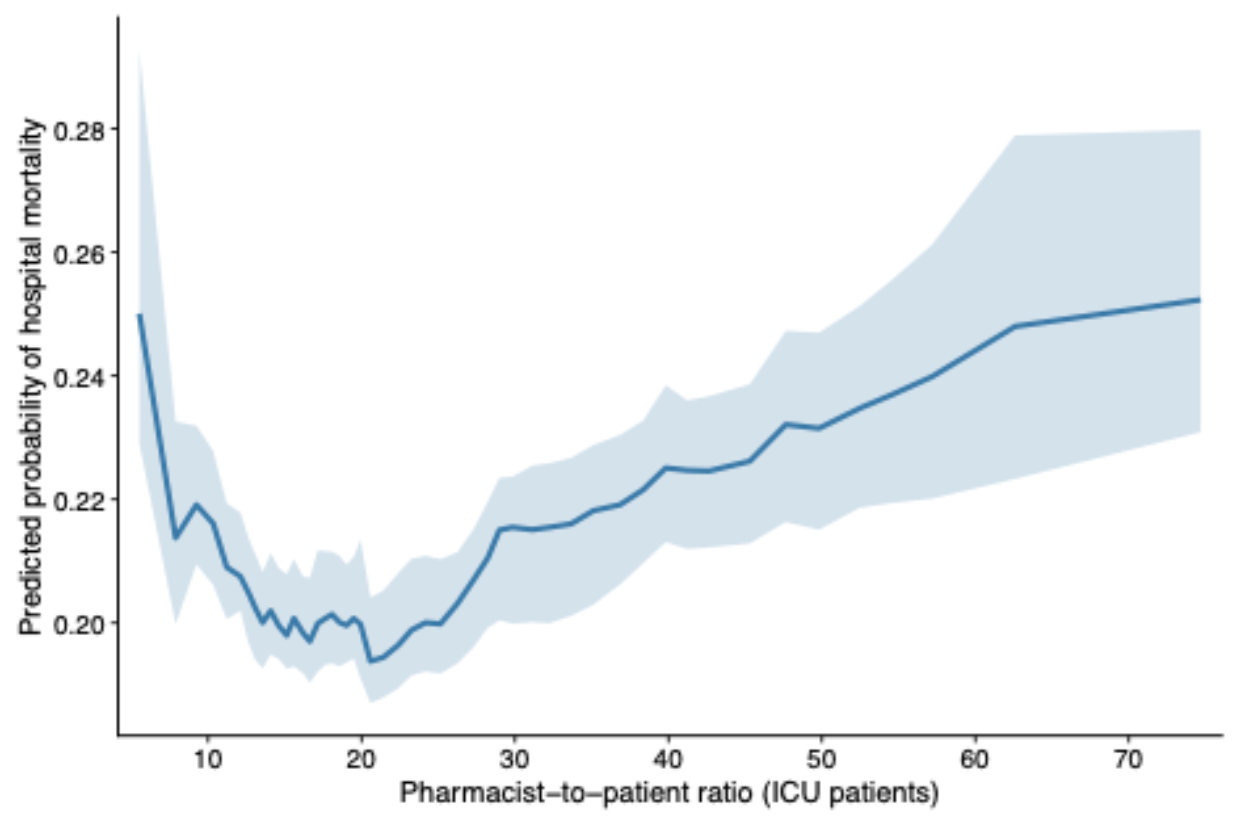

#### Figure S37. Partial Dependence Plot for MRC-ICU Score in Medical ICU Dataset (N=8850)

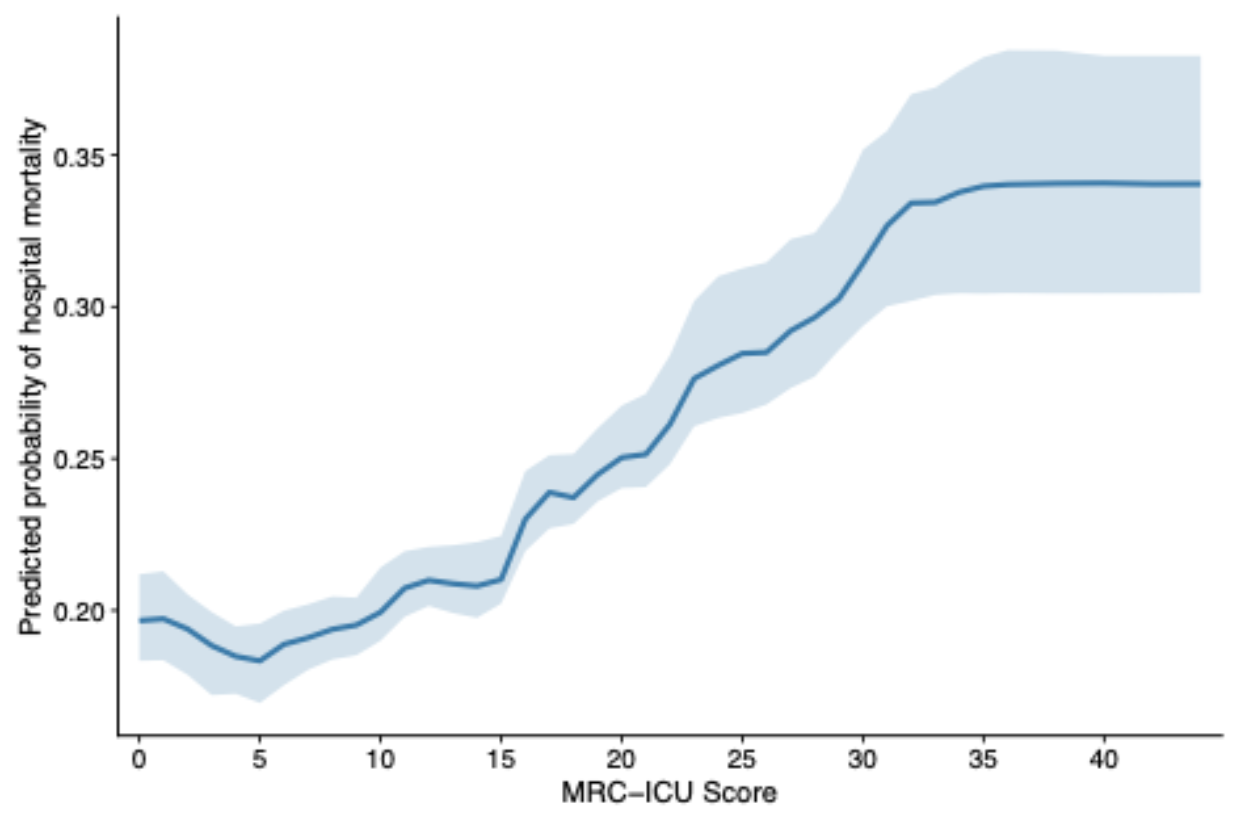

#### Figure S38. Partial Dependence Plot for Percent of Assigned ICU Teams Pharmacist Rounded With in Medical ICU Dataset (N=8850)

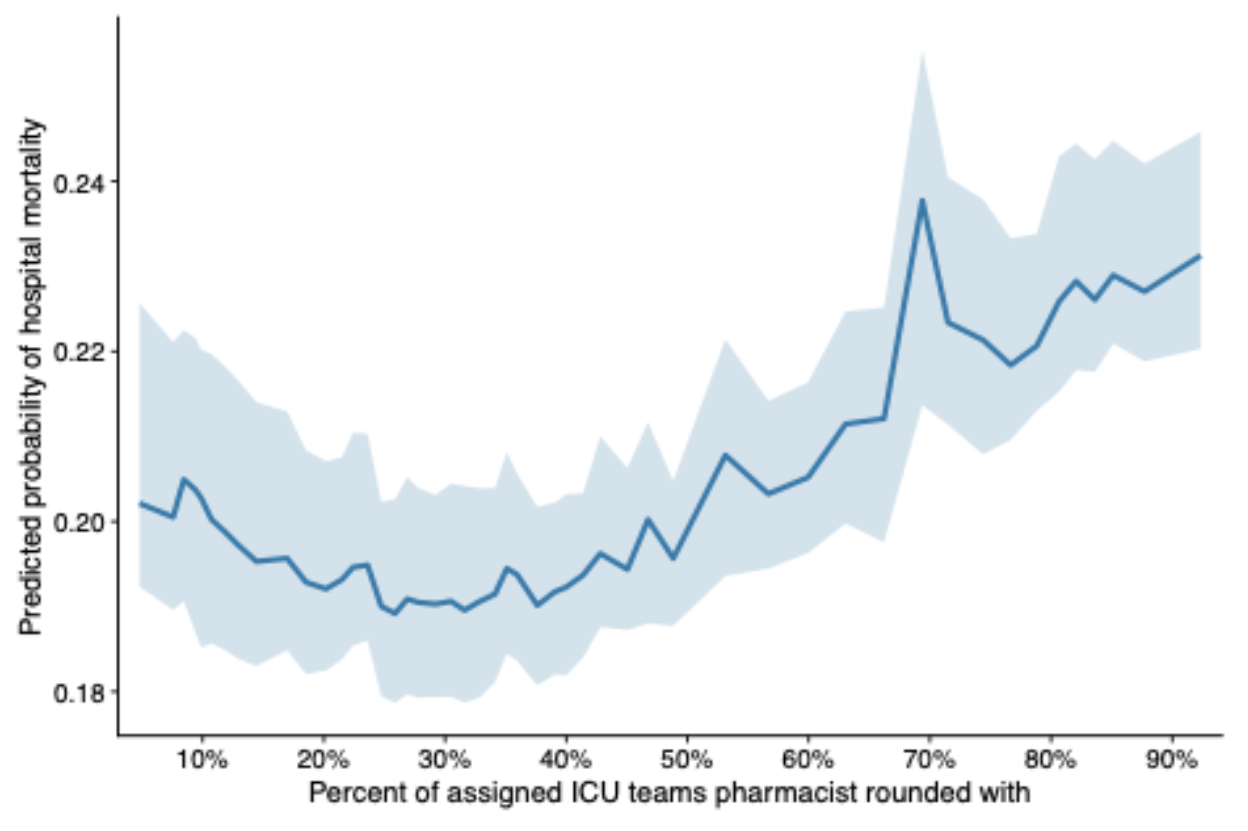

#### Figure S39. Partial Dependence Plot for ICU Admission Day of the Week in Medical ICU Dataset (N=8850)

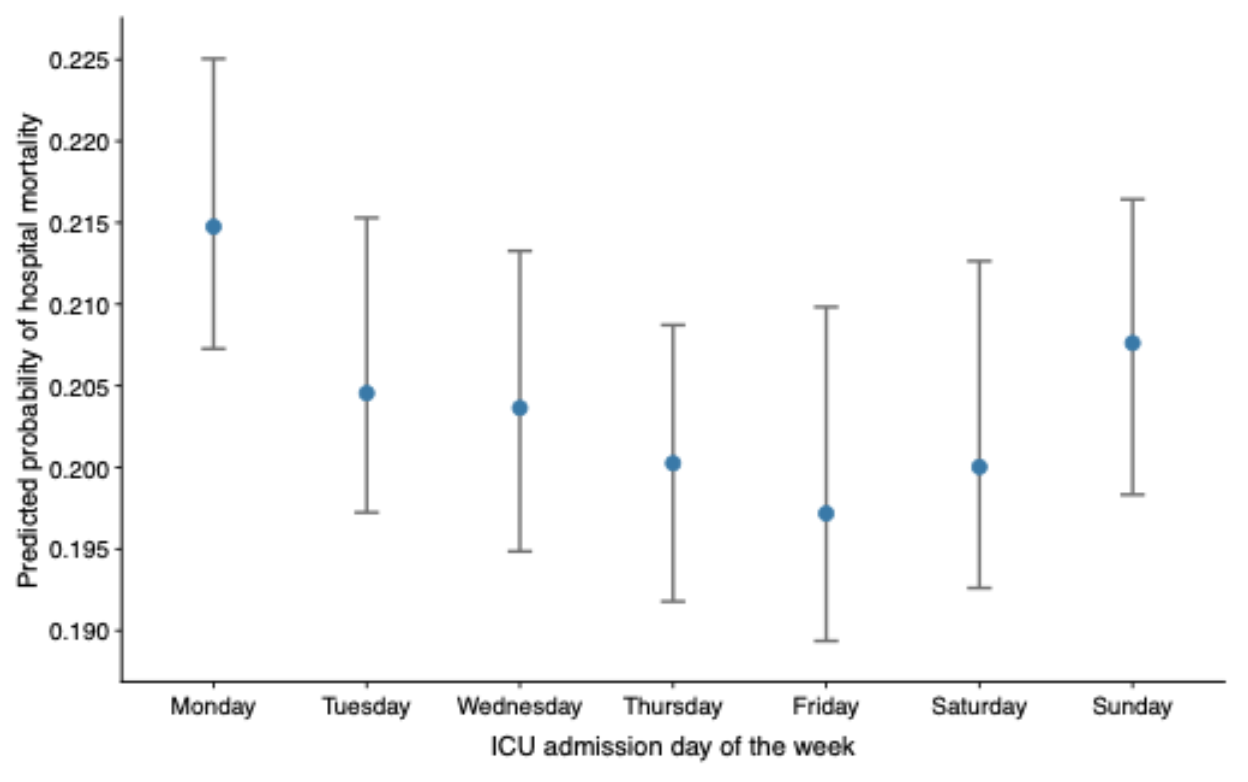

#### Figure S40. Partial Dependence Plot for Percent Days, No Pharmacist or Trainee in Medical ICU Dataset (N=8850)

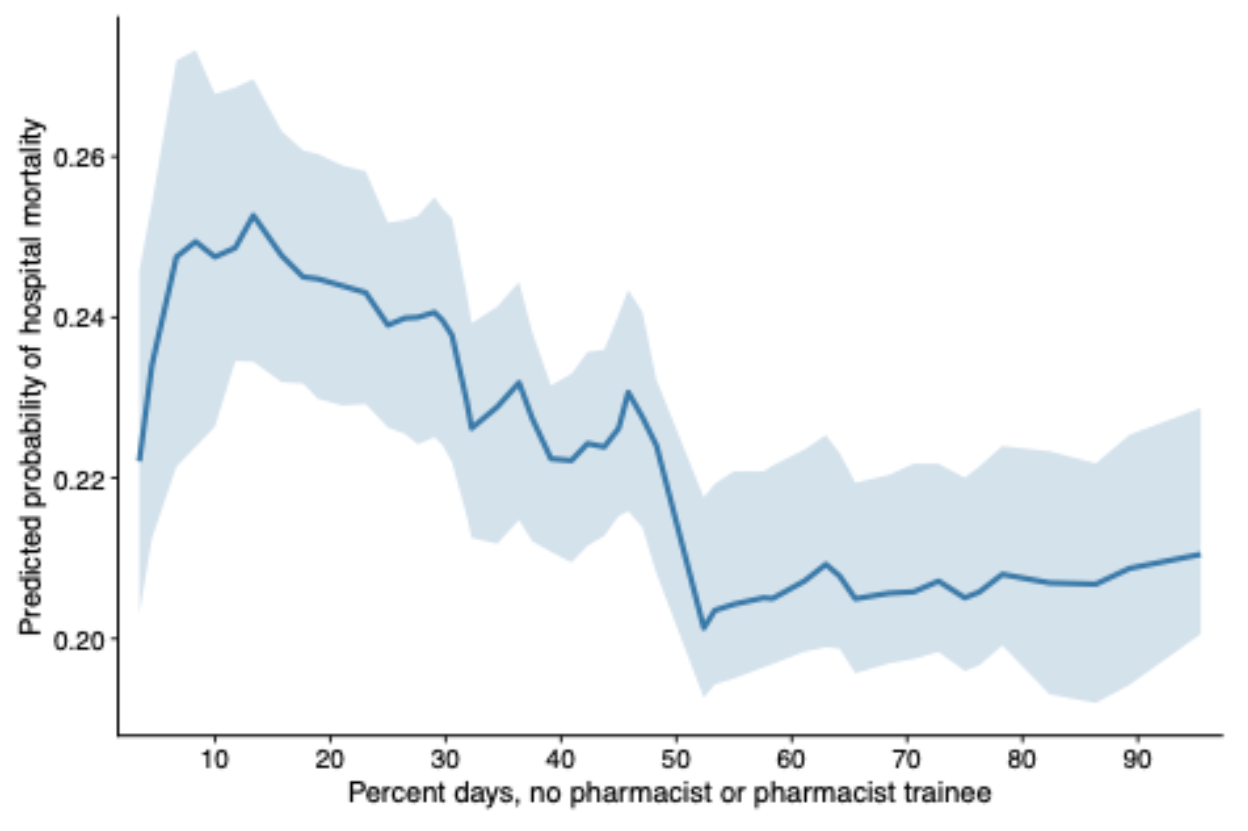

#### Figure S41. Partial Dependence Plot for ICU Pharmacist Coverage 1st 24 Hours in Medical ICU Dataset (N=8850)

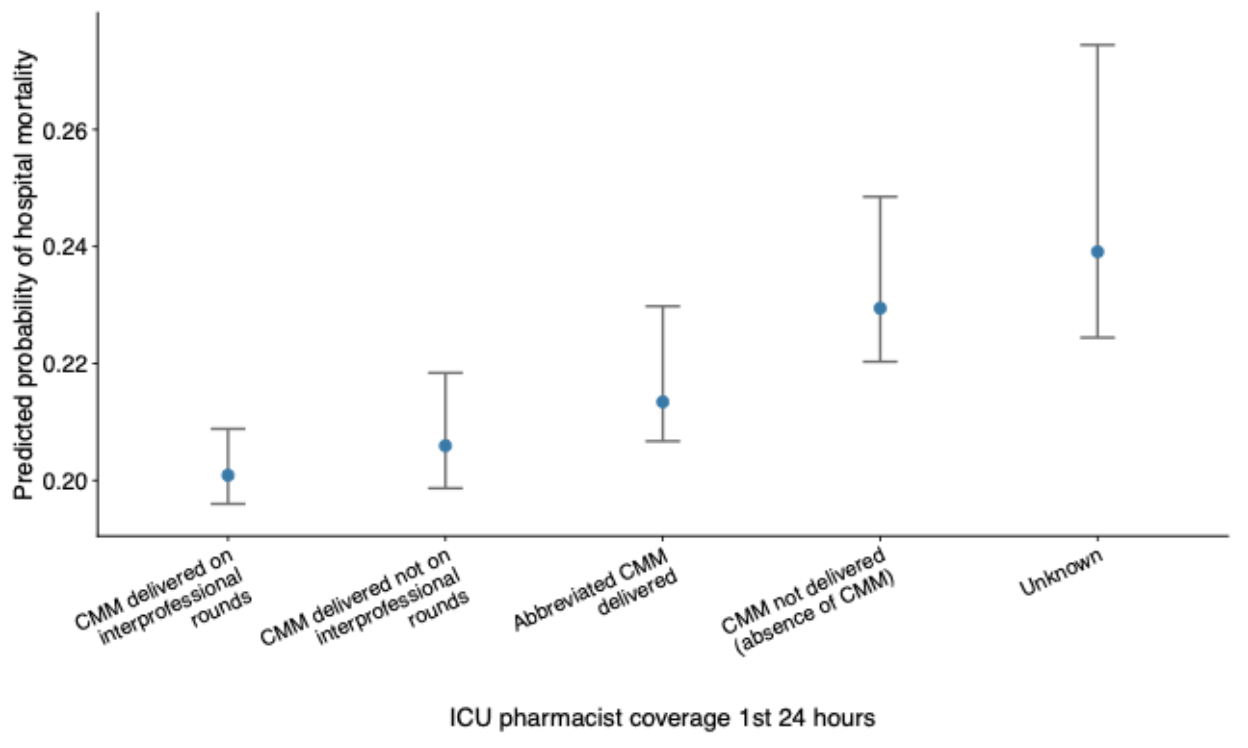

#### Figure S42. Partial Dependence Plot for Nurse-to-Patient Ratio in Medical ICU Dataset (N=8850)

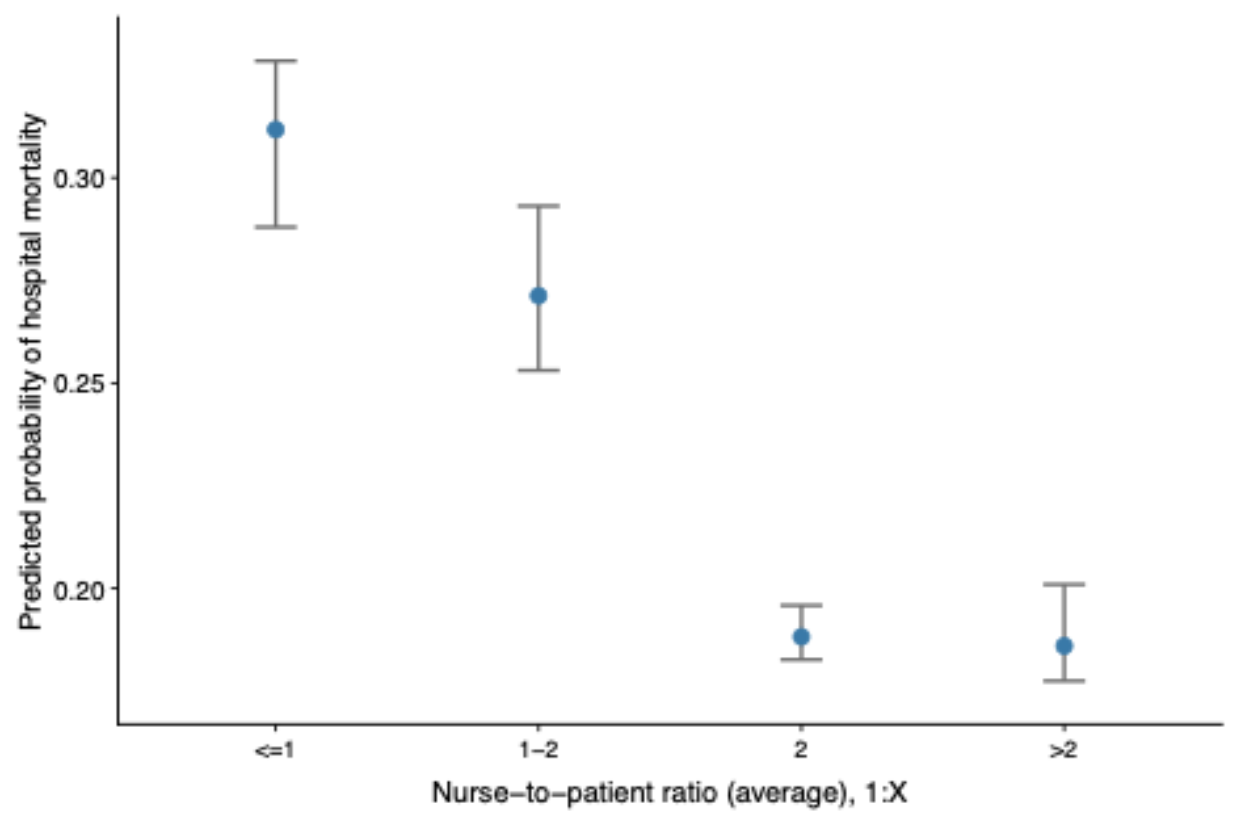

#### Figure S43. Partial Dependence Plot for Hospital Type in Medical ICU Dataset (N=8850)

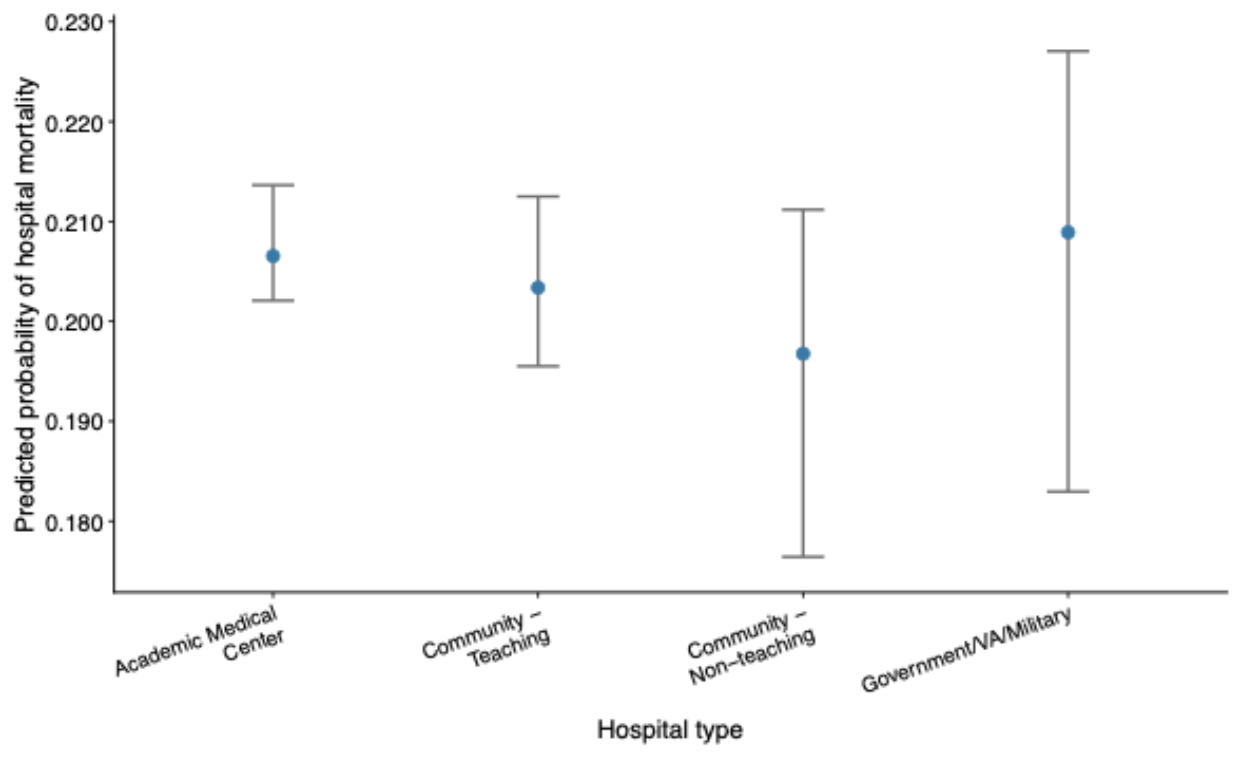

#### Figure S44. Partial Dependence Plot for Sex in Medical ICU Dataset (N=8850)

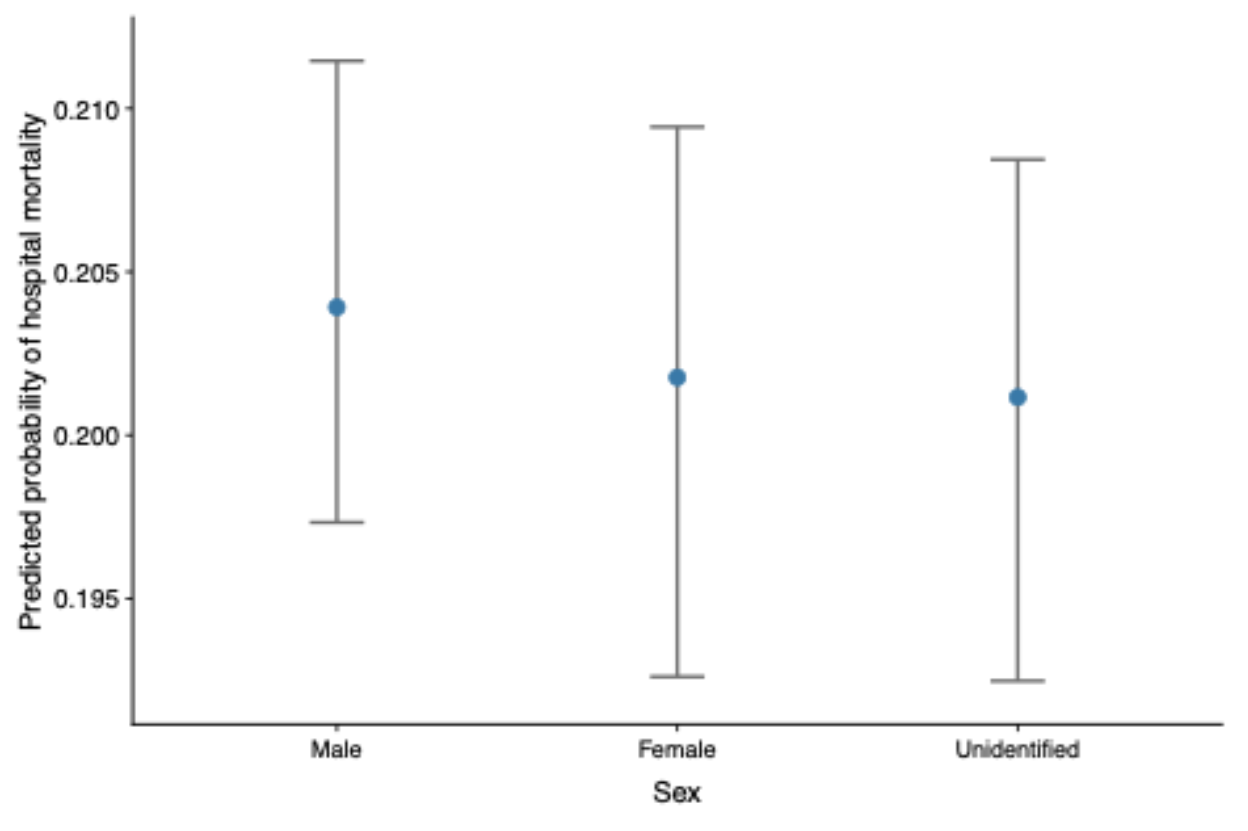

#### Figure S45. Partial Dependence Plot for Percent Days, Only Attending Physician in Medical ICU Dataset (N=8850)

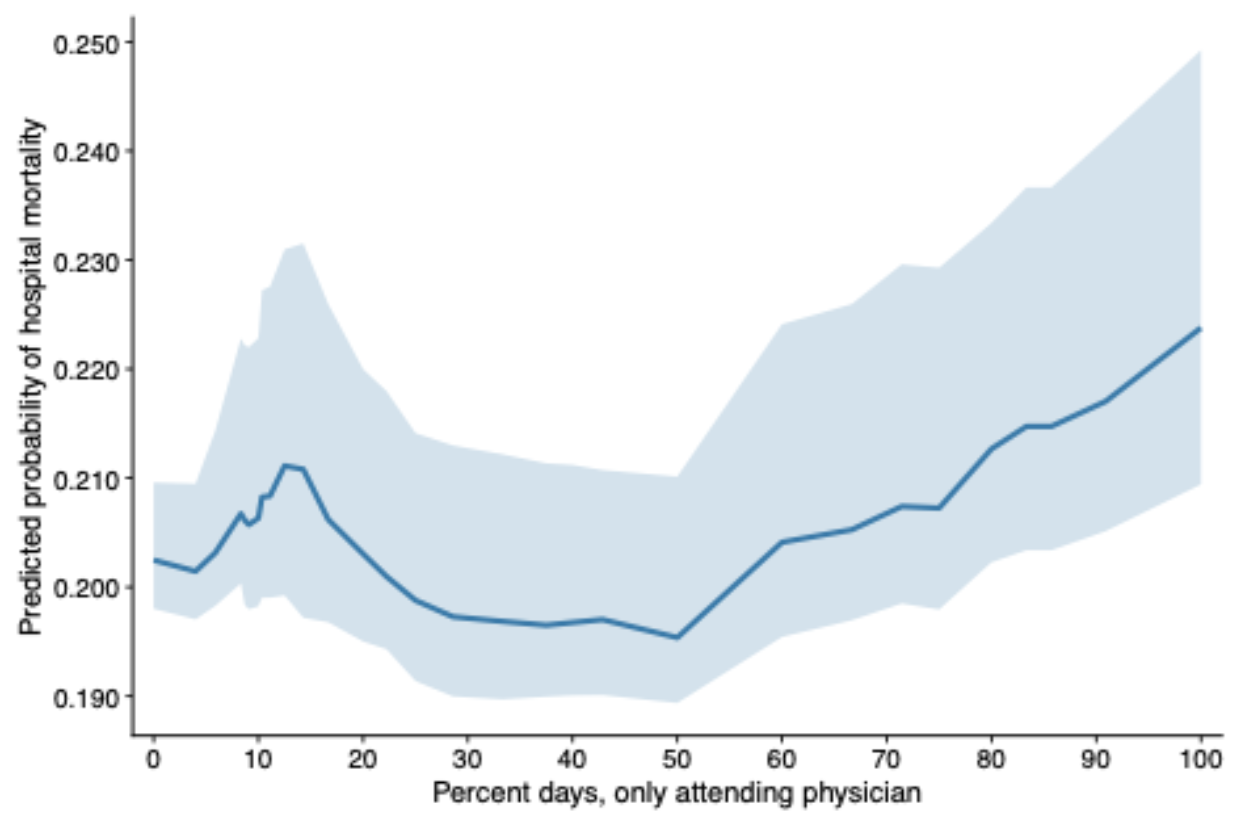

#### Figure S46. Partial Dependence Plot for Absence of CMM for at least 1 Day of ICU Stay in Medical ICU Dataset (N=8850)

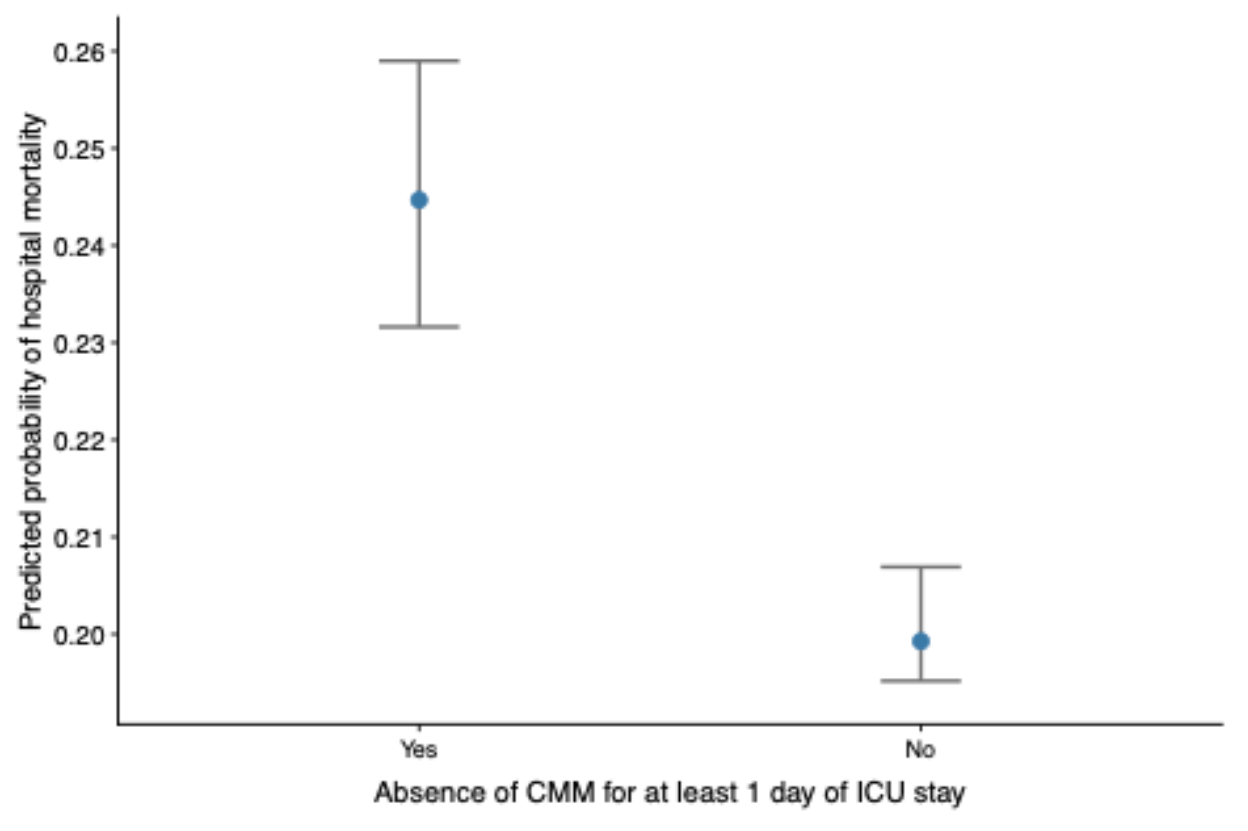

#### Figure S47. Partial Dependence Plot for Hospital CMS Star Rating in Medical ICU Dataset (N=8850)

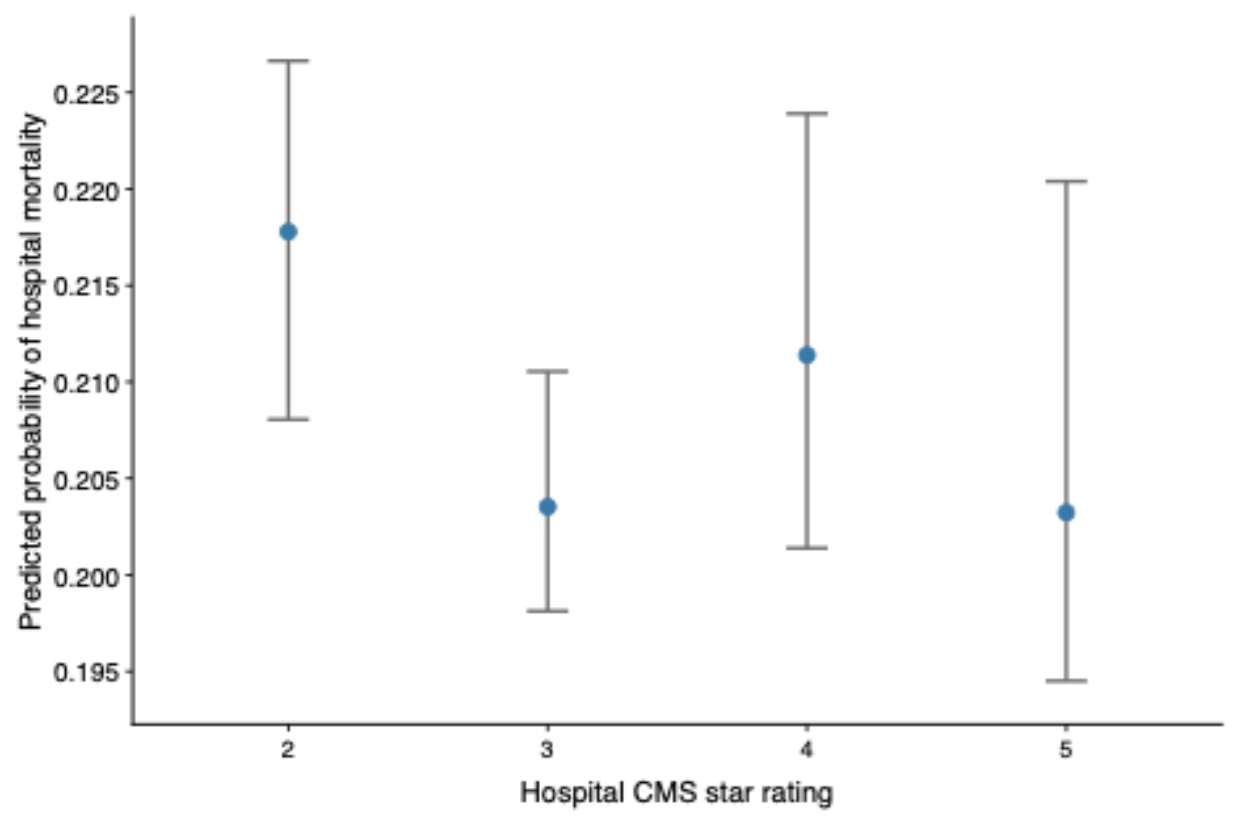

### Sensitivity Analysis – Academic Medical Centers

#### Figure S48. Random forest feature importance measured by mean decrease Gini for academic medical center patients.

Higher values indicate greater contribution of the feature to classification performance.

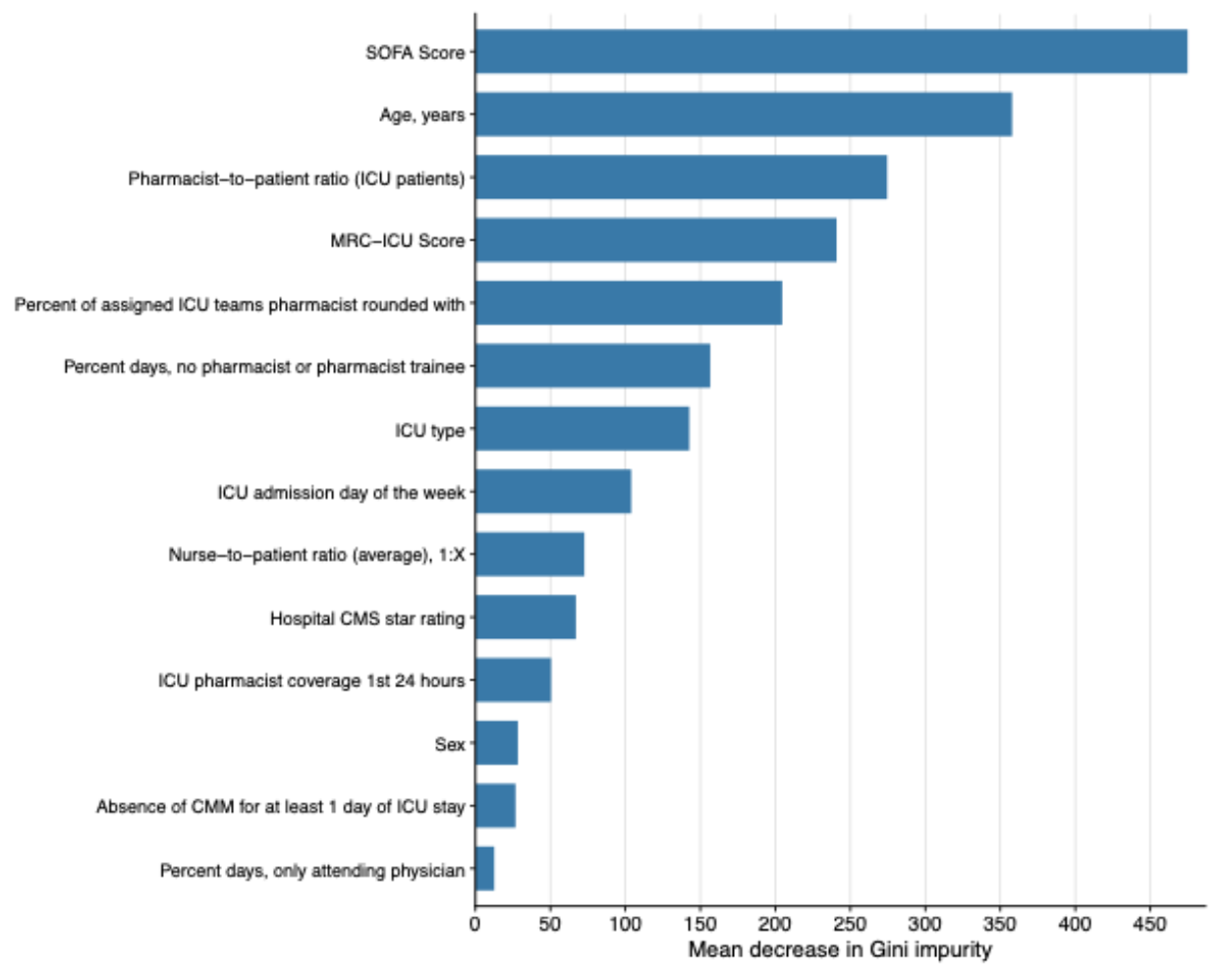

#### Figure S49. Partial Dependence Plot for SOFA Score in Academic Medical Center Dataset (N=19243)

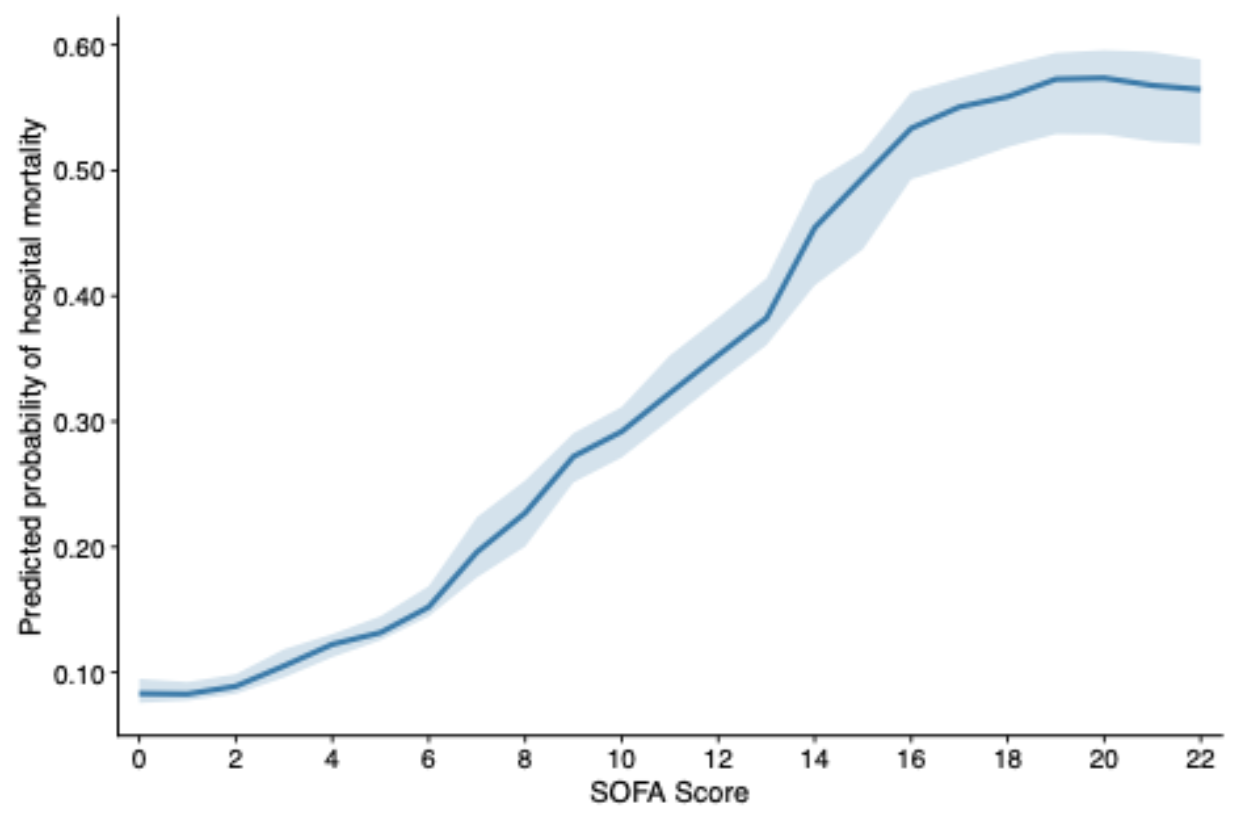

#### Figure S50. Partial Dependence Plot for Age in Academic Medical Center Dataset (N=19243)

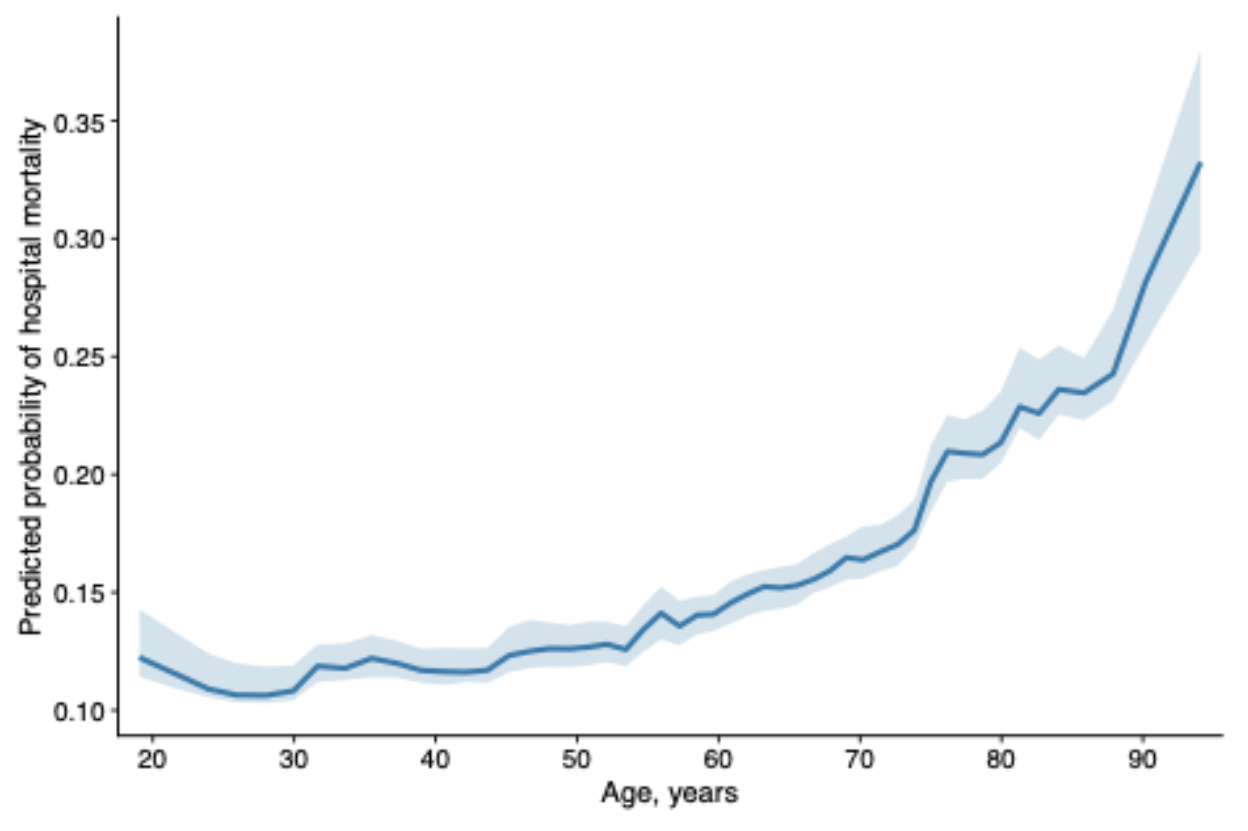

#### Figure S51. Partial Dependence Plot for Pharmacist-to-patient ratio in Academic Medical Center Dataset (N=19243)

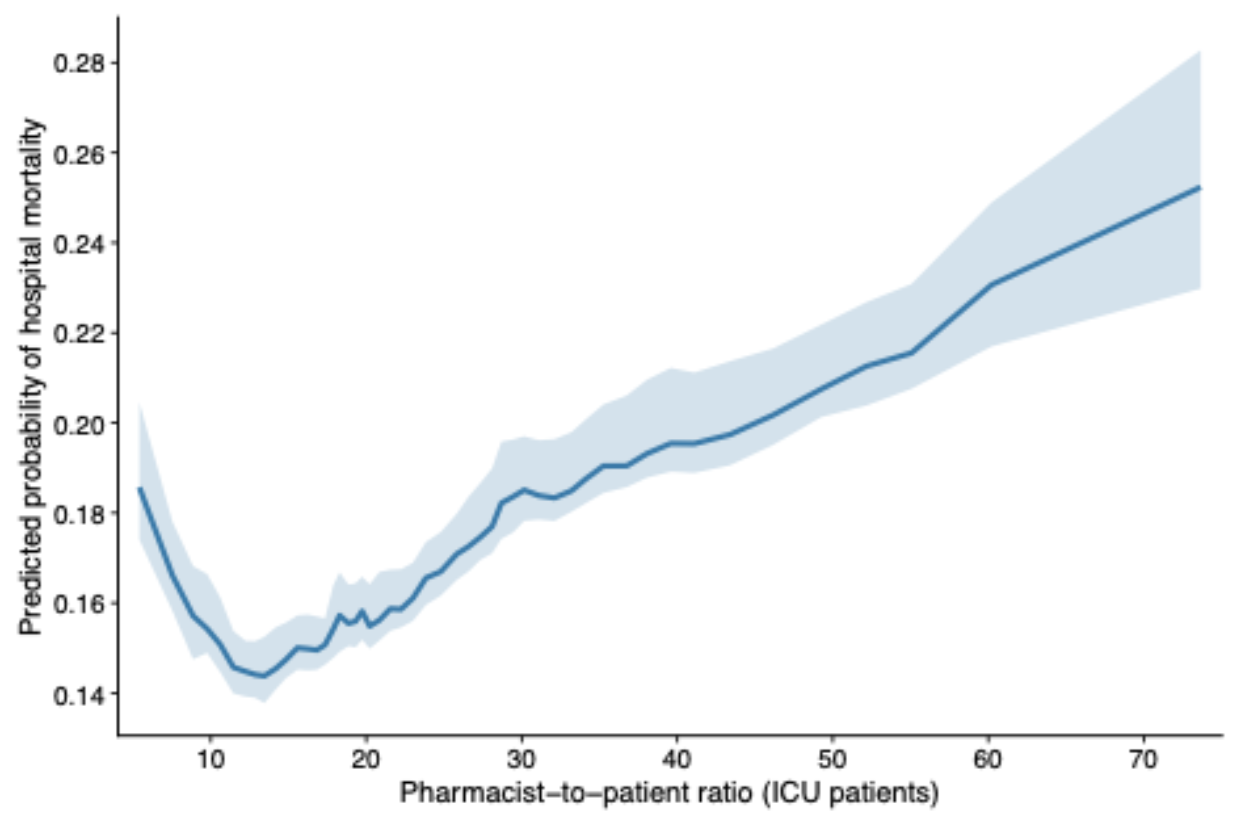

#### Figure S52. Partial Dependence Plot for ICU Type in Academic Medical Center Dataset (N=19243)

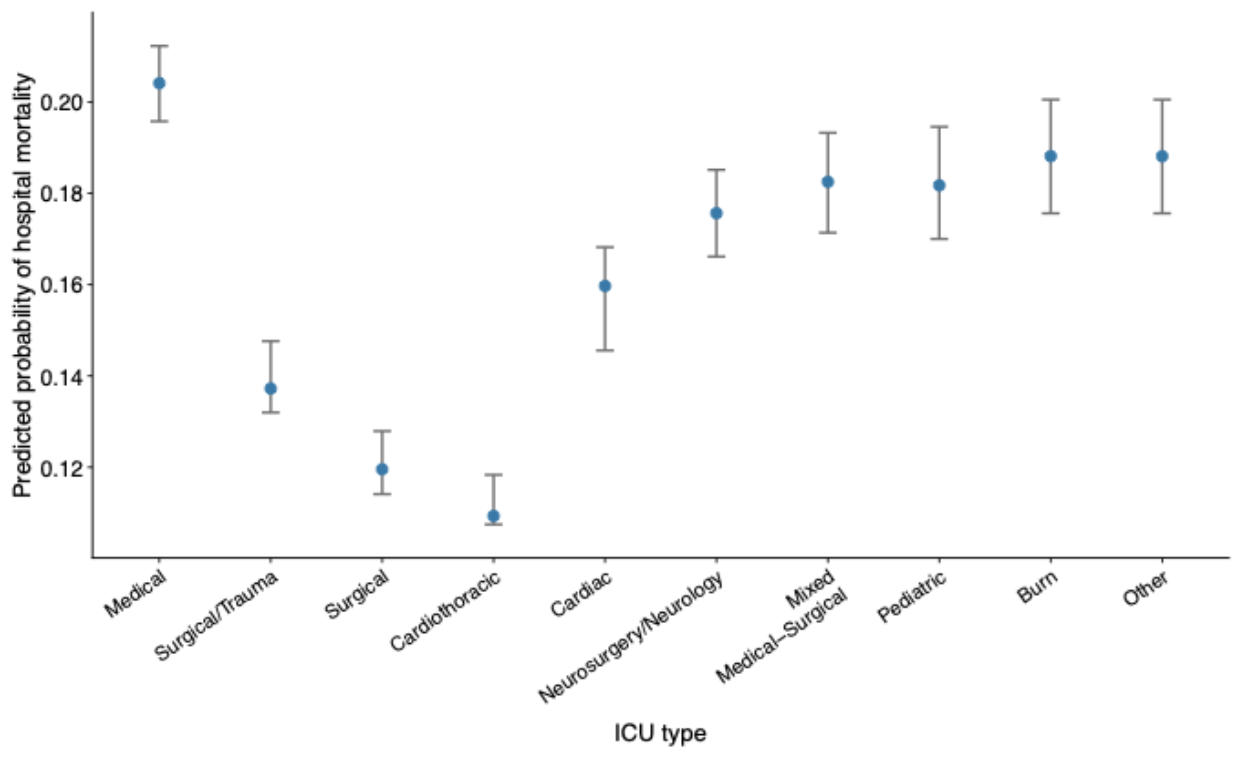

#### Figure S53. Partial Dependence Plot for MRC-ICU Score in Academic Medical Center Dataset (N=19243)

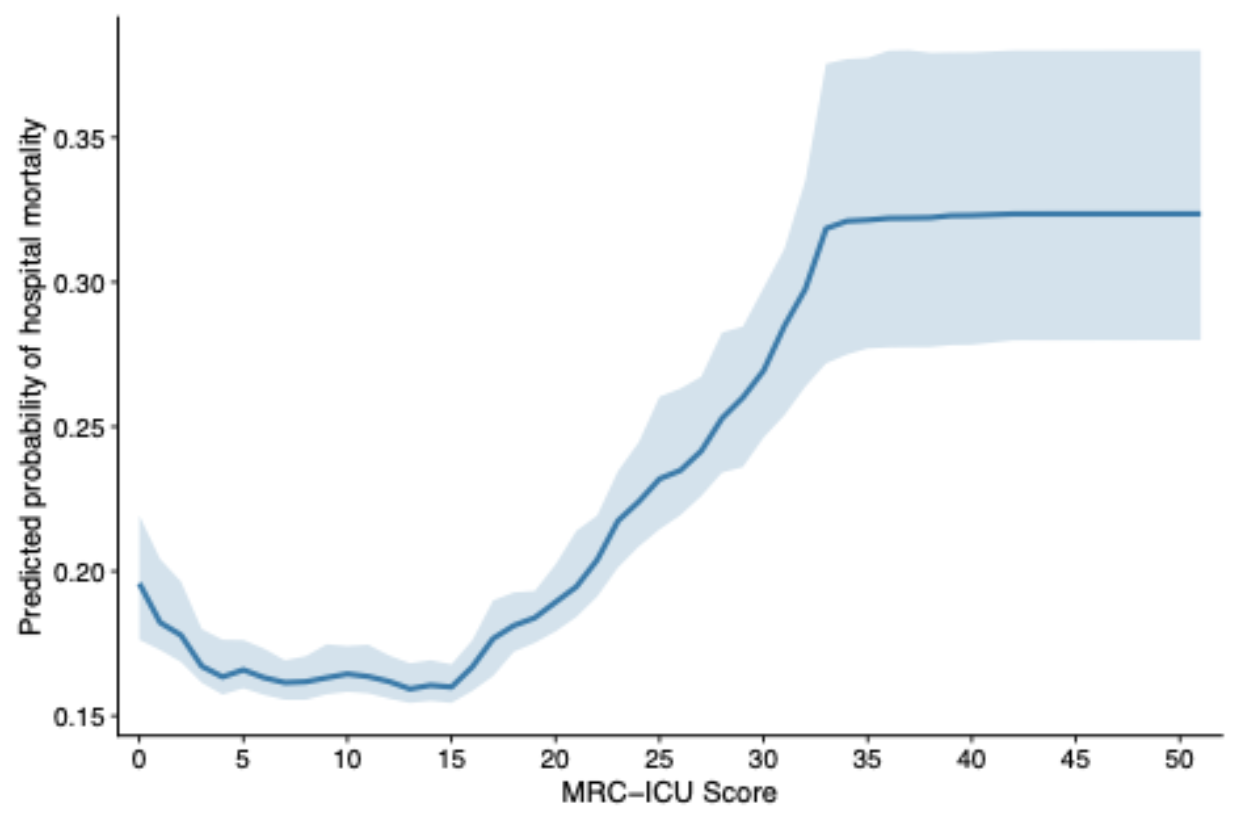

#### Figure S54. Partial Dependence Plot for Percent of Assigned ICU Teams Pharmacist Rounded With in Academic Medical Center Dataset (N=19243)

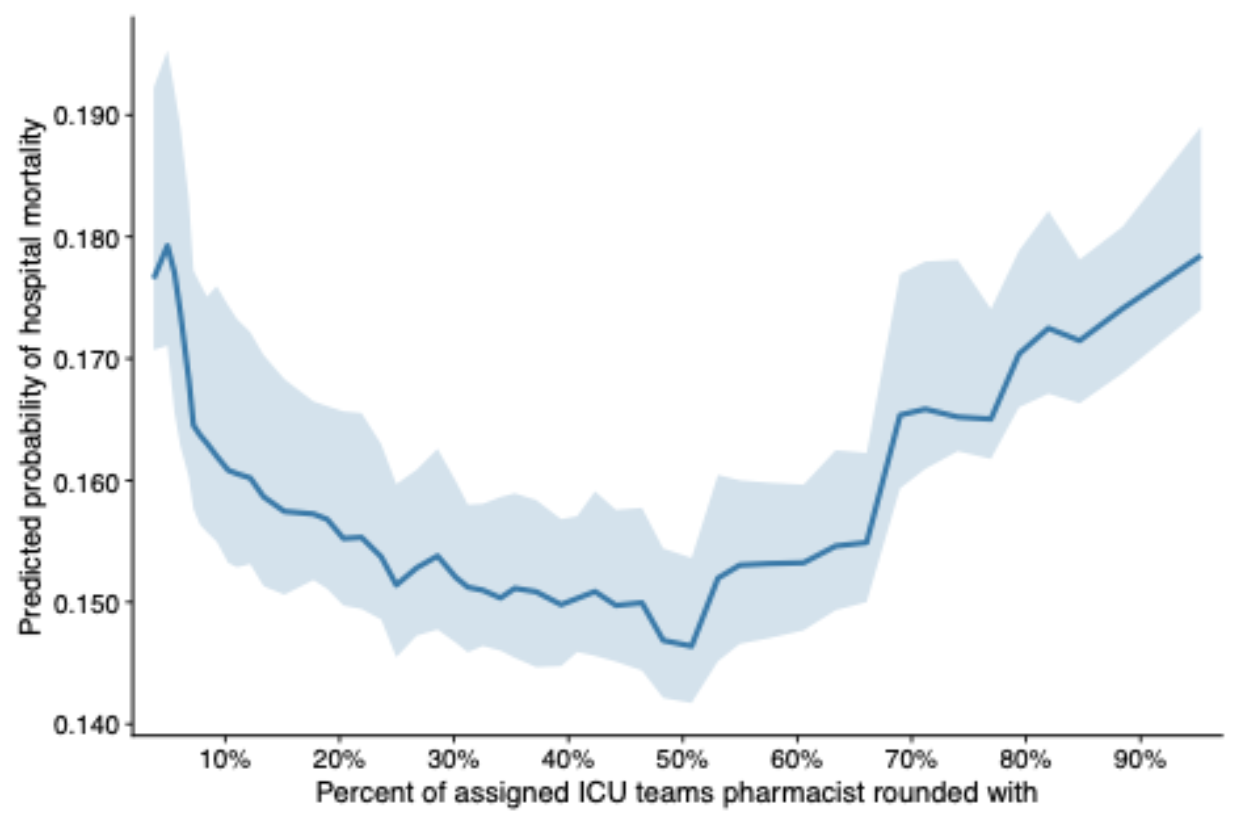

#### Figure S55. Partial Dependence Plot for ICU Admission Day of the Week in Academic Medical Center Dataset (N=19243)

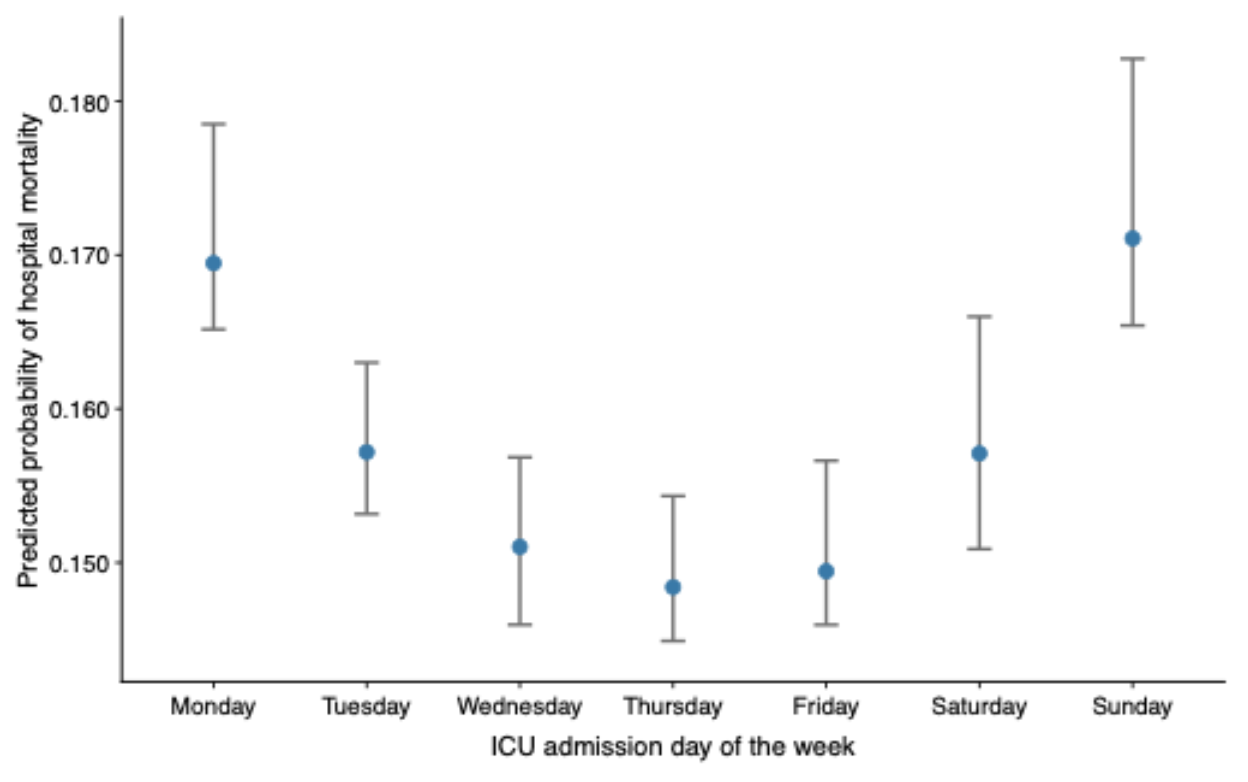

#### Figure S56. Partial Dependence Plot for Percent Days, No Pharmacist or Trainee in Academic Medical Center Dataset (N=19243)

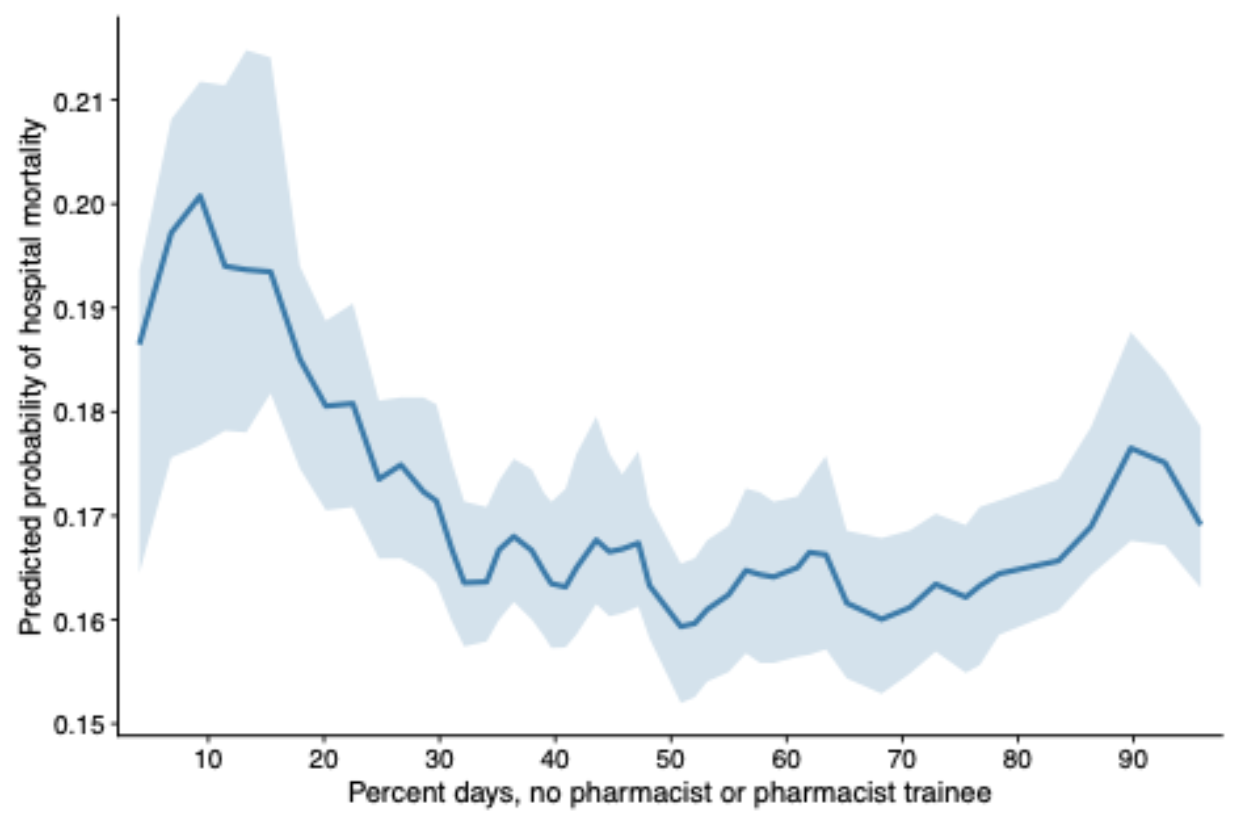

#### Figure S57. Partial Dependence Plot for ICU Pharmacist Coverage 1st 24 Hours in Academic Medical Center Dataset (N=19243)

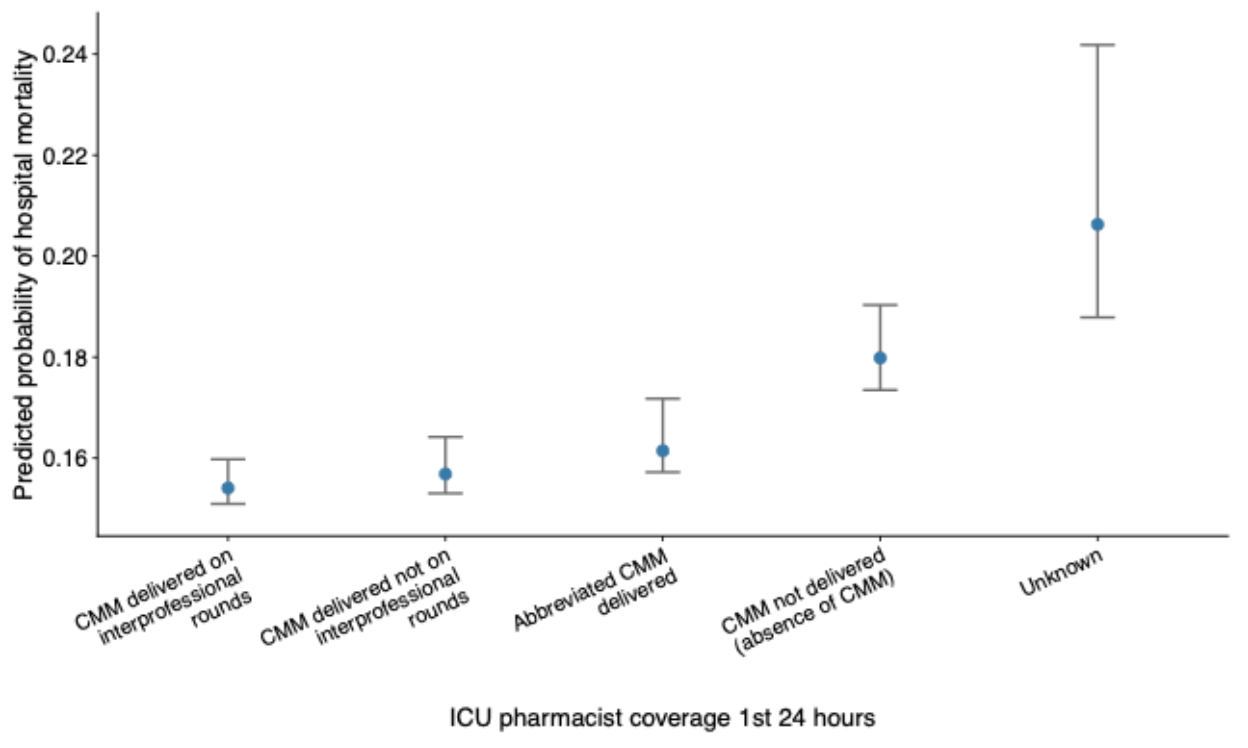

#### Figure S58. Partial Dependence Plot for Nurse-to-Patient Ratio in Academic Medical Center Dataset (N=19243)

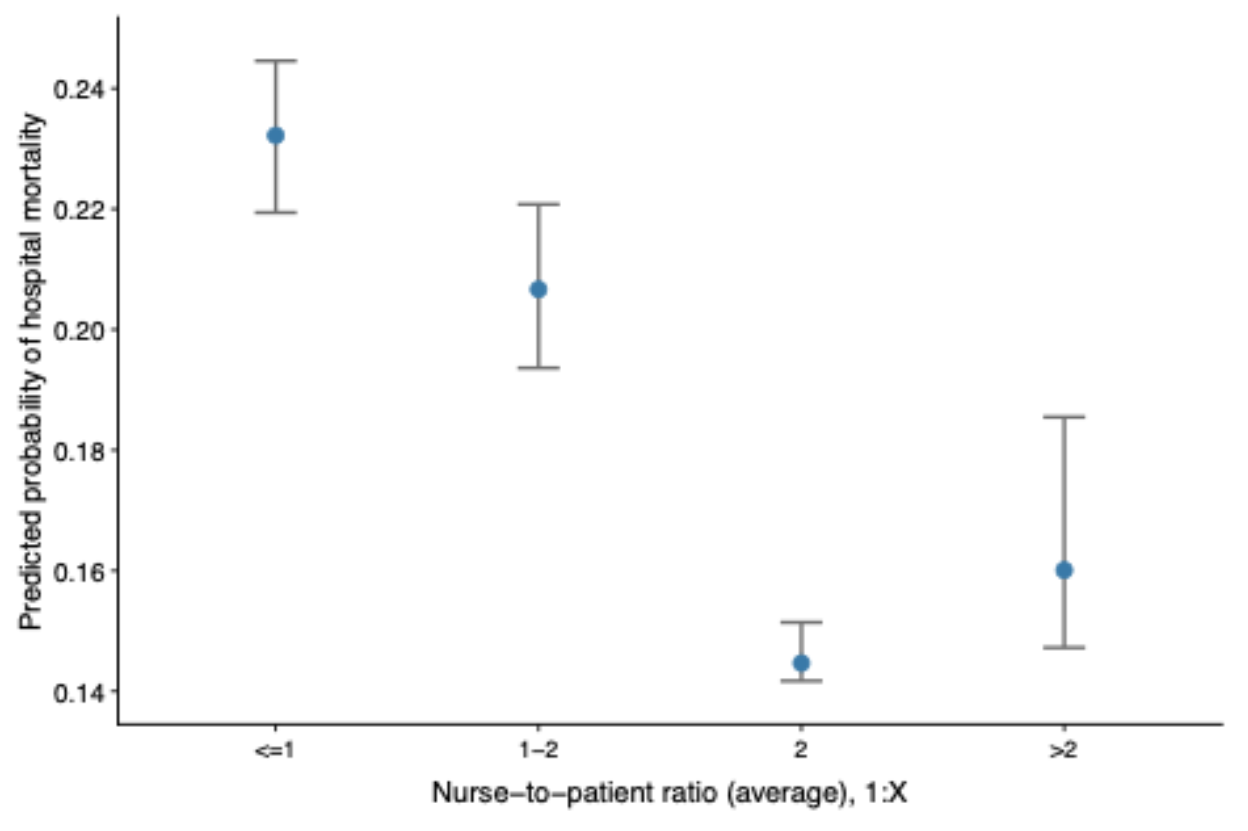

#### Figure S59. Partial Dependence Plot for Sex in Academic Medical Center Dataset (N=19243)

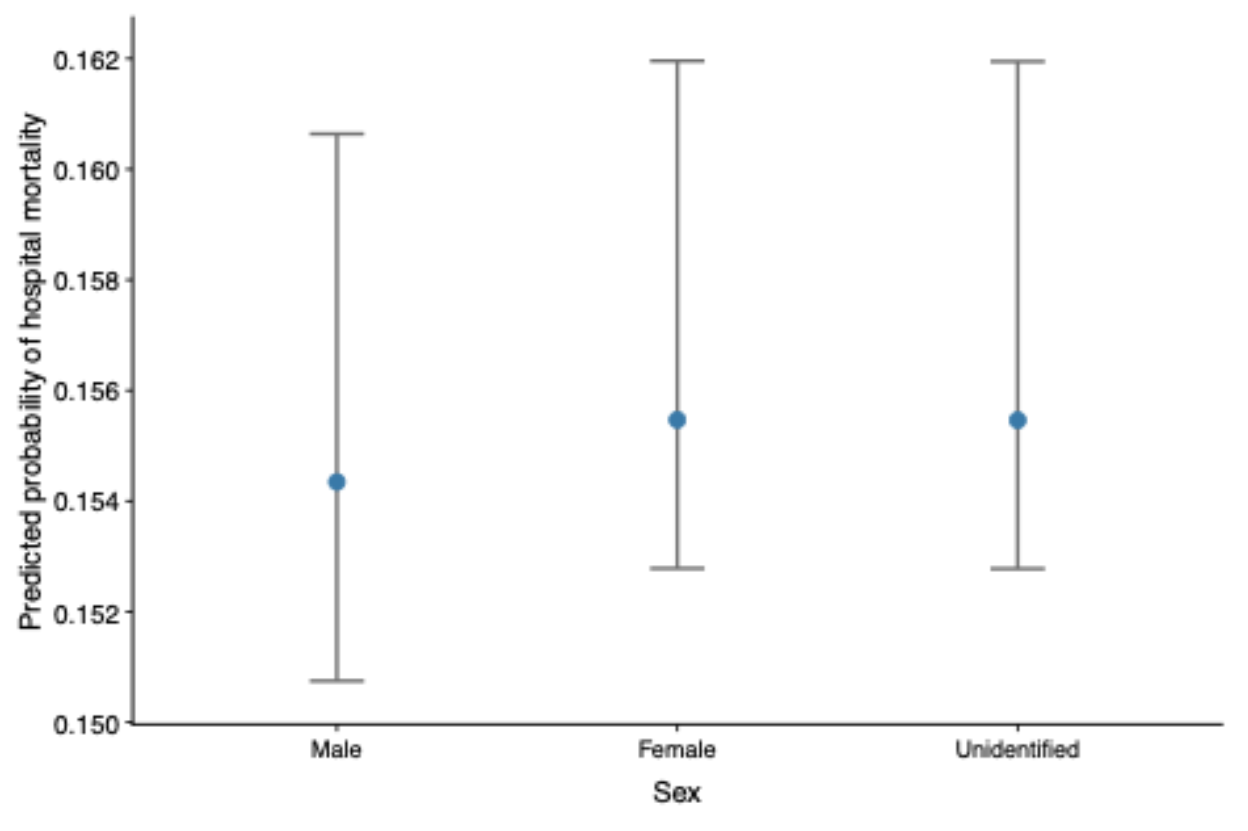

#### Figure S60. Partial Dependence Plot for Percent Days, Only Attending Physician in Academic Medical Center Dataset (N=19243)

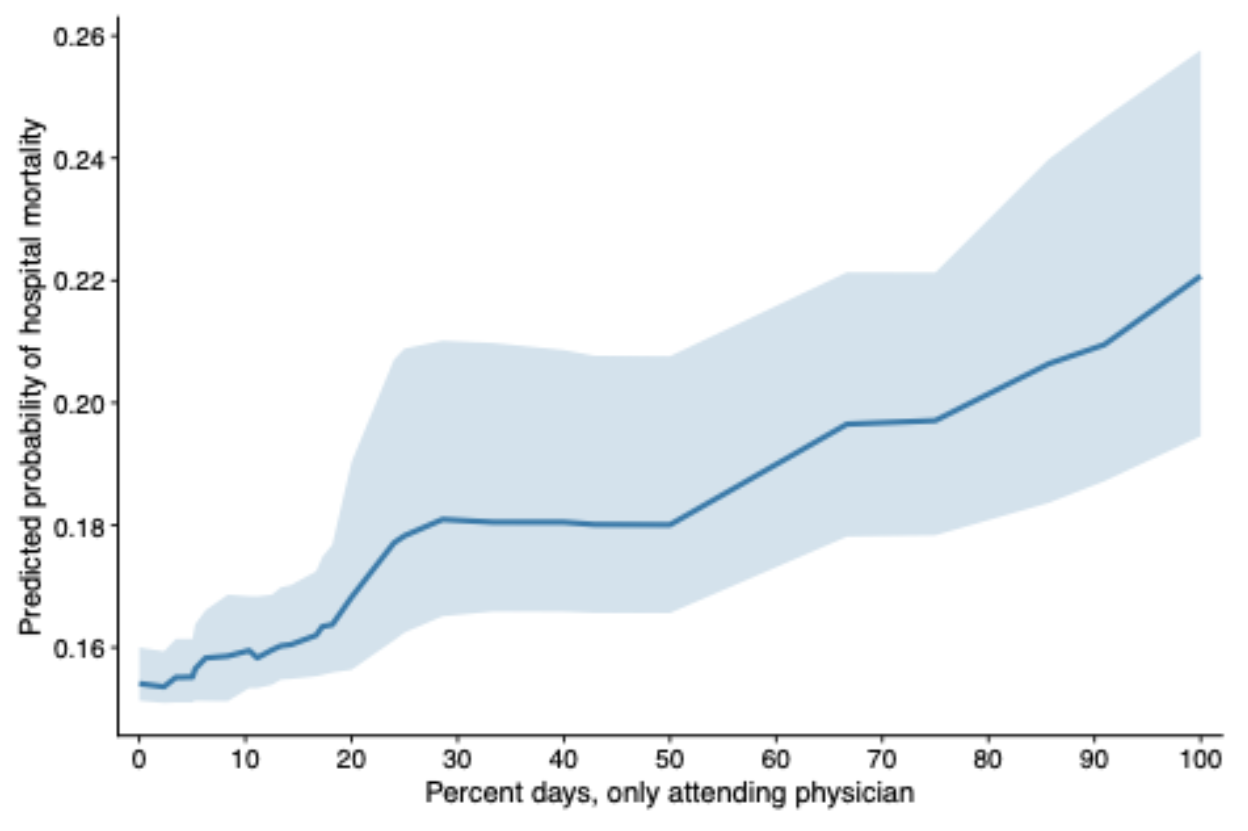

#### Figure S61. Partial Dependence Plot for Absence of CMM for at least 1 Day of ICU Stay in Academic Medical Center Dataset (N=19243)

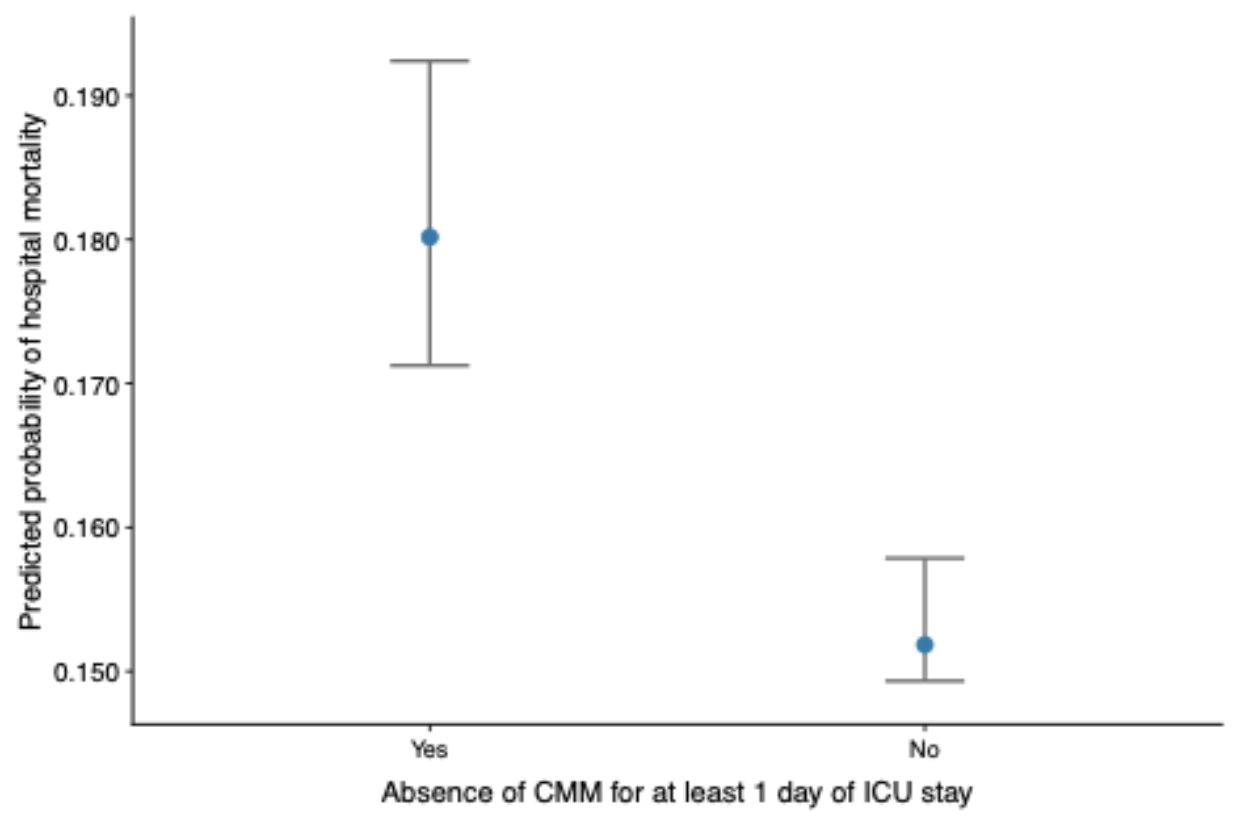

#### Figure S62. Partial Dependence Plot for Hospital CMS Star Rating in Academic Medical Center Dataset (N=19243)

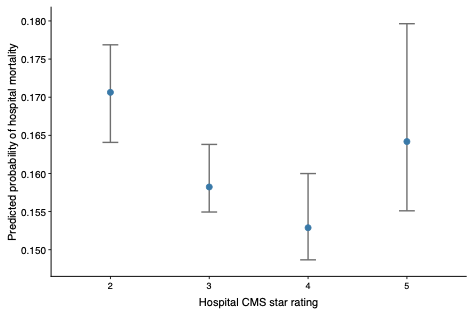

### Sensitivity Analysis- First Day

#### Figure S63. Random forest feature importance measured by mean decrease Gini for first day analysis

Higher values indicate greater contribution of the feature to classification performance.

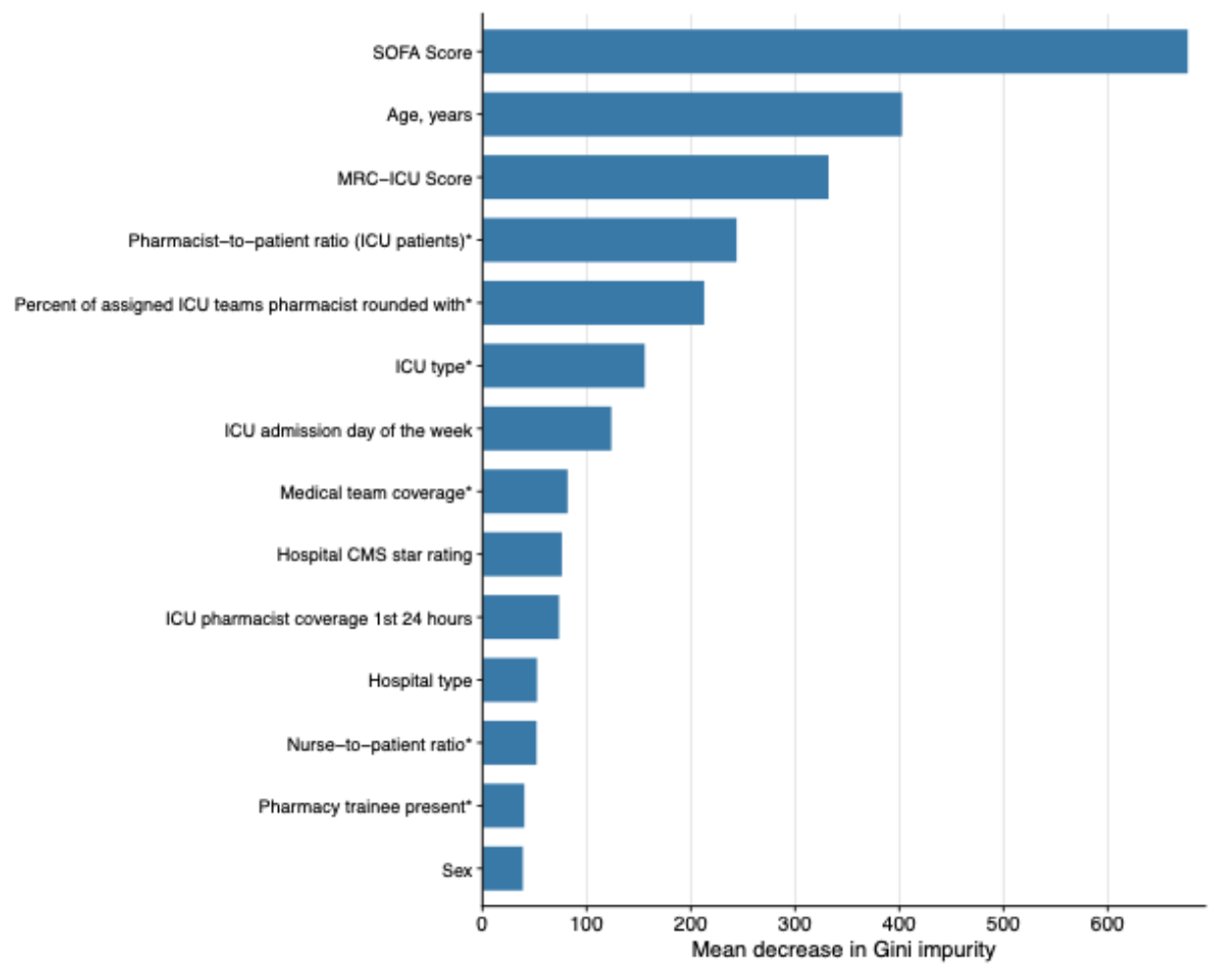

#### Figure S64. Partial Dependence Plot for SOFA Score in First Day Analysis (N=28795)

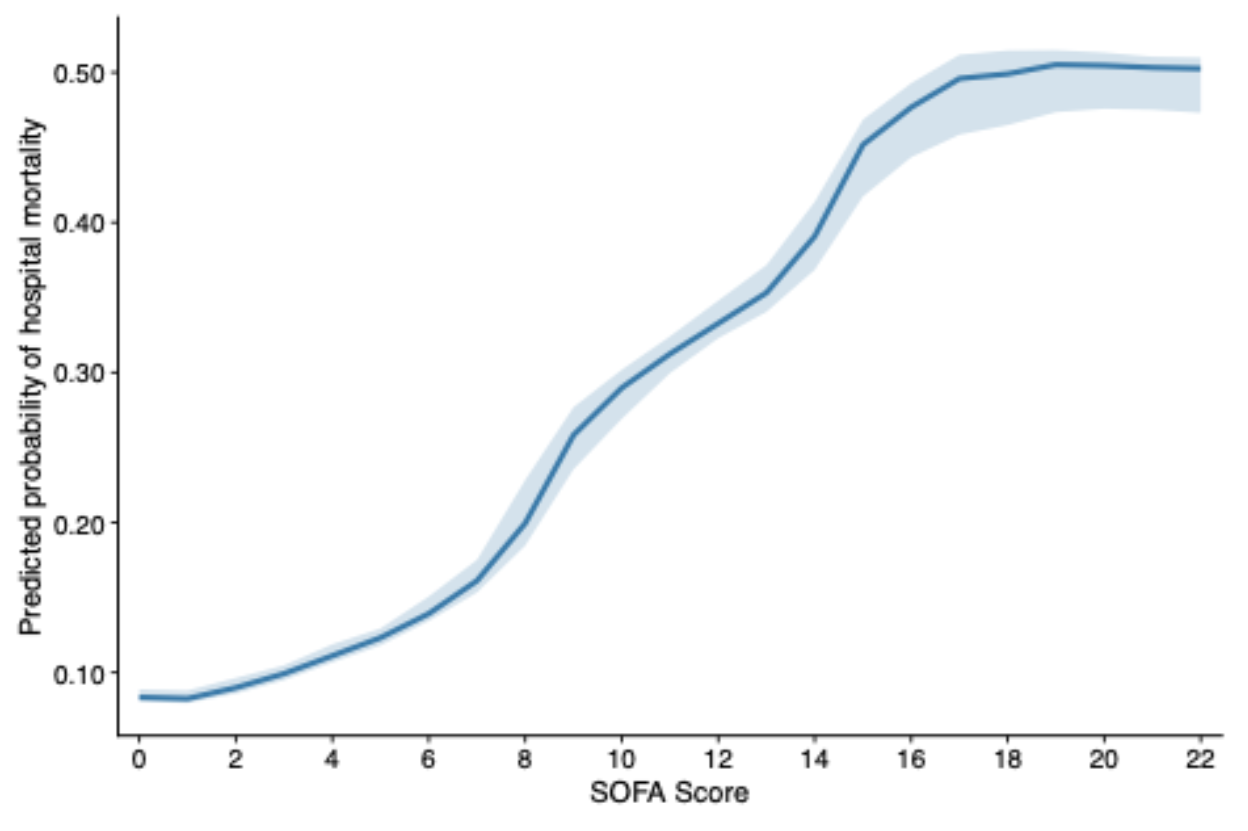

#### Figure S65. Partial Dependence Plot for Age in First Day Analysis (N=28795)

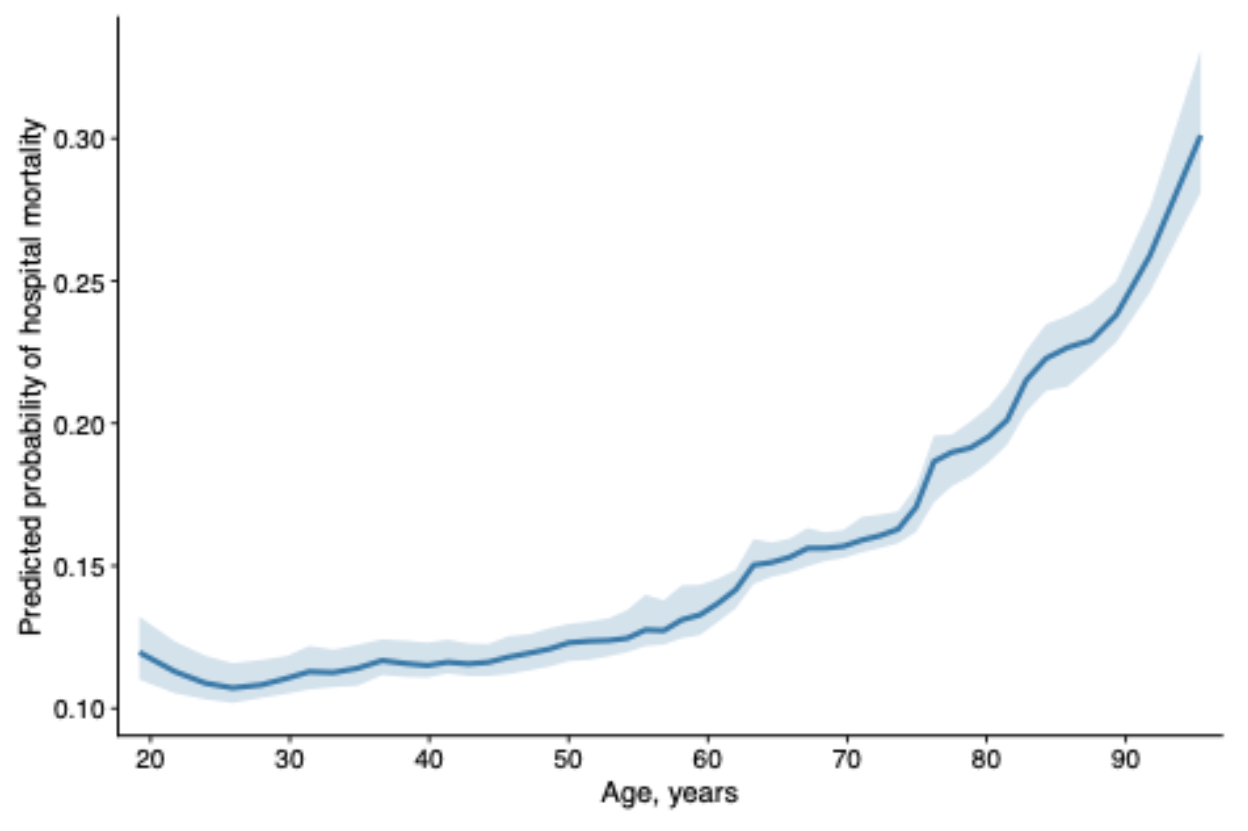

Figure S66. Partial Dependence Plot for CCP-to-all patient ratio on first day of ICU stay in First Day Analysis (N=28795)

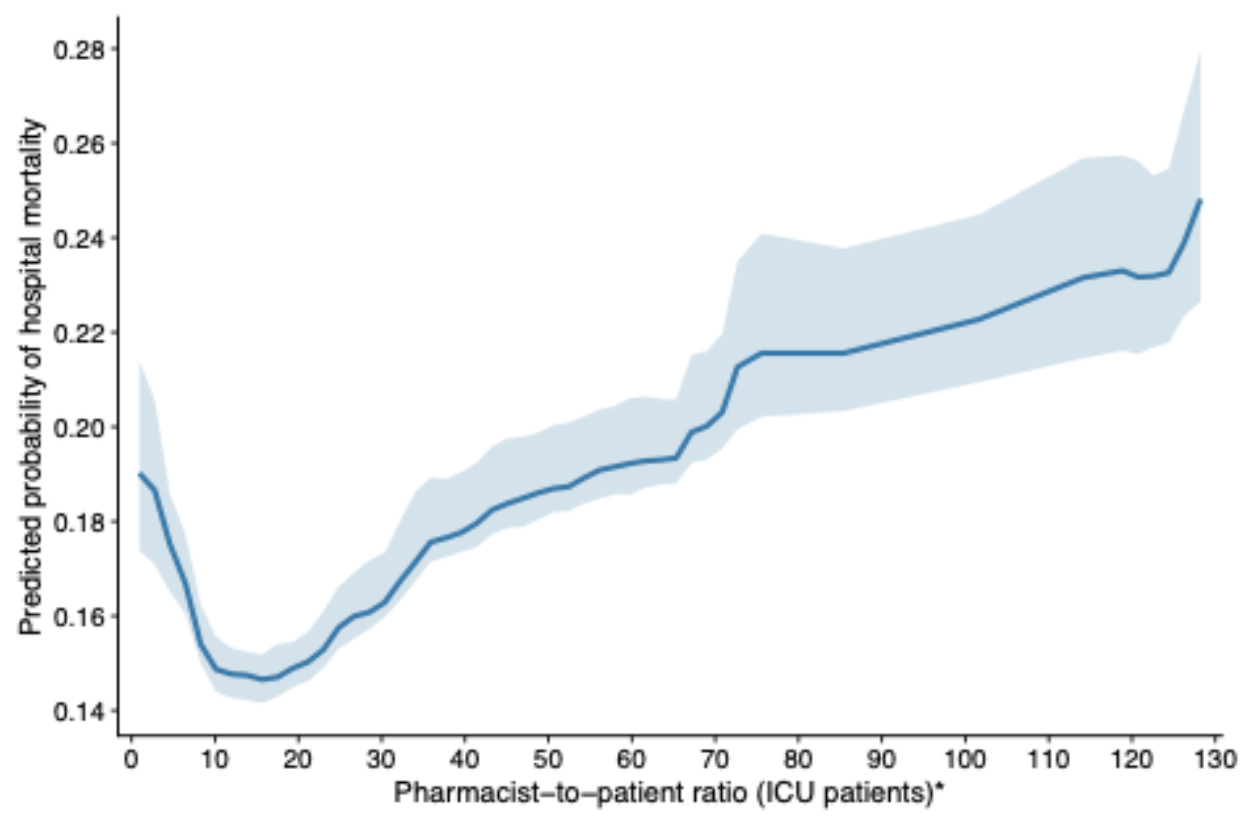

#### Figure S67. Partial Dependence Plot for ICU Type on first day of ICU stay in First Day Analysis (N=28795)

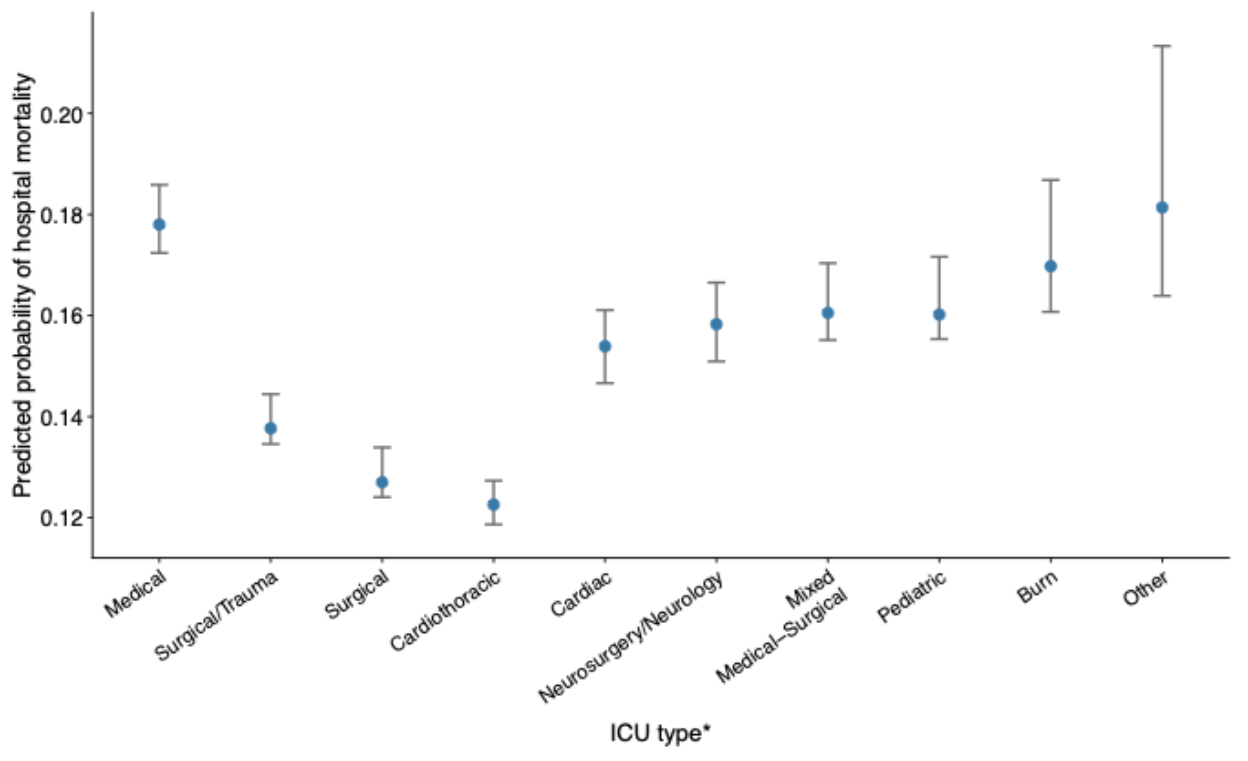

Figure S68. Partial Dependence Plot for MRC-ICU Score in First Day Analysis (N=28795)

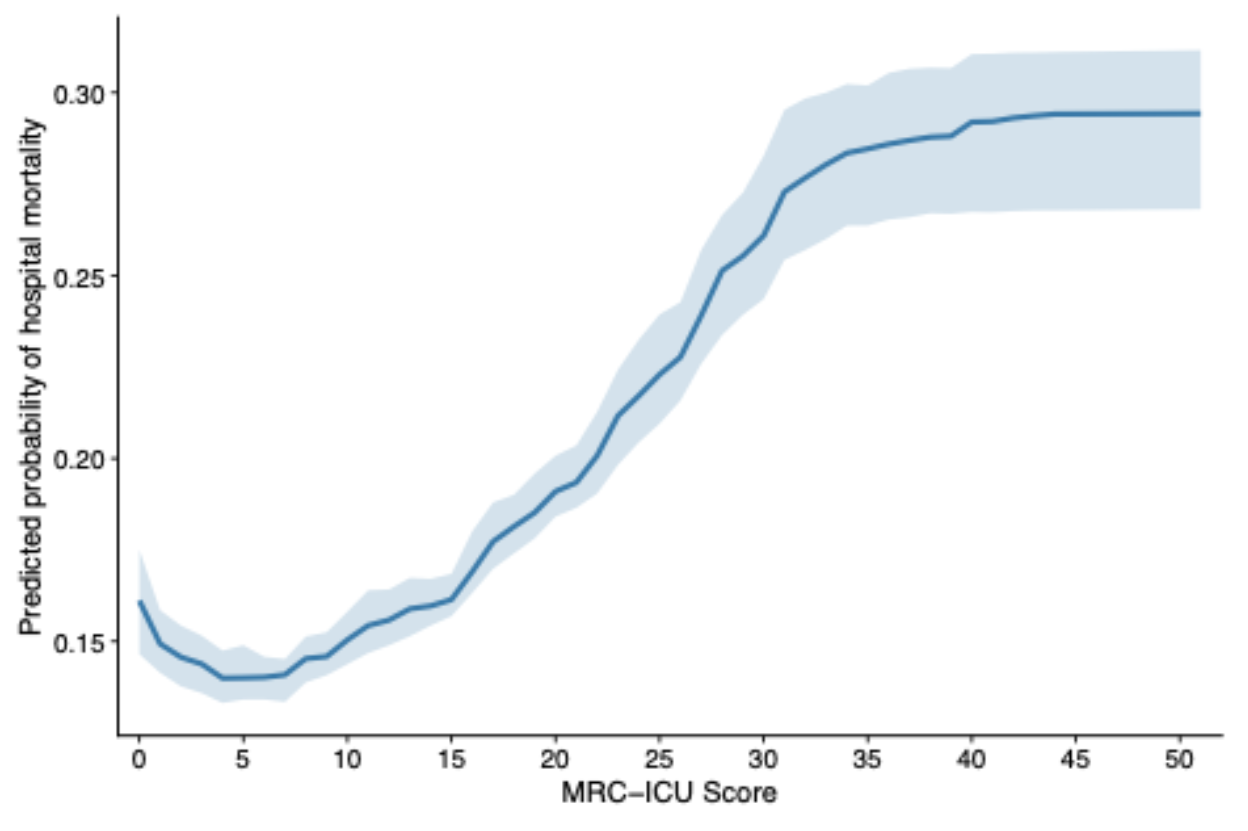

#### Figure S69. Partial Dependence Plot for Percent of Assigned ICU Teams Pharmacist Rounded With on first day of ICU stay in First Day Analysis (N=28795)

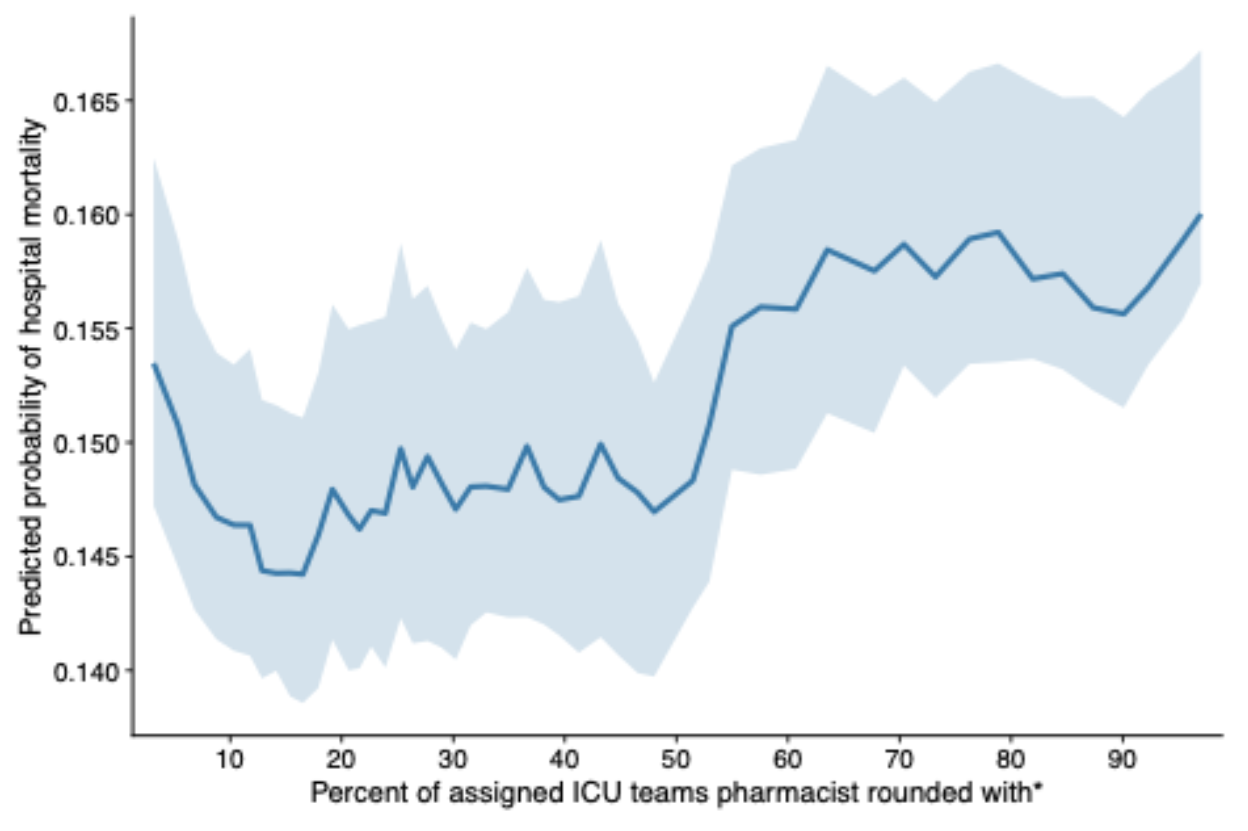

#### Figure S70. Partial Dependence Plot for ICU Admission Day of the Week in First Day Analysis (N=28795)

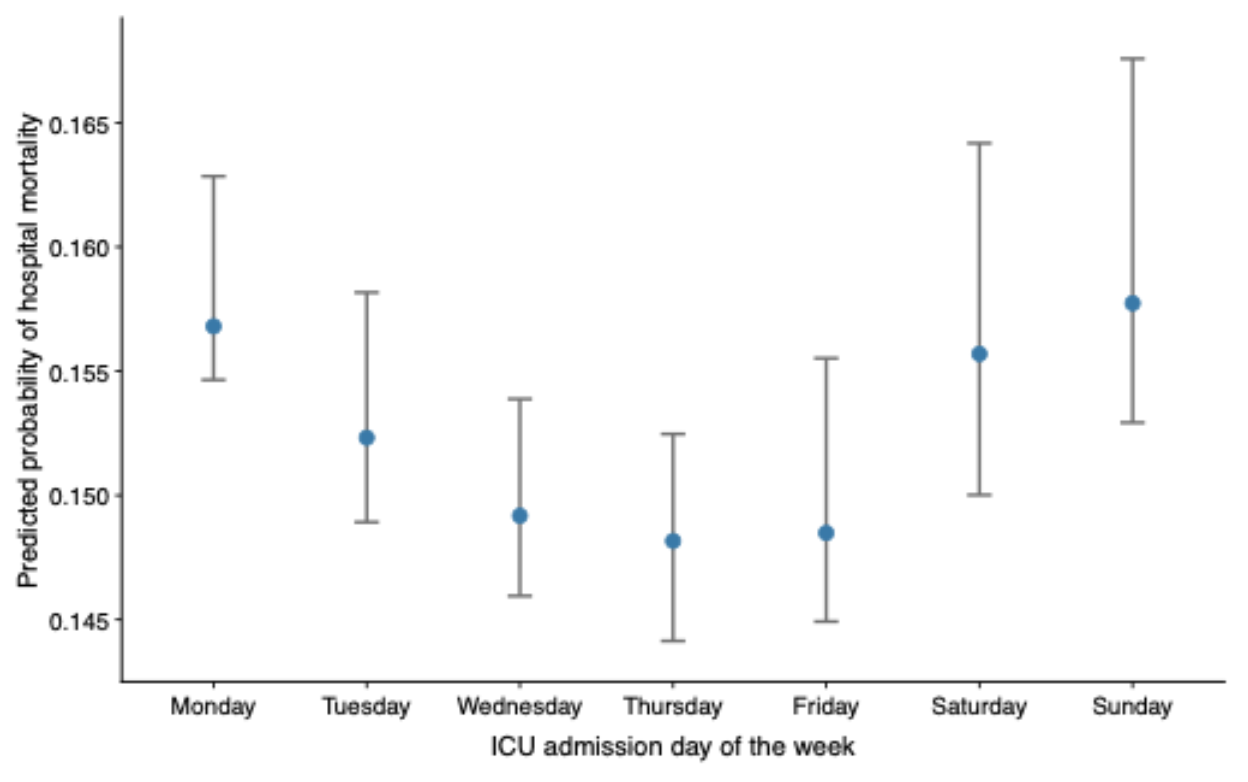

#### Figure S71. Partial Dependence Plot for ICU Pharmacist Coverage 1st 24 Hours in First Day Analysis (N=28795)

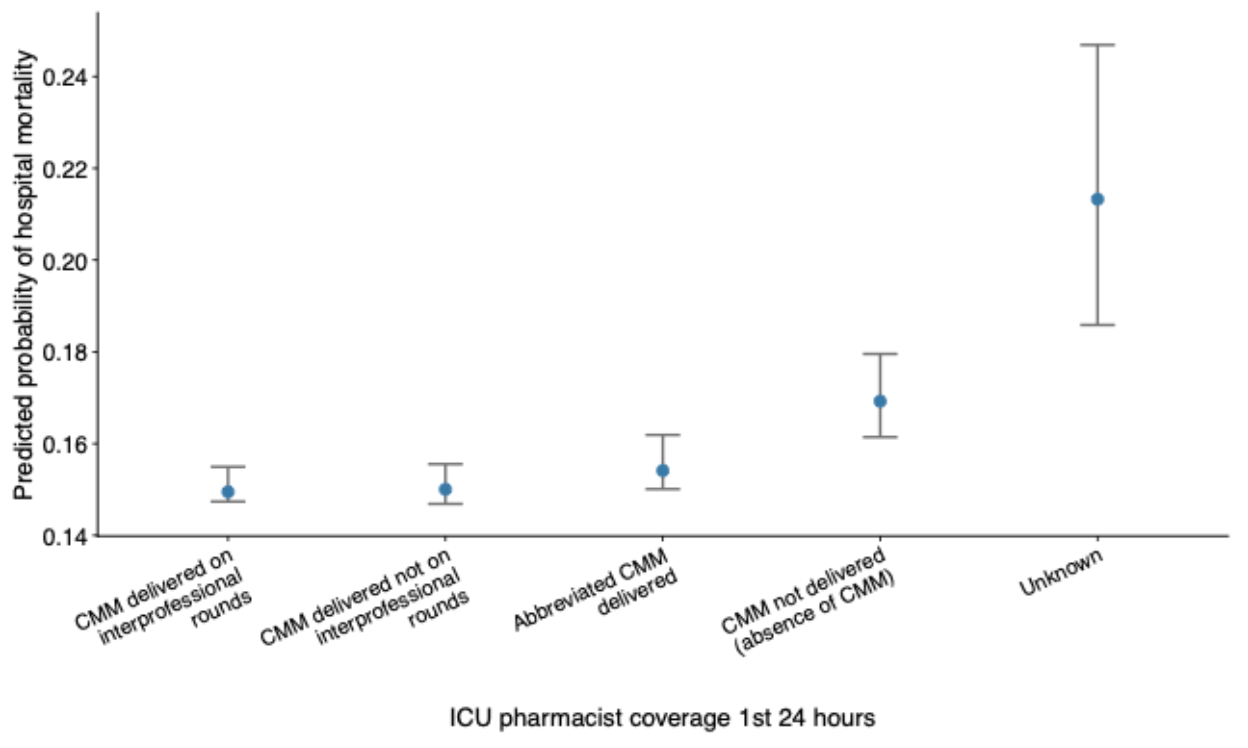

#### Figure S72. Partial Dependence Plot for Nurse-to-Patient Ratio on First Day of ICU Stay in First Day Analysis (N=28795)

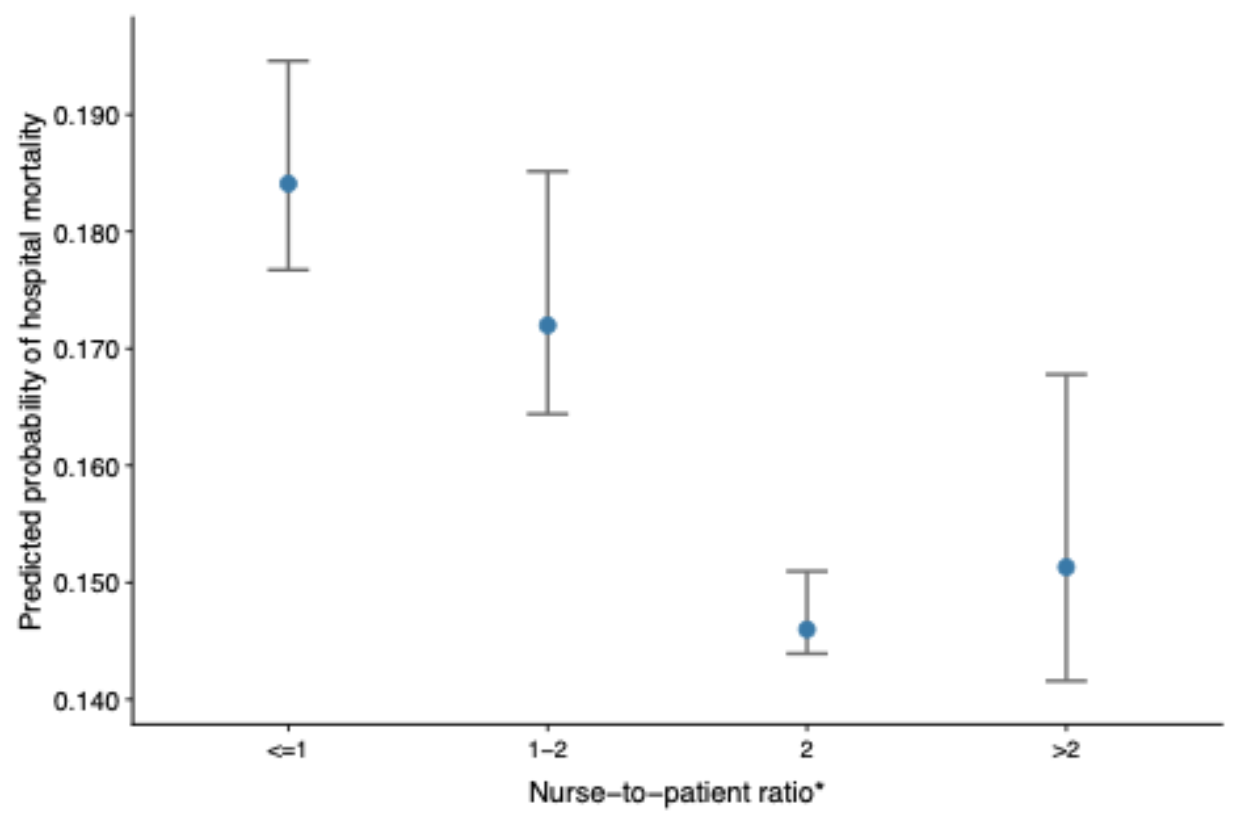

#### Figure S73. Partial Dependence Plot for Sex in First Day Analysis (N=28795)

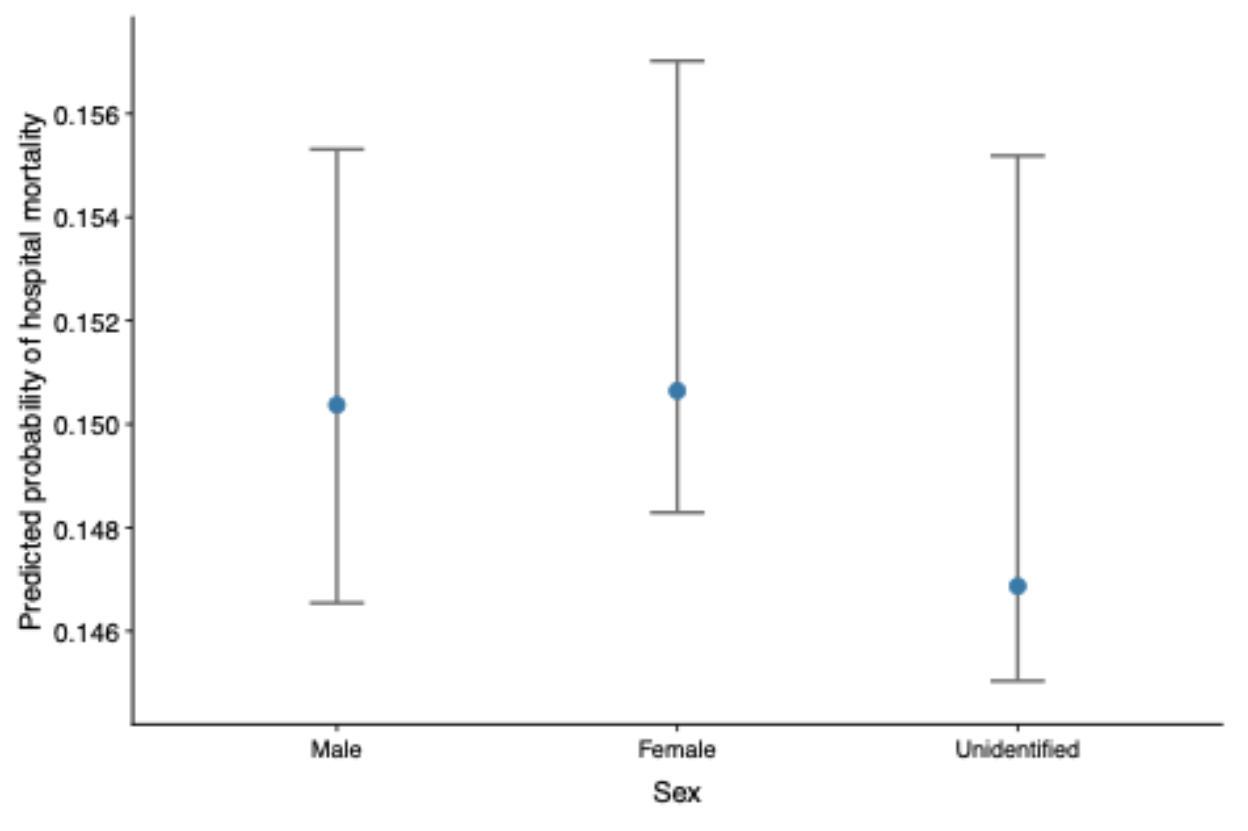

#### Figure S74. Partial Dependence Plot for Hospital Type in First Day Analysis (N=28795)

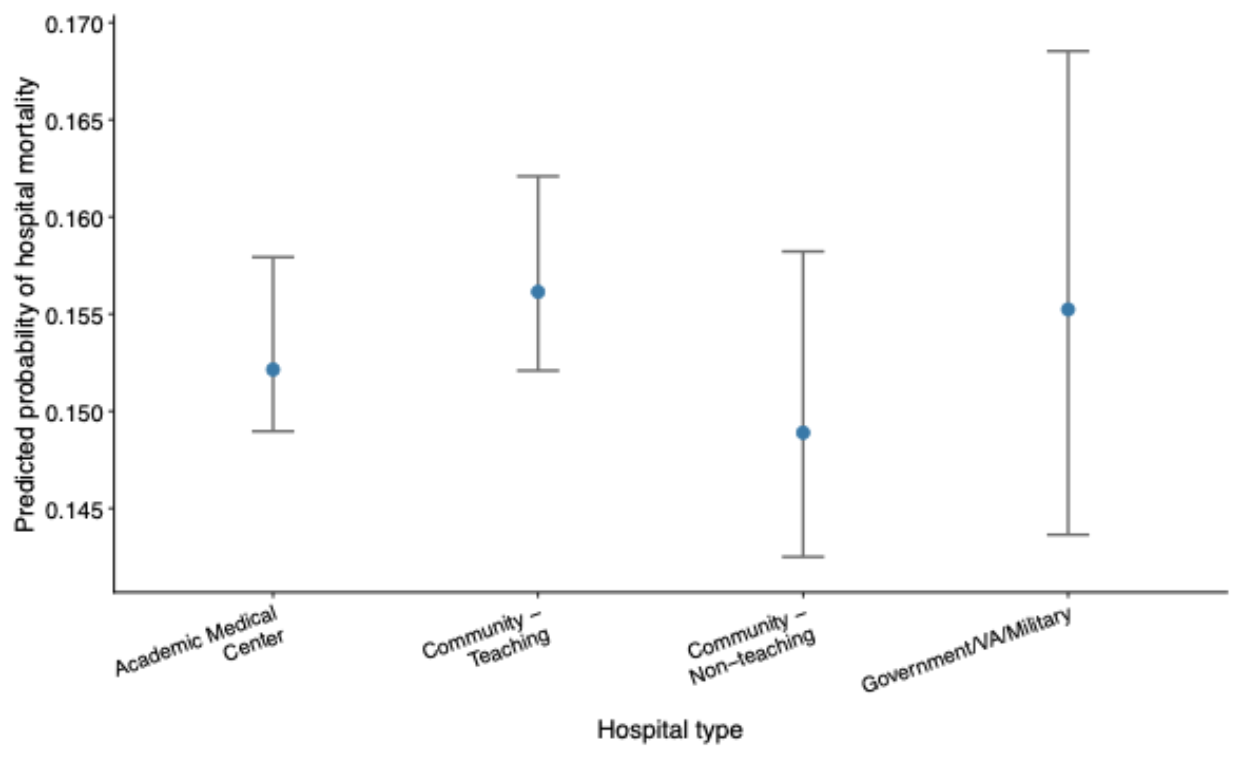

#### Figure S75. Partial Dependence Plot for Medical Team Coverage in First Day Analysis (N=28795)

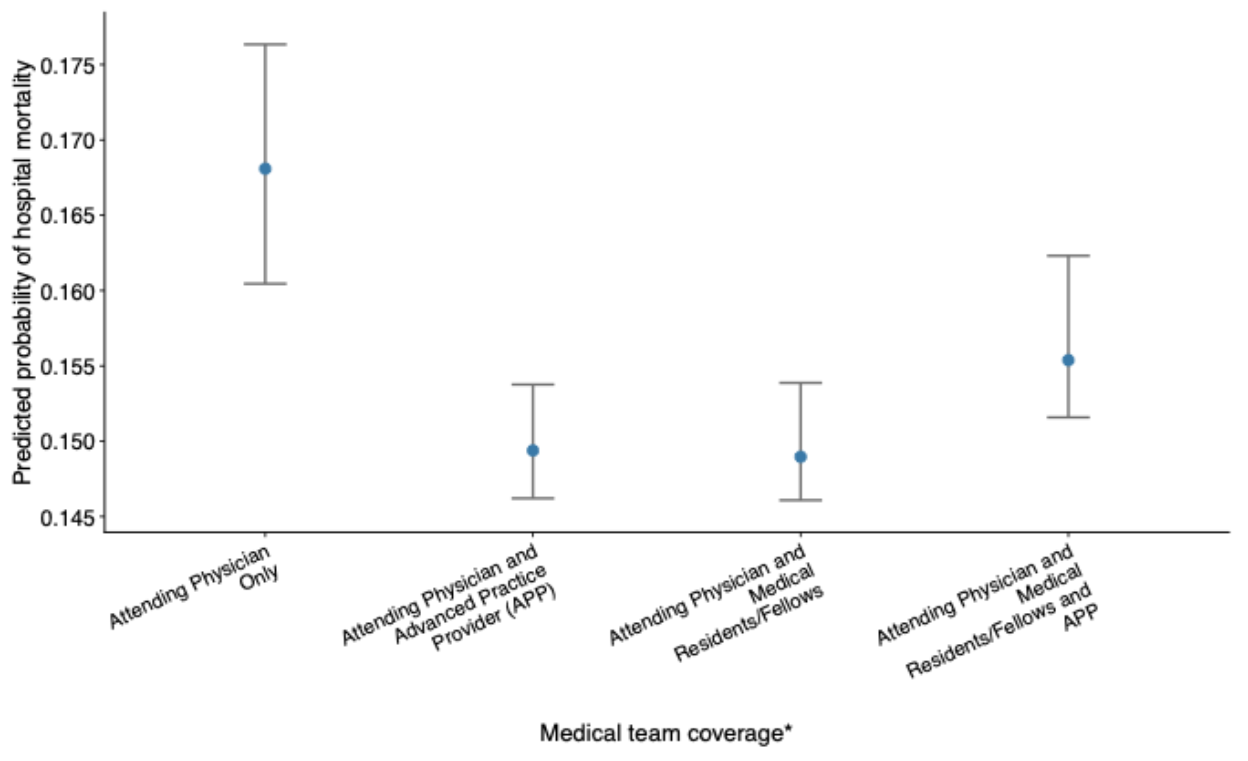

#### Figure S76. Partial Dependence Plot for Pharmacy Trainee Present in First Day Analysis (N=28795)

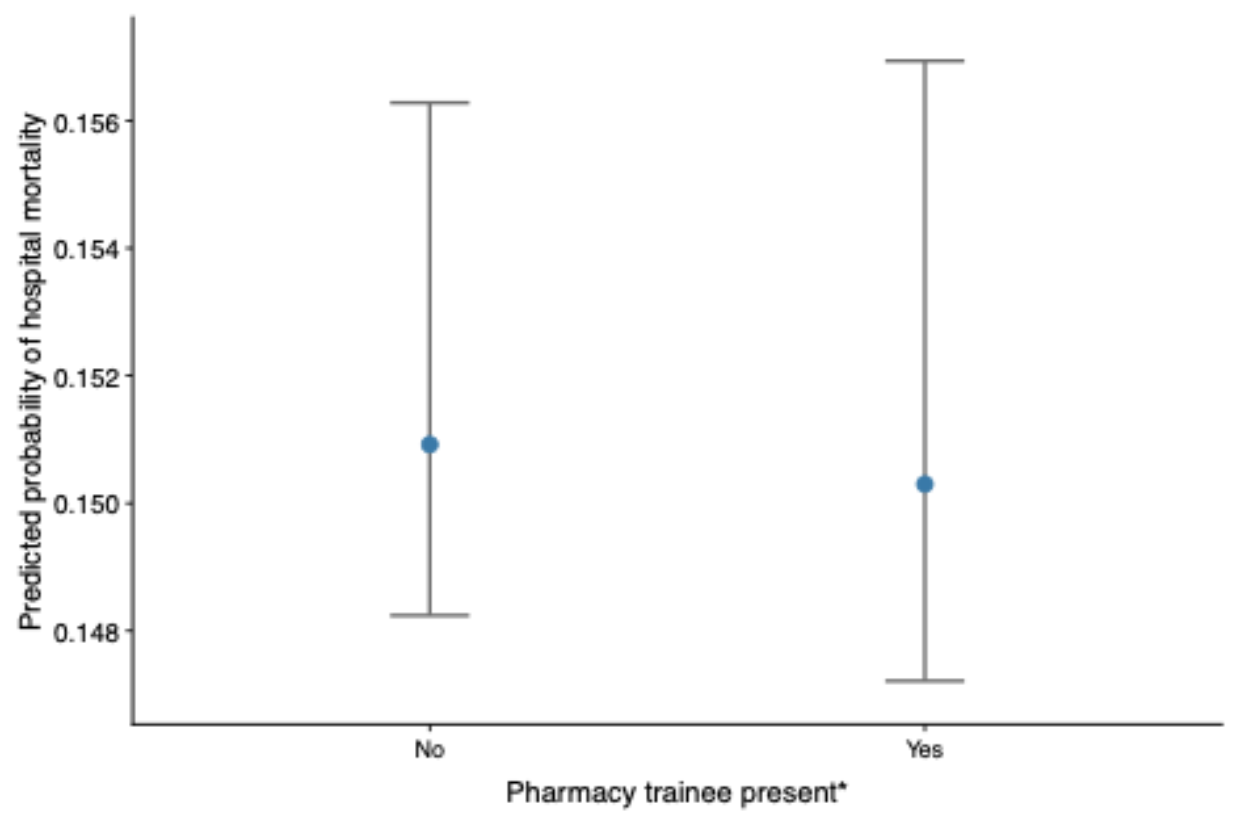

#### Figure S77. Partial Dependence Plot for Hospital CMS Star Rating in First Day Analysis (N=28795)

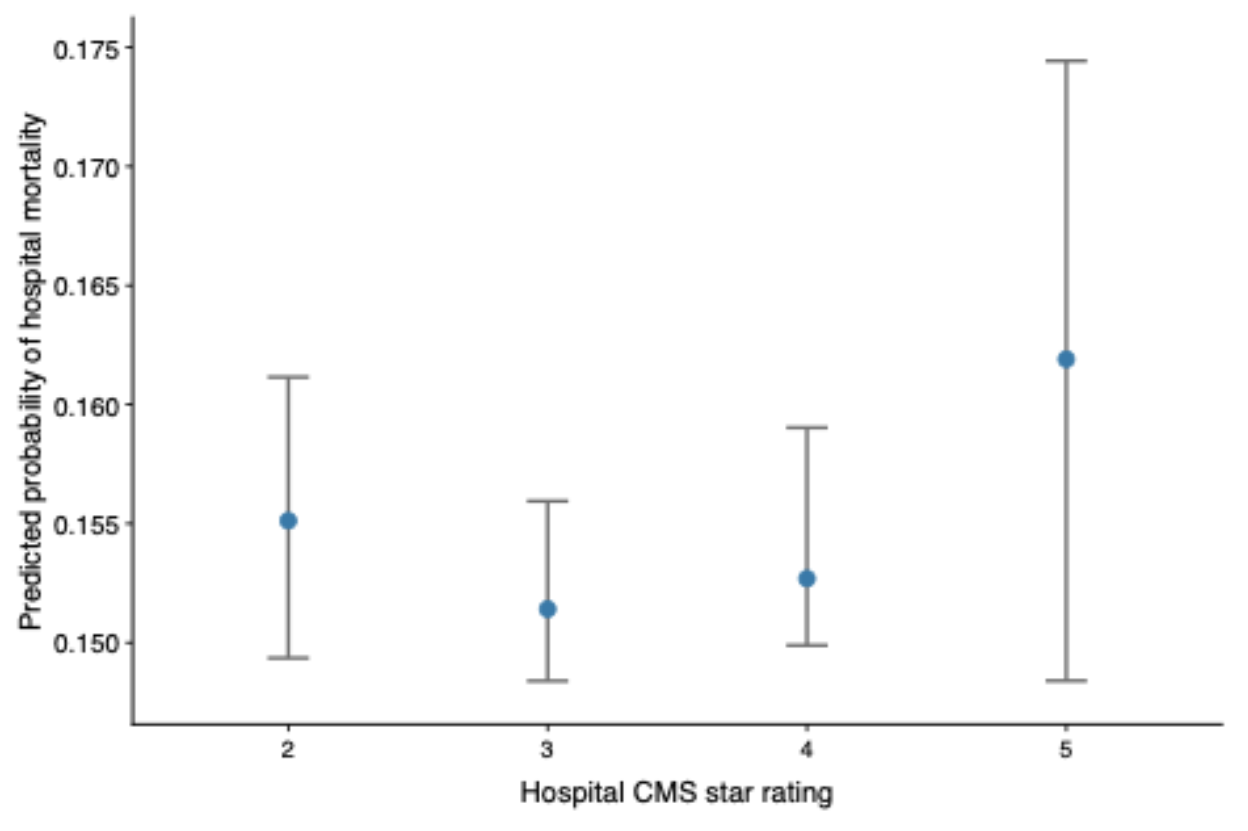
